# Public Health Intelligence for Action: Lessons from the 2026 World Cup and a roadmap for the 2028 Games

**DOI:** 10.64898/2026.12.06.26369805

**Authors:** Andrew J. Holbrook, Cyrus Sinai, Ryan J. Harrigan, Megan Halbrook, Jack Alperstein, Roch A. Nianogo, Sudipto Banerjee, Kari C. Nadeau, Rebecca Katz, Anne W. Rimoin

## Abstract

Mass gatherings challenge routine surveillance and require enhanced, faster systems: the population moves, the threats interact, and many decision-makers are involved. Host systems from the London Olympics in 2012 to the 2026 World Cup detect what has already presented and often have access to forecasts, but integrating them and reconciling disparate signals is an evolving science. We ask how best to integrate surveillance, modeling, and forecasting for earlier warning, more actionable intelligence, and better support for response. PHIA, Public Health Intelligence for Action, is a five-layer architecture designed to map local and global threats to a local risk index and two thresholds: elevated risk and an opportunity to intervene. Using data from the Health Security Operations Center’s World Cup activation and public sources, we evaluate forecasts retrospectively for summer 2026: measles importation, heat and PM_2.5_ at outdoor events two days ahead, and norovirus in wastewater two weeks ahead. The results are a baseline to improve iteratively with decision-makers and partner organizations: measles and norovirus forecasts improved on persistence, but none was shown to warn of an episode earlier than existing operational intelligence, and for heat and smoke the agencies’ advisories warned earlier. These results support integrating predictive models with independent surveillance signals, existing operational intelligence, and clearly defined decision thresholds, as PHIA is designed to do; whether such integration improves decisions can be tested prospectively, beginning with weekly measles briefs for Los Angeles County and at the region’s other mass gatherings leading up to the 2028 Olympic and Paralympic Games.

**Significance Statement:** Los Angeles will host the 2028 Olympic and Paralympic Games in a region of extreme heat, wildfire smoke, endemic disease risks, and strained healthcare systems. Recent Olympic hosts built surveillance that detects what has happened; how best to integrate forecasting and global disease intelligence for decision-makers is an evolving science. We present an architecture designed to map a local-global disease landscape to a local action threshold for a prespecified decision-maker, and we retrospectively evaluate its forecasts, dynamically updated over the 2026 World Cup summer. Forecasts alone added little warning to agencies’ advisories and surveillance. This baseline must be improved, and integration tested, by 2028, beginning with applications that can serve the region’s children, outdoor workers, and unsheltered residents now.

---

**E**very Olympic Games and major international sporting event builds a public health apparatus, as hosts expand their surveillance temporarily and then either fold the enhancements into routine practice or let them lapse if designed only for the mass gathering. The London Olympics in 2012 led England to institute a syndromic surveillance service that still operates (1, 2), but event-targeted surveillance is expensive and rarely outlasts the event unless designed into routine practice from the start (3, 4). The Paris Olympics in 2024 built on national systems, added targeted wastewater surveillance, and published its pathogen prioritization in advance (5, 6). The Health Security Operations Center (HSOC), activated for the 2026 FIFA World Cup, monitored host cities in three countries (7) and continues in steady state. Risk assessments, guidance, and after-action reports name the functions such an apparatus must perform during a mass gathering and the risks it covers (4, 8), from imported infections and heat, which killed 1,301 pilgrims at the 2024 Hajj (9), to smoke, athlete illness, crowd incidents, deliberate threats, and the strain on a dispersed healthcare system, as at the 2026 Milano-Cortina Winter Olympics (10). None of the threats facing the 2028 Los Angeles Olympic and Paralympic Games (LA28) is new to a host city, but the combination is. Extreme heat and wildfire smoke meet infectious disease threats in the same constrained emergency healthcare system (11–13). Venues in Los Angeles County are spread across a region of nearly ten million, so county aggregates are often the wrong unit of analysis. Health inequities are large and spatially structured (14), so regional averages hide the outdoor workers, neighborhoods around the venues, unsheltered residents, and visitors who are most exposed, and the children, older adults, pregnant people, and people with heart or lung disease who are most susceptible. Venues also lie outside the county, in neighboring parts of California and in other states, which raises jurisdictional challenges and adds stakeholders to emergency operations.

Because the methods for addressing each threat are mature, the question this paper asks is not whether surveillance, modeling, and forecasting can be assembled into one system, but whether we can assess what their assembly adds to public health practice. We frame that question as three testable claims. The first, *earlier warning*, is that a forecast checked against an independent local signal gives the agency responsible for the response more lead time than the first clinical report, at an acceptable cost in false alarms. The second, *more actionable intelligence*, is that the forecast reaches a specific decision-maker in a form tied to a decision that person is responsible for, early enough to act on. The third, *better support for preparedness and response*, is that the decision-maker then acts differently and the outcome is better. Two caveats apply. First, large outbreaks at international summer sporting events have been rare since 1992 (15), and the 2026 World Cup was no exception, so such a system will mostly deal with small events and with the heat, and sometimes the smoke, of summer Games. It must also watch threats that build slowly. Locally acquired dengue in Florida rose from the year’s first cases in July to 669 by 21 November 2026 (16), the state’s largest such outbreak since the 1930s (17). Los Angeles County had 14 locally acquired dengue cases in 2024 (18) and, by 19 November 2026, 335 West Nile virus infections, its highest count on record, with 25 deaths (19). No acute event marked these rises, and anticipating them takes a system that keeps looking ahead. Second, decision-makers make limited use of forecasts in planning and resource allocation (20, 21), since many forecasts arrive without a focus on decision making or guidance on what could be done differently. We present PHIA (Public Health Intelligence for Action), an architecture for integration and translation, and compare it with the systems that hosts of recent mass gatherings have run. We then examine the first two claims retrospectively for the 2026 World Cup summer in Los Angeles and describe how the third can be tested before 2028, beginning with applications that serve the host population now. We treat the retrospective results as a baseline, to be improved iteratively through active collaboration with decision-makers, other stakeholders, and organizations experienced in risk assessment for mass gatherings, such as WHO (22) and the European Centre for Disease Prevention and Control (23).

## What existing systems do, and what remains open

The public health emergency operations systems of recent mass gatherings share a common pattern (*Appendix*, Table A2). London 2012 ran syndromic systems with statistical exceedance alerts (1); Tokyo 2020 combined five surveillance streams into daily reports (24); the 2019 Hajj’s Health Early Warning System raised 121 alarms from hourly hospital records, two of them confirmed events (25); Paris 2024 and the 2022 World Cup in Qatar added wastewater-based epidemiology (5, 26, 27); and the 2026 HSOC issued curated daily situation reports across three countries (7). These systems draw on a broader range of global intelligence tools, such as event-based surveillance (28) and air-network models of importation (29, 30), and on the forecasting hubs that score probabilistic forecasts on a fixed cadence (31). All strive for early detection: each reports what has already presented, most within a day, and then verifies its alerts. They often have access to forecasts (*Appendix*, Section A2), but most have not fully integrated them under rules agreed upon before the event, or recorded who acts at which threshold with what lead time. To better incorporate forecasts into decision making, we address four considerations. First, the population changes with each venue and event, so who is where must be estimated from ticket sales and aggregated mobile-device counts (32). Second, heat, smoke, and infection bring patients to the same emergency departments (13), urgent care centers, and venue medical services, and their effects are not additive (33, 34). Third, every decision has a fixed lead time, set by the decision and not by the model (35). Fourth, most alerts must be verified before anyone acts (25), so false alarms cost staff time, although some protective actions are taken on unverified alerts under “no regrets” policies. Moreover, public health is one of a team of decision-makers: public safety decides on crowd movement and closures, emergency management on mutual aid, hospitals and emergency medical services (EMS) on beds, and the organizer on schedules, with health officers advising each.

### The PHIA architecture

Fig. 1 presents the architecture as designed: five layers, from data through modeling, integration, and decision support to products; four feedback loops; and a governance spine that spans all five. Three properties distinguish it. First, the integration layer is explicit and has methods of its own (36), whereas operations centers have relied on analysts’ judgment to combine their data streams (*Appendix*, Table A2). The streams report with different delays and cover different areas (*Appendix*, Section A1): a wastewater detection can precede case confirmation by days or weeks, and sewersheds (the areas served by wastewater treatment plants), ZIP codes, and venue perimeters do not share boundaries. The integration layer therefore aligns the streams in time and space before comparing them, and it estimates the latest values of a late-reporting stream by nowcast or forecast, so that the comparison does not wait for the slowest stream. Second, decision support is organized around questions rather than metrics: a model output is admitted only if a specific decision-maker can identify a decision that it would inform. This admission rule tests relevance and commits no one to an action. Third, the feedback loops run on a schedule: every forecast is scored against the observed outcome with proper scoring rules, and the scores are published (37).

**Fig. 1.**
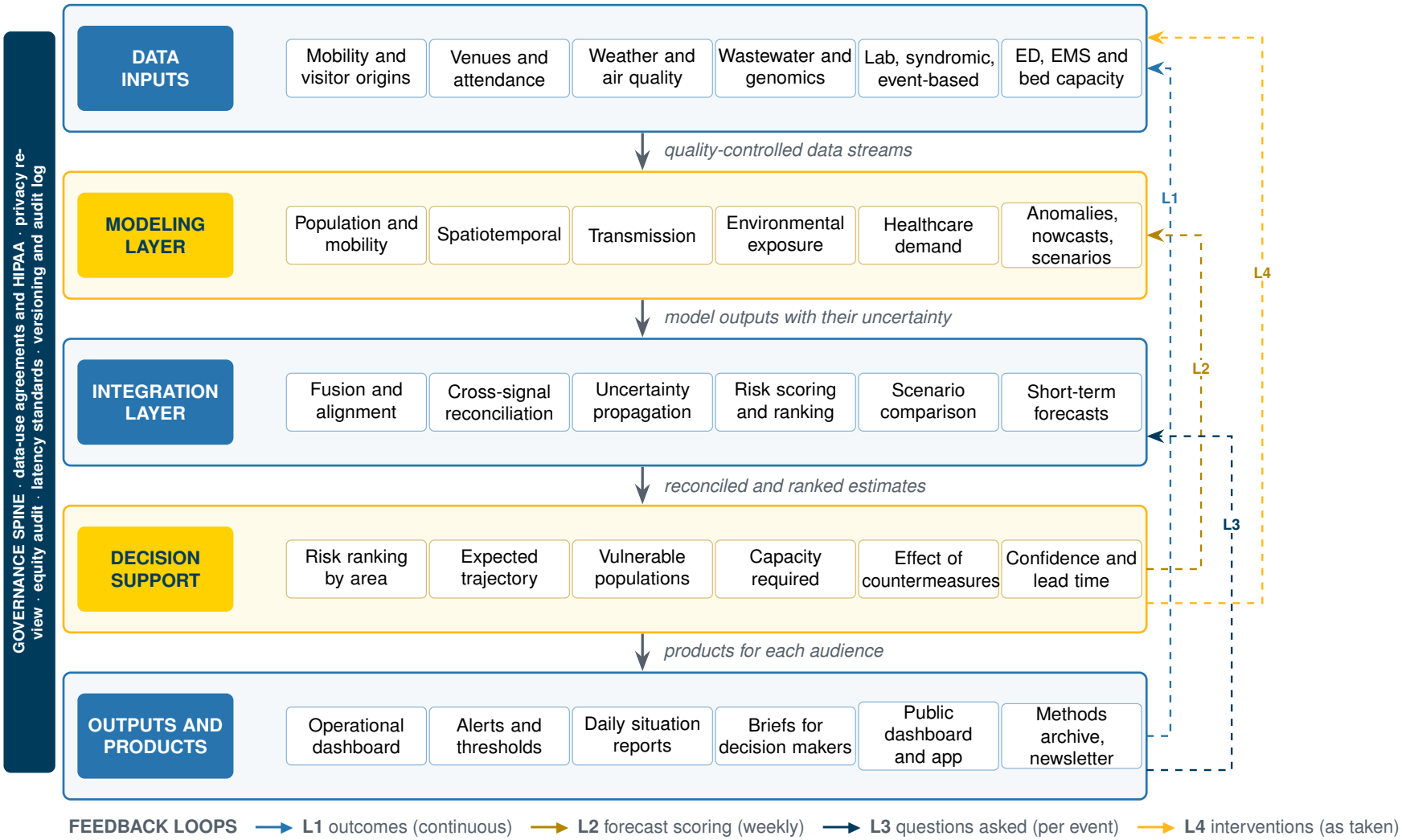
The PHIA architecture as designed: what should enter each layer. Five layers are traversed downward. Four feedback loops close the system, returning the realized outcomes (L1), the scores of issued forecasts (L2), the questions actually asked (L3) and the interventions taken, which alter the system being measured (L4). The governance spine spans all five layers because data-use agreements, privacy review, equity audit, latency standards, and version control constrain every layer (*Appendix*, Section A1). ED, emergency department; EMS, emergency medical services. Drawn with Claude at the authors’ direction (*Materials and Methods*).

### From global signal to local action

For an international mass gathering, the health risks are both global and local. Visitors may bring infections from the places where their journeys begin, and in the host region they may be exposed to the infections that circulate there, to heat and poor air quality, and to foodborne illness. The central task of the architecture is to bring both into one local assessment (Fig. 2). Five quantities shape what a visiting population brings with it and what it meets on arrival: what is circulating at origin; who is coming and by which route; who is susceptible in the host population; where visitors and residents meet; and what is circulating in the host setting, endemic disease included. Fig. 2*A* lists the data that inform each quantity, and hosts weigh them in the risk assessment that precedes every mass gathering (4). Law and policy shape several of them and belong in the assessment: whether vaccination is required for entry, as Saudi Arabia requires meningococcal vaccination of Hajj pilgrims (8), or for school attendance, how readily exemptions are granted, and whether the requirements are enforced (*Appendix*, Section A4).

**Fig. 2.**
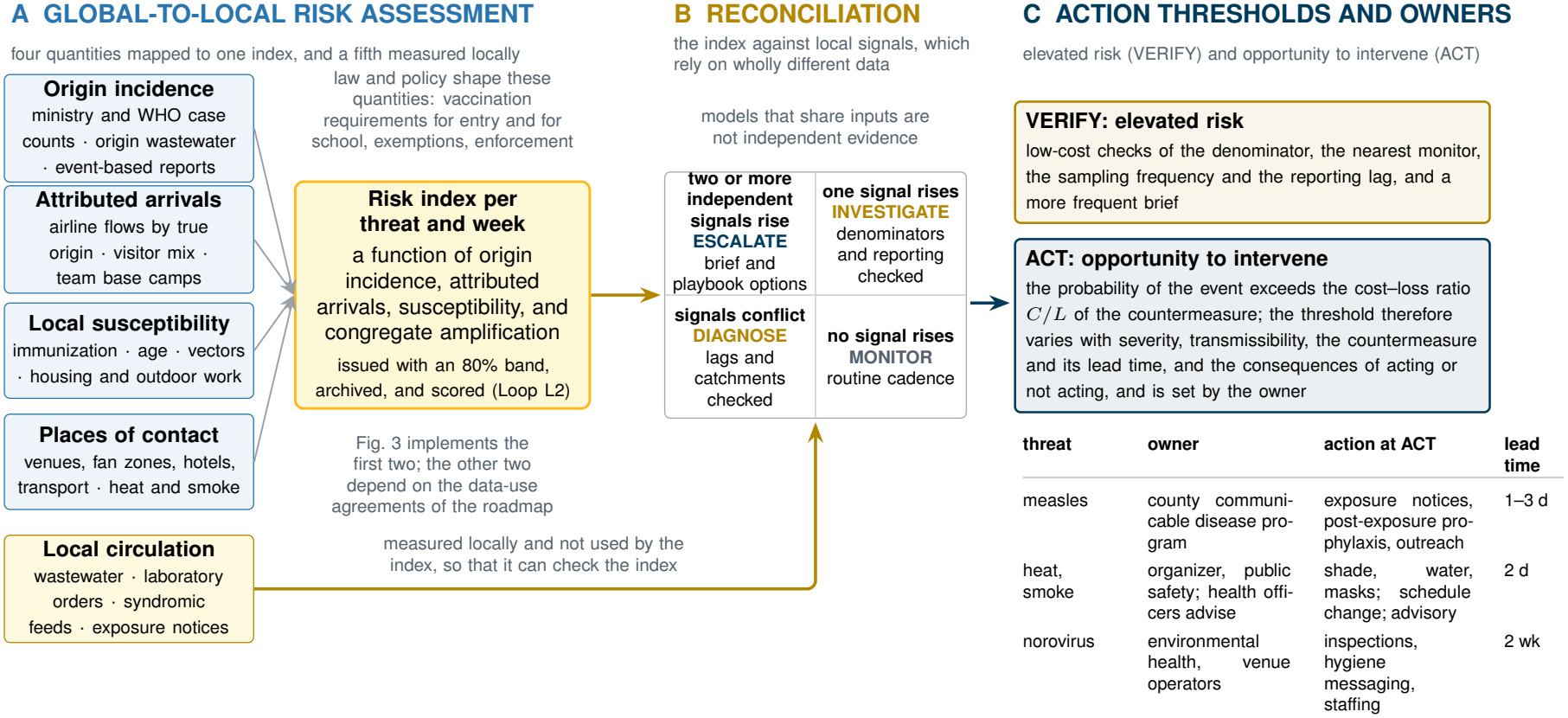
From global signal to local action. (*A*) Four of the five quantities of the risk assessment, which law and policy shape, are mapped to a risk index per threat and week; Fig. 3 implements the first two for measles. (*B*) The fifth, local circulation, is measured directly, is not used by the index, and is compared with it under a decision rule agreed before the event. (*C*) Two thresholds separate elevated risk (VERIFY, cheap and fast) from an opportunity to intervene (ACT, set where the chance of the event exceeds the countermeasure’s cost–loss ratio); the table gives proposed owners, actions, and lead times. Drawn with Claude at the authors’ direction (*Materials and Methods*).

PHIA is designed to map the first four to one index per threat: origin incidence, attributed arrivals, susceptibility, and contact between visitors and residents. The fifth is measured directly, by wastewater, laboratory orders, syndromic surveillance, and exposure notices, and the index does not use it. For threats that arise locally, such as heat, smoke, and norovirus, a forecast of the local measurement takes the place of the index. The index would be issued weekly with an uncertainty interval and scored against what is later observed, so that the assessment is kept current through the event. The analyses below implement only the first two quantities, for measles, and compare the result with wastewater detections and exposure notices in Los Angeles County. The other two, the clinical data streams and the agreements they require, and thresholds set by the responsible agencies are proposed architecture (*Appendix*, Table A5). The index is not meant to be acted on alone: it is to be compared with these local signals, which rely on wholly different data, using a decision rule agreed in advance (the reconciliation rule; Fig. 2*B*). One rising signal calls for verifying its denominator and the completeness of reporting. Two independent rising signals call for a brief to the decision-maker and the options in a playbook that supports the decision-makers’ judgment (38). Conflicting signals call for a check of reporting lags and catchment areas.

Identifying elevated risk is not the same as finding an opportunity to intervene, and the architecture keeps the two apart with two thresholds (Fig. 2*C*). VERIFY is the lower threshold. A rising index or a single positive sample prompts a re-check of the denominator, the nearest monitor, and the reporting lag, and a more frequent brief. These checks cost only staff attention, so the threshold is set low. ACT is the higher threshold, at which a costly countermeasure is considered, and decision theory indicates where to set it: a countermeasure that costs *C* and averts a loss *L* is worth taking when the probability of the event without it exceeds the cost–loss ratio *C/L* (39, 40). Both *C* and *L* vary by threat, severity, and countermeasure, so no single probability serves every decision. Measles is severe and highly transmissible, and post-exposure prophylaxis, which may prevent the disease or make it milder, can be given only in a short window: the vaccine within 72 hours of exposure, or immune globulin within six days. Immune globulin is recommended for infants, pregnant people without immunity, and severely immunocompromised people, who are at high risk of severe measles and for most of whom the vaccine is not recommended or may not protect (41). The loss from a missed exposure is large relative to the cost of the county’s countermeasures, so *C/L* is small and the ACT threshold is low. Smoke at an outdoor event has two inexpensive countermeasures, masks and an advisory for sensitive groups, and an expensive one, a schedule change, so the organizer’s threshold is low for the first two and high for the third. The probability in this comparison is that of the event the decision-maker would act on, and a risk index is not that probability: expected infectious arrivals measure importation pressure, not the chance of an exposure or an outbreak that requires intervention. The index must first be calibrated against the county’s exposure notices and outbreak reports, which remains to be done with the public health data partners (*Appendix*, Section A4). Until then, and until the responsible agencies have estimated *C* and *L* themselves, the bands in every figure below are illustrative.

### Lessons from the 2026 World Cup

The HSOC operated from the week before the tournament (11 June to 19 July 2026) to the week after. It issued daily situation reports that integrated public data (7), and it compiled measles wastewater results from 699 sampling sites in 50 states (42). With that compilation and public data, we conducted three retrospective case studies, one for each class of threat. Each goes from its data to a forecast, to a comparison with the independent signals available, and to an illustrative band (ROUTINE, VERIFY, or ACT) with a proposed owner (the person or agency responsible for the decision) and a lead time. All forecasts use the same scheme of twenty-four models (*Materials and Methods*). Each forecast uses only observations up to its issue date and is scored against what was later observed (Loop L2, Fig. 1).

We ask four questions of each case study, which follow from the three claims. How far ahead of the first clinical signal did the forecast reach VERIFY and ACT? How often was it at or above a threshold when no event followed (a false alarm)? Was it issued within the owner’s lead time? And over what range of the owner’s cost–loss ratio would acting on it have cost less than never acting or always acting? This range measures the relative value of the forecast (40) (*Appendix*, Table A4). A retrospective analysis answers these questions against illustrative thresholds; it cannot show that a decision was changed, which the final section addresses.

### Measles: importation pressure at seven airports

Measles was a threat in summer 2026 through importation and domestic transmission. Guatemala and Mexico were near the peaks of large epidemics in May, and the United States recorded its largest case count in decades (43). Between 11 June and 16 July, the situation reports recorded three public notices of measles exposure at Los Angeles International Airport (LAX), two at Hollywood Burbank Airport, and two detections of measles RNA in the county’s wastewater. The decision here (first row of the table in Fig. 2*C*) is what the county’s acute communicable disease program should do in the week ahead, which depends on where risk is rising.

To inform this decision, we built an index of importation pressure from the first two quantities of Fig. 2*A*: the expected number of infectious passengers arriving at the seven Southern California airports in the next 30 days (*Materials and Methods*). The index counts passengers by where their journeys begin, residents and visitors alike. It measures the pressure of importation and does not count introductions. We estimated passengers from each true origin from airline segment counts (44), assigning connecting passengers to their most probable routes (29), and we forecast measles incidence at each origin by applying the forecasting scheme to each country’s WHO case series (45). The wastewater data are used twice: samples from outside Los Angeles County distribute the US forecast among the states (*Appendix*, Figs. A4 and A5), and detections in the county’s sewersheds supply the independent local signal. Over the tournament, US origins accounted for 21% of the index (Fig. 3), and its largest origins were Guatemala City, Guadalajara, and Salt Lake City. We mapped the index onto ROUTINE, VERIFY, and ACT bands, with the county program as proposed owner and a lead time of one to three days.

**Fig. 3.**
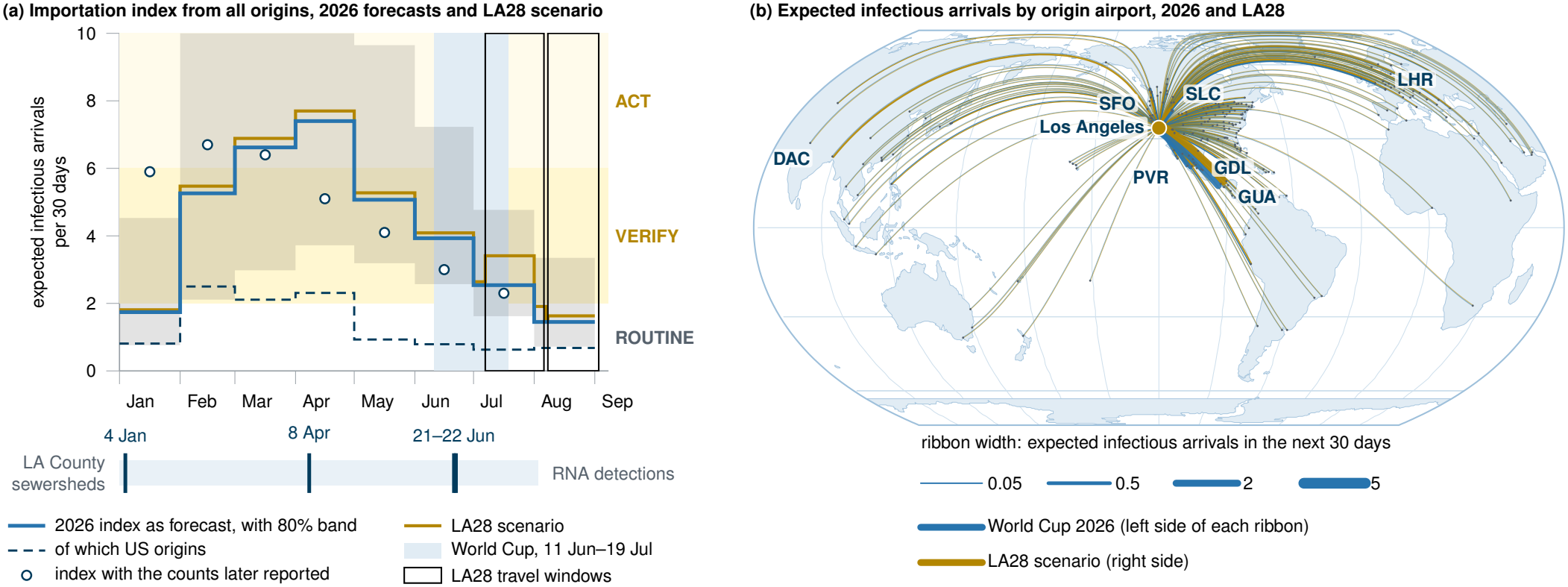
Measles importation pressure on the seven Southern California airports: the expected number of arriving passengers, from all origins, who are infectious in the next 30 days. (*a*) In blue, the one-month-ahead forecast of 2026 (the median of the twenty-four models), issued at the end of each month, with its 80% conformal band (cut off at the top of the axis); dashed, its part from 116 US origin airports; circles, the index recomputed from the counts later reported; in gold, the LA28 scenario: the same month’s flows grown to 2028, with the visitor uplift inside the Olympic and Paralympic travel windows (outlined), and measles incidence held at its 2026 values; the underlays are the illustrative ROUTINE, VERIFY, and ACT bands, and the strip marks the days on which measles RNA was detected in the Los Angeles County sewersheds (4 of 291 samples; *Appendix*, Fig. A2). (*b*) Great-circle ribbons from the origin airports to Los Angeles, the blue side as wide as the 2026 expectation and the gold side as wide as the LA28 expectation.

The forecast index rose from 1.7 expected infectious arrivals per 30 days in January to 7.4 in April and fell to 3.9, 2.5, and 1.5 in June, July, and August. The part from US origins peaked in February at 2.50 (48% of the whole), after 847 US cases in January. The local signal followed a different course: measles RNA was detected in the county’s sewersheds on 4 January and 8 April, was not detected through May and most of June, and was detected again on 21 and 22 June, in the week of the exposure notices. Had the reconciliation rule been in use, it would have called for verification after the January detection and from February, when the index entered the VERIFY band. It would have called for escalation in April, when a detection coincided with an index in the ACT band (we hold no clinical records for that month), and in June, when the detections and the exposure notices arrived together. The rule was not in use, and this exercise cannot show that acting on such agreement would have brought earlier detection or a different response. Under the LA28 scenario, which holds measles incidence at its 2026 values and raises passenger volumes to projected 2028 levels with two million Games visitors (46) (*Appendix*, Section A6), the index is 29% and 26% higher in July and August in the Olympic travel window and about 8% higher in the Paralympic window.

Three lessons follow. First, the forecasts were more accurate than persistence, the reference forecast that repeats the latest observed value. Over 6,647 forecasts, the mean absolute log error of the median of the twenty-four models was 0.47, 0.59, and 0.69 at one, two, and three months, against 1.95, 2.40, and 2.70 for persistence, and its 80% intervals contained 81%, 80%, and 80% of the outcomes. Second, models that extrapolate recent trends are late at turning points. The January forecast was too low (1.7 against 5.9 once the counts were reported), and the forecast index peaked in April whereas the index recomputed from reported counts had peaked in February. This is the reason to compare a forecast with signals that rely on different data. Third, importation risk in 2028 will depend on the number of travelers, which will rise during the Games and can be projected, and on measles incidence at their origins in July and August 2028, which cannot be known now and must be monitored. A regional wastewater baseline established before the Games would serve that monitoring.

As for lead time (the first question), the index was at or above its illustrative VERIFY threshold of 2 from February through July and at or above ACT (6) in March and April, so it signaled elevated risk months before the June exposure notices. But the alert stayed on for six months, and an alert that is always on does not tell a health department when to act. At the VERIFY level a false alarm is the cheaper error: it costs only staff time, whereas a missed importation costs far more. The reconciliation rule keeps a standing alert from prompting costly action without local evidence. The local evidence gave little lead time: the June wastewater detections fell in the same week as the exposure notices, so they preceded the first clinical signal by days at most. The index and the wastewater signal agreed with the clinical signal and indicated which origins to watch, but they did not provide earlier warning. This is the performance of a baseline: the index uses only two of its four quantities. Improving it is iterative work with the county’s acute communicable disease program, beginning with calibration against the county’s exposure notices and outbreak reports. The case study has limitations: the thresholds are illustrative (the county health department would set its own); seven monthly forecasts with known outcomes are too few to estimate relative value; June passenger counts stand in for July and August; and the forecasts are scored against a single release of WHO’s provisional counts, which are later revised (*Appendix*, Section A6).

### Heat and smoke at outdoor events

Heat and smoke are environmental hazards of summer Games, and either alone can place an outdoor event in jeopardy. The decision here (second row of the table in Fig. 2*C*) is which outdoor events should be told, two days in advance, to prepare. We measured heat as the daily maximum of the National Weather Service (NWS) heat index (47) at 14 airport weather stations (48), with each of the region’s 55 LA28 venues and World Cup fan zones assigned to its nearest station. We measured smoke as the daily air quality index (AQI) for fine particles (PM_2.5_) in the cell of the Environmental Protection Agency’s (EPA) AirNow grid that contains each site (49). The analysis covers the World Cup, Olympic, and Paralympic dates on the 2026 calendar, 11 June–30 July and 15–27 August. We forecast each series two days ahead with the same scheme, using the combination of models that had scored best before the analysis period. We set the bands at the agencies’ own categories: an NWS heat index of 90°F (“extreme caution”) for VERIFY and 103°F (“danger”) for ACT, and an EPA AQI of 101 (“unhealthy for sensitive groups”) for VERIFY and 151 (“unhealthy”) for ACT. A site’s joint band is the higher of the two. This rule reflects countermeasures that have separate owners; it does not estimate the combined burden of heat and smoke, which is more than additive (33, 34) and would be modeled once emergency-department data are available. The proposed owners are the organizer and public safety agencies, advised by the health officers of the jurisdictions that host the venues. For the Games, the organizer is the LA28 organizing committee, and each sport’s international federation sets its own heat policy for competition, as the International Olympic Committee’s consensus statement recommends (50). Decisions on staffing, messaging, and schedule need about two days, which matches the first tier of the escalation template in WHO’s guidance on heat at mass gatherings: a forecast of possible exceedance 24 to 72 hours ahead (38).

Heat was by far the more frequent of the two. The heat index reached 90°F at one or more stations on 41 of the 63 days, including every Olympic and Paralympic date, and on 252 of 882 station-days (one station on one day). It reached 103°F on 11 station-days. The air was below the sensitive-groups level in 99.5% of the daily readings at the sites’ grid cells; the exceptions were three days of smoke from the Boyle Heights warehouse fire of 17–24 June (51) and the Independence Day fireworks (52). No site had heat and smoke at or above VERIFY on the same day (Fig. 4).

**Fig. 4.**
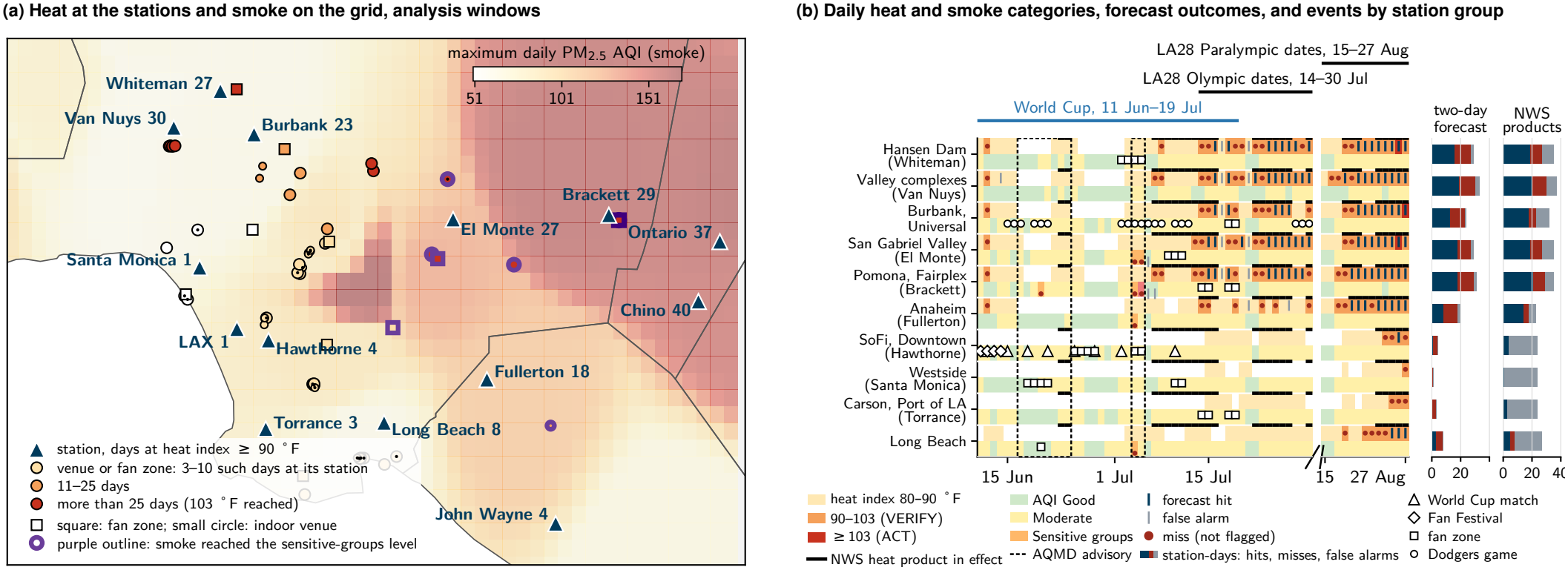
Two-day-ahead heat and smoke forecasting at the region’s event locations over the World Cup, Olympic, and Paralympic dates of 2026. (*a*) The 14 stations (triangles, labeled with the number of days on which the daily maximum heat index reached 90°F), and the 55 LA28 venues (circles, with a center dot at the Paralympic venues) and World Cup fan zones (squares), filled by the count of such days at the site’s station and outlined in purple where the site’s cell reached the sensitive-groups level, over the maximum of AirNow’s daily PM_2.5_ AQI grid. (*b*) The sites in ten station groups, by day: the station’s heat-index category above and the AQI category of the group’s worst cell below, each marked with the two-day forecast’s outcome (hit, false alarm, or miss); bars mark days under a Weather Service heat product for the station’s zone (53), dashed boxes the air district’s two particle advisories, and symbols the events of the windows; the strip at the right counts station-days by outcome for the two-day heat forecast and for the Weather Service’s products (*Appendix*, Section A7).

For neither heat nor smoke did the statistical forecast warn earlier than the agencies’ own products, and the reasons differ. For smoke, the South Coast Air Quality Management District issued an advisory before the first exceedance of each episode: three days ahead for the fire, once it was reported, and two days ahead for the fireworks, which were on the calendar. A forecast that extrapolates recent AQI values cannot anticipate a fire that starts inside its two-day horizon or a scheduled emission. Our forecast improved on persistence by 7% but flagged none of the 10 exceedances in advance.

Heat persists from day to day, and a statistical forecast follows it without anticipating its onset. The mean absolute error of the two-day forecast, 3.4°F, was no better than that of persistence (3.3°F). Of the 252 station-days at or above VERIFY, the forecast flagged 150, with 20 false alarms (Fig. 4*b*, right). Counting a run of consecutive days at or above VERIFY at one station as an episode, it flagged only 11 of the 59 episodes on their first day, each of them a hot spell resuming after a one-day break. The NWS heat advisories, watches, and warnings for the station’s forecast zone, treated as VERIFY or ACT flags (*Materials and Methods*), were in effect on 171 of the station-days at or above VERIFY and on 162 station-days below it, and on the first day of 27 episodes, having been issued a median of two days earlier. They thus caught more hot days and more onsets but raised many more false alarms. Which record is preferable depends on the owner’s cost–loss ratio: the statistical forecast is worth acting on for ratios between 0.14 and 0.88 (*Appendix*, Table A4).

The broader lesson is the rationale for PHIA. Statistical forecasting alone warned no earlier than the operational systems already in place. We take that record as a baseline. Improving on it means working with the agencies whose products did better and bringing together the best available intelligence: the NWS gridded forecasts and seven-day HeatRisk outlook for heat; the air district’s advisories, fire reports, the satellite smoke product, and the calendar of scheduled events for smoke; and local operational knowledge. What an event-specific system adds is to apply it to each venue at the hour of the event. The daily maximum heat index overstates the exposure of an evening event: of the seven event-days (one event on one day) at or above 90°F, five were below that level between 17:00 and 22:00. On the 2026 calendar, the nearest station was at or above 90°F on 35% of the outdoor venue-days of the Olympic dates and 39% of those of the Paralympic dates, and no venue-day reached the sensitive-groups level for smoke. Heat at these levels should be expected in 2028 and can be planned for. Smoke is infrequent but can be severe and has to be monitored continuously.

### Norovirus: community wastewater before an event

Norovirus is the principal gastrointestinal threat of a mass gathering. In congregate dining, as in the athletes’ village at UCLA, one introduction can become a cluster within days, and the earliest sign of rising transmission in the community may be in wastewater. The decision here (third row of the table in Fig. 2*C*) is whether to alert the people who run food-safety and outbreak-response programs before an event, which depends on whether community transmission is rising. To inform it, we used the weekly concentration of norovirus genogroup II (GII) RNA in wastewater solids at the six Southern California treatment plants that report to the state’s surveillance program (54) (3,429 samples, 2023–2026), and we forecast each plant’s concentration two weeks ahead with the same scheme. The thresholds are specific to each plant: VERIFY is the 75th and ACT the 90th percentile of the plant’s concentrations in the year before each forecast. The proposed owners are the county’s environmental health and acute communicable disease programs and venue operators.

Over 558 forecasts, the mean absolute log error two weeks ahead was 0.41 against 0.46 for persistence, a gain of 11%, and the 80% intervals contained 78% of the outcomes. Of the 117 plant-weeks (one plant in one week) at or above VERIFY, the forecast flagged 95 and missed 22, with 29 false alarms (Fig. 5). A two-week forecast horizon is not two weeks of warning. Counting a run of consecutive weeks at or above VERIFY at one plant as an episode, the forecast flagged the first week of 14 of 28 episodes, the same 14 that persistence flagged. At Hyperion, the county’s largest plant, it raised 7 false alarms in 93 weeks. With the exceedance itself as the event, the forecast is worth acting on for cost–loss ratios between 0.05 and 0.77, a range that a persistence forecast nearly matches (*Appendix*, Table A4). We have not yet linked these rises to clinical or outbreak data, so whether they precede reported outbreaks, and by how long, is untested. These forecasts are a baseline built from wastewater alone. Linking them to outbreaks, and setting thresholds from that link, is the next round of work with the county’s environmental health and acute communicable disease programs.

**Fig. 5.**
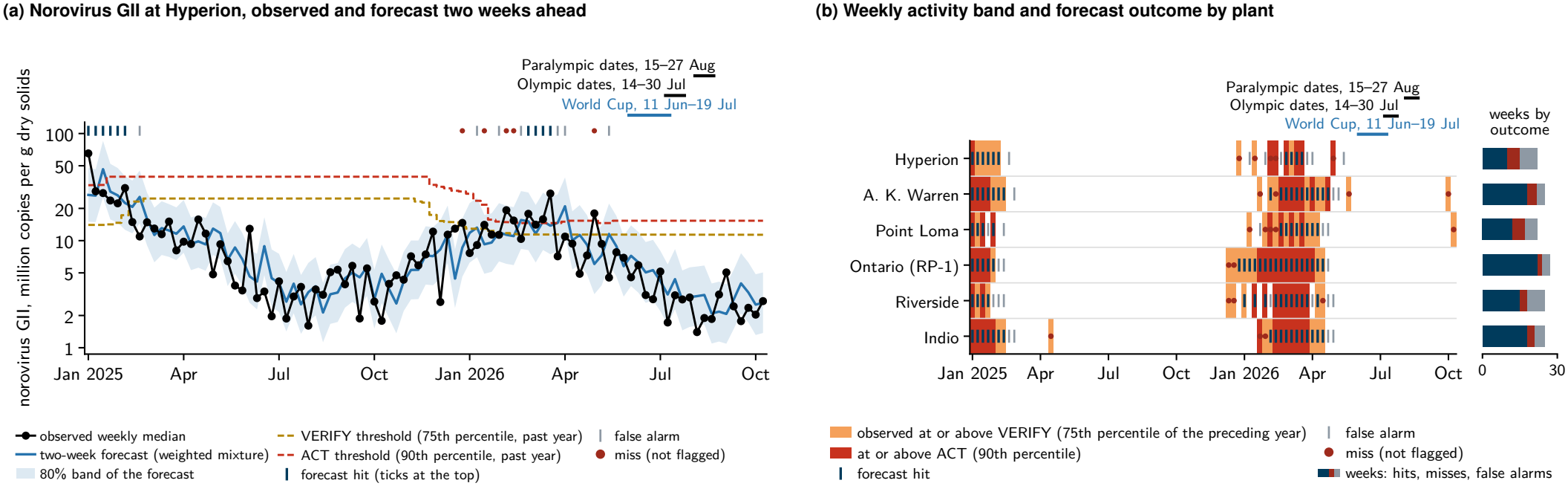
Two-week-ahead norovirus forecasting in the sewersheds of Southern California, 6 January 2025 to 12 October 2026. (*a*) The Hyperion sewershed, the county’s largest: the weekly median concentration, the forecast with its 80% band, the VERIFY and ACT thresholds at each issue date, the forecast’s outcome along the top edge, and the World Cup, Olympic, and Paralympic weeks of 2026. (*b*) The six plants by week: the band of the observed weekly median, the forecast’s outcome, and, at the right, each plant’s weeks by outcome (*Appendix*, Section A8).

Summer is the low season for norovirus. Of the 66 plant-weeks in the World Cup, Olympic, and Paralympic weeks of 2026, none reached a VERIFY threshold based on the preceding year and none was flagged (*Appendix*, Table A32). Community wastewater can show that transmission is rising in the population from which a venue’s staff and spectators come. It cannot detect or locate a cluster at a venue, which takes sampling at the venue or the county’s syndromic surveillance and outbreak reports, with which the wastewater signal would be compared under the reconciliation rule.

## From retrospective to operational

What the case studies can and cannot show defines four stages of evaluation (*Appendix*, Table A3). The first is retrospective, as here. It can show skill against persistence, calibration, and each forecast’s record of hits, misses, and false alarms against illustrative thresholds. By these measures the measles and norovirus forecasts did well and the heat and smoke forecasts did not, for reasons that were instructive. We also ran the scheme on severe synthetic episodes (*Appendix*, Section A9): it flagged each one only after the episode had begun and continued to flag it while it lasted, so any warning ahead of an onset has to come from additional data. This first stage sets the baseline. Each later stage is a round of improvement with the agencies that would use the forecasts: they can show where a forecast falls short and what data or method should replace it. The second stage is prospective operation in shadow mode, with forecasts issued in real time but not acted on. It adds what no retrospective analysis can: forecasts archived before the outcome is known, the realized lead time over the first clinical report, and timeliness against the owner’s deadline. Its first milestone is the Super Bowl of 14 February 2027, when the forecasts of the three case studies would first be issued together (*Appendix*, Section A5). The third stage is an operational pilot of one decision per threat, with thresholds for which the owner has estimated costs and losses and with decisions logged (Loop L4). It is the first stage that can address the third claim: what was done differently, and at what cost when the forecast was wrong. The last stage is operation through the Olympic and Paralympic Games, with a pre-registered evaluation published afterwards (35).

Two applications can start now. Both would serve Los Angeles County before 2028 and test the value of integration with the agencies that would use it. The first is a weekly measles brief for the county’s acute communicable disease program: the index of Fig. 3, compared each week with wastewater detections, laboratory orders, and exposure notices, and issued through 2026–27 with the program’s own thresholds. In use, an index entering the VERIFY band would reach the program’s epidemiologists as one rising signal, and the playbook’s response would be to verify it: check the passenger estimates and the origin’s reporting, confirm the wastewater sampling schedule, and issue the brief twice weekly. A wastewater detection or a rise in laboratory orders would then be a second, independent signal. It would move the band to ACT and open the playbook’s options, among them a clinician advisory, exposure-notice readiness with the airports, and vaccine and immune globulin positioned for their 72-hour and six-day windows. Each alert and action would be logged. Whether those steps began earlier than they otherwise would have, and what they averted, is the test of the third claim, a counterfactual that simulation of the period with and without them would estimate (*Appendix*, Section A5).

The second application is to monitor norovirus in community wastewater through the winter of 2026–27 and to compare it with the syndromic surveillance data and outbreak reports that the county has offered. This would be the first test of the reconciliation rule on three data streams that share no inputs, and of whether a rise in wastewater precedes reported outbreaks. The thresholds would be based on reported outbreaks, not on percentiles of each plant’s past concentrations, and the owner would be environmental health, whose countermeasure, the inspection schedule, has a known cost and lead time. A third application, in summer 2027, would link heat and smoke forecasts to emergency-department demand, with the county’s EMS Agency. Each application builds what the roadmap requires (*Appendix*, Section A3): data-use agreements, which must precede models; privacy rules set before any data are received, for aggregating records and withholding small counts (55); outputs stratified by small area, since the most exposed populations are the least represented in the data (56); and a platform the county’s agencies can run after any technical partnership ends, with a named host and funding beyond 2028.

This work has limitations. PHIA is untested as an integrated system. Two quantities of its risk assessment, susceptibility and contact between visitors and residents, await their data, and access to the rest of the data is assumed rather than secured. The architecture transfers to other hosts, but the reporting delays, the agencies, and the mix of threats are local. An airport heat index is not a venue’s wet-bulb globe temperature, to which, by our estimate, the sun adds a median of 4.7°C, and a daily PM_2.5_ mean hides hourly peaks, the toxics of urban fires, and the dose an athlete inhales (*Appendix*, Section A7). Decision-support systems can also do more harm than no system, by manufacturing false confidence or displacing local knowledge through automation bias (57); the admission rule, the reconciliation rule, the cost–loss threshold, and the published scoring are partial defenses. The World Cup summer gives a baseline: what general-purpose statistical forecasts add to the intelligence that agencies already hold, and what they do not. Where they fall short, the remedy is iterative work with those agencies and the use of more advanced methods from academic research, which might not otherwise reach routine use. Examples from our own work are models that predicted where West Nile virus, endemic in Southern California, would occur from climate (58) and from neighborhood economic conditions (59), and field surveillance of an invasive tick (60). PHIA is designed to give such methods a route into practice: each would be scored against the same baseline, and its output would go to a named decision-maker. A system that compares global and local disease intelligence with independent local signals through the Olympic and Paralympic weeks of 2028 is one that the county and other jurisdictions may wish to use during the next measles outbreak, heat dome, and smoke episode.

## Materials and Methods

### Data

Airline flows are the BTS T-100 segment passenger counts with a US endpoint, January–June 2026 (44). Measles targets are the WHO provisional monthly counts by country, as released in September 2026 (45). The HSOC wastewater compilation holds every US measles sample from CDC’s dataset and Verily’s plant pages, 1 January to 2 August 2026 (42), with samples that appear in both counted once. Heat is the NWS heat index (47) computed from the hourly temperature and dew point of 14 ASOS stations, May–August 2026 (48), together with the NWS heat products from the same archive (53); PM_2.5_ is AirNow’s daily grid of the 24-h mean AQI (0.0225°), read at each site’s cell (49); norovirus GII is the state’s Cal-SuWers dataset (54): the six Southern California plants, 23 January 2023 to 18 October 2026, as weekly plant medians. No individual-level data were used.

#### Forecasting scheme

Twenty-four models in four families forecast each series at horizons *h* ∈ {1, 2, 3} (*Appendix*, Section A6): the benchmarks of the forecasting literature (persistence, seasonal naive, seasonal mean, drift) (61); nine trend and mean-reversion extrapolators; exponential smoothing (simple, Holt, damped), ARIMA by AICc, and the Theta method, fitted by maximum likelihood; and six pooled learners. Counts are forecast on the cumulative scale and scored on the increment; levels on log(1 + *y*). At each series, horizon, and issue date the champion is the model with the smallest mean absolute log error over its last 20 resolved forecasts; weighted mixtures, the median, and the mean of the twenty-four are issued beside it, and the forecast used for decisions is chosen among these out of sample, on the targets before the analysis period. Intervals are 50% and 80% conformal from the forecast’s own resolved errors; skill is the mean absolute log error and the weighted interval score relative to persistence (62); nothing issued at *t* uses a later observation.

#### Importation index

For origin *i* with *N*_*i*_ attributed passengers and forecast incidence *λ*_*i*_ per person-day, *E*_*i*_ = *N*_*i*_*λ*_*i*_*D* with *D* = 8 infectious days.

#### Bands and value

A heat advisory or an extreme heat watch for the station’s zone is treated as VERIFY and an extreme heat warning as ACT (*Appendix*, Section A7). For a flag with *a* hits, *b* false alarms, *c* misses, and *d* quiet cases, acting on it costs less than both never acting and always acting when *c/*(*c* + *d*) *< C/L < a/*(*a* + *b*) (40) (*Appendix*, Section A5).

#### AI use

From the authors’ in-depth notes and outline, Claude Fable 5.1 and 5.2 (Anthropic) wrote and ran the code and drafted text and figures, in rounds reviewed and corrected by the authors, who are accountable for all content (*Appendix*, Section A10).

#### Data, Materials, and Software Availability

One repository, https://github.com/andrewjholbrook/PHIA (63), holds the four pipelines, and one command rebuilds every figure, table, and number from the raw inputs; the HSOC wastewater compilation is available on request, and the other inputs are public.

## Data Availability

One repository, https://github.com/andrewjholbrook/PHIA, holds the four pipelines, and one command rebuilds every figure, table, and number from the raw inputs; the HSOC wastewater compilation is available on request, and the other inputs are public.

https://immunizationdata.who.int/global/wiise-detail-page/measles-reported-cases-and-incidence

https://data.cdc.gov/Public-Health-Surveillance/CDC-Wastewater-Data-for-Measles/akvg-8vrb

https://publichealth.verily.com/

https://data.ca.gov/dataset/cdph-wastewater-surveillance-data-california

https://www.transtats.bts.gov/

https://files.airnowtech.org/

https://mesonet.agron.iastate.edu/

## ACKNOWLEDGMENTS

We thank Ciara M. Weets, Aleksandra Stamper, and Braylee Weets for help with securing data and helpful comments. A.J.H. is supported by NIH grant R35 GM165927 and NSF grant DMS 2236854. S.B. was supported in part by NSF grant DMS 2113778 and NIH (NIGMS) grant R01 GM148761. This work was supported in part by the Gordon-Levin Endowed Chair in Infectious Diseases and Public Health at UCLA (A.W.R.).

## Appendix

### A1. The five layers of the PHIA architecture

Fig. 1 of the main text presents the architecture. This section gives the detail of its layers for which the main text had no room. The architecture has five layers, traversed in order: data, modeling, integration, decision support, and products. Four feedback loops return information to the earlier layers. Governance applies to every layer and is not added at the end.

#### Layer 1: data inputs

Fig. A1 places the candidate data sources by the two properties that determine how they can be used: latency (the delay between an event and its report) and spatial resolution. The streams come from established kinds of surveillance: syndromic surveillance from emergency department chief complaints (64, 65), event-based surveillance from unstructured reports (66), and wastewater-based epidemiology, which tracked community infection through the COVID-19 pandemic and now operates at national scale (67–69).

**Fig. A1.**
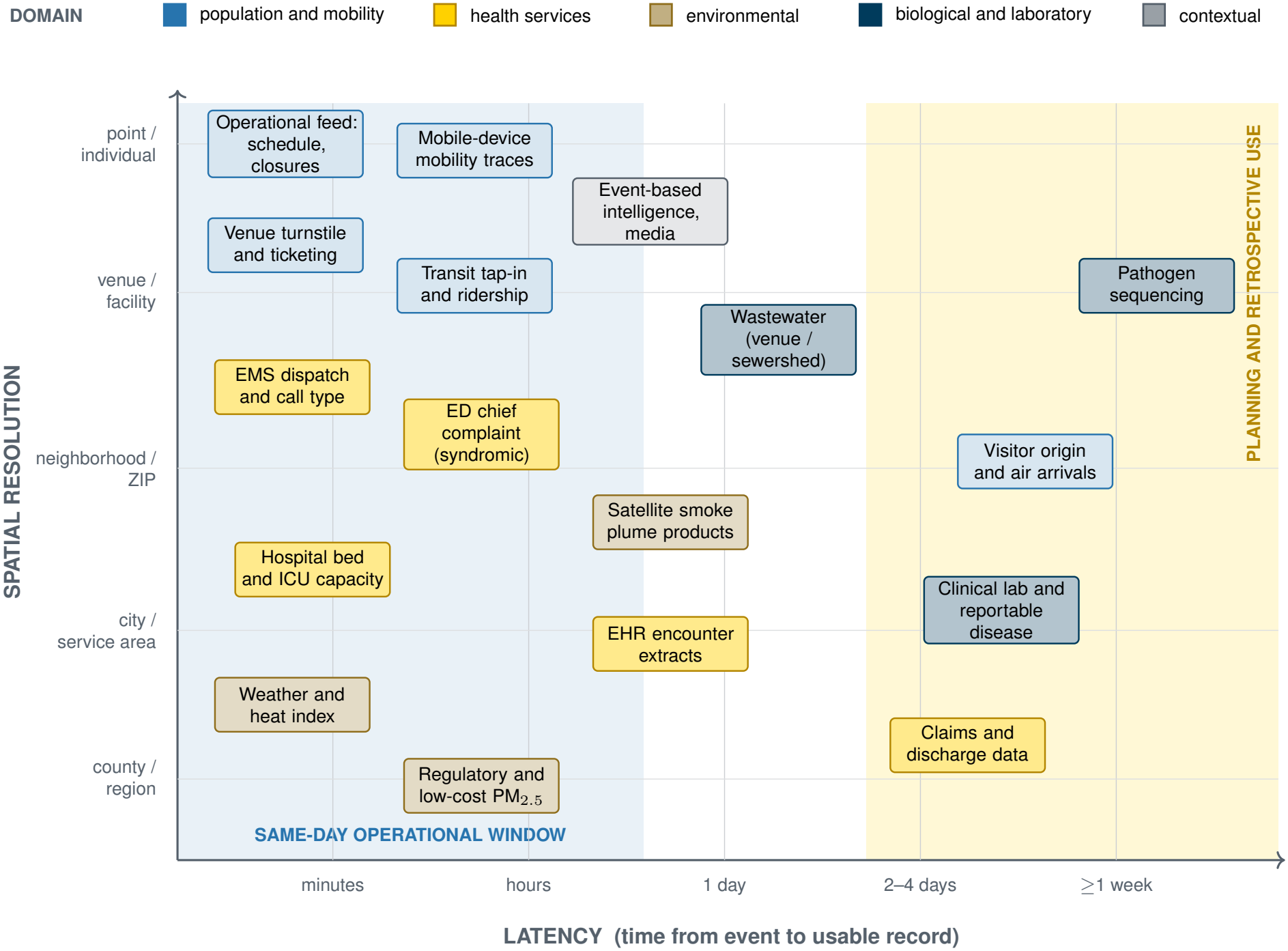
Data inputs placed by latency and spatial resolution; color shows the domain. The placement shows typical conditions in Los Angeles County and is not a fixed property of the type of data. Latency depends largely on a data-sharing agreement and a processing pipeline, so investment can move most sources to the left, and early investment there has the highest return. Sources in the right-hand band cannot support same-day decisions, and showing them on an operational display as if they could is a common design error with real consequences. Sources in the upper band have the greatest risk of re-identification and are subject to the aggregation standards described in Section A3. ED, emergency department; EHR, electronic health record; EMS, emergency medical services; ICU, intensive care unit; PM_2.5_, fine particulate matter (diameter under 2.5 micrometers). The authors’ diagram, edited with Claude (Section A10).

The figure shows three things. First, health-services and environmental data are available on the same day, whereas biological and laboratory data, which are the most specific about what is happening, arrive later. For this reason the integration layer must handle signals with different lead times and cannot assume that they describe the same moment. Second, the data with high spatial resolution and low latency are the most useful for operations and also the most sensitive, because the same two properties create the risk of re-identification (70) and, for mobility data, concerns about surveillance. Privacy protection is therefore needed most where the data are most valuable. Third, a source’s place in the figure can change. Its latency depends on a data-use agreement, an extraction pipeline, and a quality-control step, and each of these can be negotiated or engineered. In practice, work on data agreements should start when model development starts, because agreements take longer to negotiate than models take to build. Starting the agreements late is the most common sequencing error in projects of this kind. Two sources need a specific note: hospital discharge data and laboratory orders. Hospital discharge data are not available in real time, because they are coded and released months after the fact. Same-day monitoring therefore depends on emergency department chief complaints, EMS runs, bed census, and laboratory orders. Laboratory orders are available earlier than laboratory results, since a rise in requests for measles serology or PCR precedes the results by days, and the HSOC is testing orders as an early indicator. Before a Games, the least well known part of the infectious disease picture is which infections are circulating in the region and where. Two investments would address this. One is wastewater sampling across the region well before the Games, so that a detection in July 2028 can be compared with a baseline. The other is a risk assessment for each country of origin that integrates global surveillance data. The HSOC has begun these assessments, and the importation index of Section A6 contributes to them.

#### Layer 2: analytic and modeling layer

The modeling layer has six model families, numbered M1 to M6 in the order that follows. Each has a mature literature: population and mobility modeling (32, 55, 71, 72), spatiotemporal small-area modeling (73–75), mechanistic transmission modeling (76–78), environmental exposure and health-impact assessment (12, 79, 80), healthcare-demand forecasting (81–83), and anomaly detection and nowcasting (84–88). Scenario simulation, used at national scale during the COVID-19 pandemic, draws on the transmission and demand families (89). The output of one family is often an input to another. For example, M1, the population and mobility family, takes device counts, transit data, and ticketing data and estimates how many people are in each place, hour by hour. Every family that needs a denominator uses that estimate. M4, environmental exposure, takes monitor and weather data and estimates heat and smoke exposure by neighborhood. Its output goes to M5, healthcare demand, where it changes the expected mix of cases. The importation index of Section A6 uses two families: M1 supplies passengers by origin, M3 supplies incidence at the origin, and their product goes to the integration layer. The links between the families matter for two reasons. M1 (population and mobility) supplies the denominator for both M3 (transmission) and M5 (healthcare demand), M4 (environmental exposure) changes the mix of cases that enters M5, and M3 supplies incidence trajectories to M5. First, coupled models must be versioned and rerun together. If a mobility model is updated alone, the transmission and demand forecasts that depend on it change as well. If the archive does not record which version of the mobility model produced each forecast, the forecasts cannot be scored correctly afterwards. Second, and more important for the integration layer, the errors of coupled models are correlated. If M3 and M5 both indicate rising pressure, they may be two independent lines of evidence, or both may reflect a single mobility estimate that each of them uses. Agreement between coupled models is therefore weaker evidence than agreement between, for example, wastewater and syndromic data. Table A1 maps each model family to the decisions it can inform. This mapping is the basis of PHIA’s claim to connect methods to decisions.

**Table A1.**
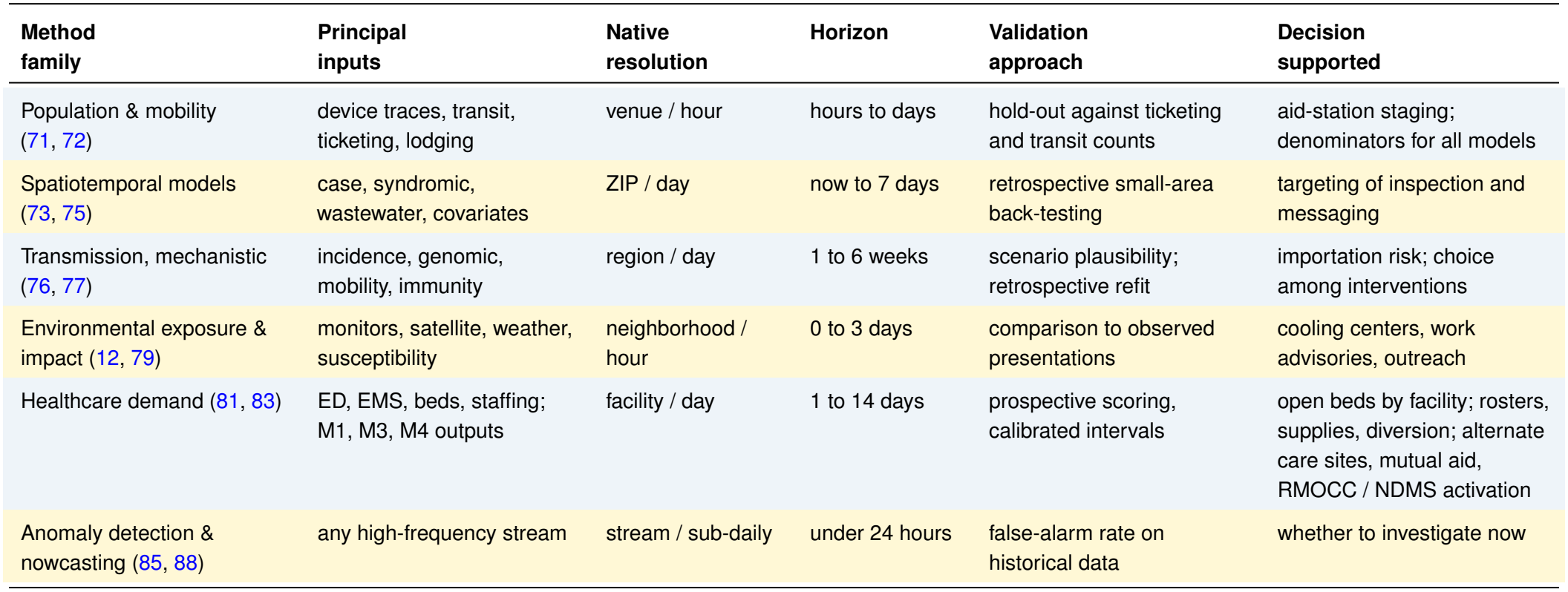
Method-to-decision mapping. Resolution and horizon are the values achievable with data plausibly available in Los Angeles County, not theoretical limits. The final column is the test for admission to the operational system: a family with no entry there is useful for research but is not a component of decision support. ED, emergency department; EMS, emergency medical services; RMOCC, Regional Medical Operations Coordination Center; NDMS, National Disaster Medical System. M1, M3, and M4 denote the population and mobility, transmission, and environmental exposure model families.

| **Method family** | **Principal inputs** | **Native resolution** | **Horizon** | **Validation approach** | **Decision supported** |
|---|---|---|---|---|---|
| Population & mobility (71, 72) | device traces, transit, ticketing, lodging | venue / hour | hours to days | hold-out against ticketing and transit counts | aid-station staging; denominators for all models |
| Spatiotemporal models (73, 75) | case, syndromic, wastewater, covariates | ZIP / day | now to 7 days | retrospective small-area back-testing | targeting of inspection and messaging |
| Transmission, mechanistic (76, 77) | incidence, genomic, mobility, immunity | region / day | 1 to 6 weeks | scenario plausibility; retrospective refit | importation risk; choice among interventions |
| Environmental exposure & impact (12, 79) | monitors, satellite, weather, susceptibility | neighborhood / hour | 0 to 3 days | comparison to observed presentations | cooling centers, work advisories, outreach |
| Healthcare demand (81, 83) | ED, EMS, beds, staffing; M1, M3, M4 outputs | facility / day | 1 to 14 days | prospective scoring, calibrated intervals | open beds by facility; rosters, supplies, diversion; alternate care sites, mutual aid, RMOCC / NDMS activation |
| Anomaly detection & nowcasting (85, 88) | any high-frequency stream | stream / sub-daily | under 24 hours | false-alarm rate on historical data | whether to investigate now |

#### Layer 3: integration and intelligence

The integration layer aligns the streams in time and space, compares them as they stand at the issue time, applies the reconciliation rule of Fig. 2*B* of the main text, and passes the uncertainty on with each summary. Formal methods for the problem exist, including prospective statistical surveillance (90) and Bayesian evidence synthesis across surveillance streams (36, 91), but operational systems rarely use them. *Alignment before comparison*. The signals do not describe the same moment. Wastewater concentration usually rises before patients present. For measles, a wastewater detection has preceded case confirmation by about a week at the county level and sometimes by much longer: in New Mexico in 2025 the health department was notified of the first detections in two counties five and twelve days before their first laboratory-confirmed cases (92), and Oregon’s first detection in 2024 preceded the first confirmed case by ten weeks (93). Laboratory confirmation comes later than presentation, and EMS volume is nearly concurrent with it. If these streams are compared without correcting for the lags, they appear to disagree when they do not, and this happens when a real disagreement would matter most. Alignment also requires a common spatial unit, and the boundaries in use do not nest: sewersheds, ZIP codes, hospital service areas, and venue perimeters cross one another. This is the change-of-support problem (94, 95). Converting between areas adds error, and the system must report that error with the estimate. *Comparison at the issue time*. The streams are updated at different times, and the main text does not state the rule for comparing them, so it is stated here. At each issue the layer compares the streams as they stand at the issue time. Each stream enters with its most recent value and an uncertainty that grows with the age of that value. The layer does not shift the clinical series back to the date of the last wastewater sample, which would discard the most recent and most specific data and delay every decision until the slowest stream reports. It also does not invent values for days without samples. The clinical streams (chief complaints, laboratory orders, reported cases) are nowcast to correct for reporting delay, with the methods of the anomaly-detection and nowcasting family (87, 88), because the counts of the most recent days are incomplete. A sampled series such as wastewater, with two or three samples a week at the plants of Section A8, is extended from its last sample to the issue time by its own forecast. The one- and two-week-ahead forecasts of the norovirus case study are forecasts of this kind. A band is then formed from each stream’s current estimate and interval, and the reconciliation rule compares the bands. Two safeguards apply. First, a stream whose last value is older than its sampling interval (more than a week for a plant sampled twice a week) is treated as missing, so that the rule counts one signal and calls for verification, not escalation. Second, the lag correction assigns each stream to the week of transmission that it describes (wastewater to shedding, clinical data to onset plus reporting delay), so that agreement means agreement about the same week of transmission and not about the same date of arrival. The retrospective analyses of the main text did none of this. The measles index was issued at the end of each month from a single release of WHO’s counts, and the detections were placed at their sample dates. Each Monday’s norovirus forecast used the weekly medians of the samples up to the issue week; weeks without samples were filled only within the training series, flagged, and never scored (Section A8). Heat and smoke are measured daily and without delay. Comparison as of the issue time is therefore a feature of prospective operation, and the shadow run of Section A5 would archive every stream as it stood at each issue. *Reconciliation rules, agreed in advance*. The rule is simple on purpose. What matters in operation is that the rule is agreed before the event, so that when a signal rises at 02:00 the staff follow a playbook and do not have to debate whether the signal is real. A playbook is not a response agreed in advance. It sets how signals are interpreted, who is told, and which options are put before the decision-makers; what is done remains their judgment on the day. The operations and management literature supports this much advance structure. High-reliability organizations act coherently under stress because roles, thresholds, and routines are set in advance (96, 97). Humanitarian forecast-based financing goes further and pairs forecast thresholds with actions and funding agreed in advance (98). WHO’s 2026 guidance on heat at mass gatherings asks organizers to define thresholds, risk tiers, actions, and decision authority before the event, and to treat the thresholds as support for decisions and not as rigid cut-offs (38). The weight given to a signal should reflect its past skill for the specific threat and not a fixed ranking, because a stream that leads for one threat may lag for another. Where models are coupled, the system gives their agreement less weight than the agreement of independent streams. *Uncertainty kept in the summary*. Uncertainty is often dropped when an analysis is summarized for presentation. Two commitments prevent this. Every estimate that reaches the decision layer has an interval and a flag that shows which data were missing when it was produced. The coverage of the intervals is audited afterwards with proper scoring rules (35, 37). A system whose 90% intervals contain the truth 60% of the time is misleading, and it reduces trust in everything else the system produces.

#### Layers 4 and 5: decision support and products

The decision layer is organized by question and not by metric: where risk is increasing, what happens next, who is vulnerable and where, what capacity is required, and which action changes the trajectory. For each question the layer names the evidence that answers it, the decision it supports, the owner of that decision, and the lead time available, as the table of Fig. 2*C* of the main text does for the three case studies. Naming the lead time makes the layer testable: a model whose horizon is shorter than the lead time of a decision cannot support that decision, however accurate it is. The admission rule is that a model output is admitted only if a named decision-maker can identify a decision that different values of it would inform. The rule tests relevance and commits no one to an action. No decision-maker is asked to say in advance what they will do, because that depends on circumstances that a rule cannot foresee. The rule has three effects. It excludes outputs that are interesting but cannot be acted on. It requires early engagement with the people who will use the system, because the rule cannot be applied without them. And it replaces the question of whether a model is good enough with a question that can be answered: whether it is good enough for this decision at this lead time. Naming owners has a further effect. It shows, before the Games and not during them, where the decision that an analysis supports is the responsibility of an agency that has not agreed to receive the analysis. Such gaps are problems of governance that take a long time to resolve, and it costs far less to find them in 2026 than in 2028.

All products, for the operations center, for executives, for the public, and for analysts, are produced from one versioned set of estimates with one issue time, so that an executive brief and a public advisory issued on the same morning cannot disagree. The executive product exists already: through the World Cup the HSOC issued a daily situation report to decision-makers across the host cities and managed the communications to them (7). A public advisory has a further obligation. An advisory that reports a risk without naming an action the reader can take causes worry and gives the reader nothing to do, and some of the people affected have limited ability to act, such as outdoor workers who cannot choose their hours (99) and unsheltered residents who cannot choose their exposure (100). An advisory for them should come with the service that makes the action possible, or it should state plainly what the advisory cannot do.

#### Feedback and updating

The four loops of Fig. 1 of the main text differ in how often they run and in what they change. Loop L1 (observation, continuous) returns realized outcomes as data. This is the ordinary operation of a surveillance system, and it requires only that outputs be stored in a form that the system can read again. Loop L2 (calibration, weekly) scores issued forecasts against observed outcomes with proper scoring rules (37, 101) and updates the model weights of any ensemble (102, 103). Each forecast must be scored in the form in which it was issued, with its original issue time, and not only after the models have been refitted to later data (35). Loop L3 (framing, per event) uses the questions that are actually asked to change what is integrated and displayed. An alert dismissed without action, a panel never opened, and a question that decision-makers answer without the system each show that a product answers the wrong question. The product should then be redesigned; users should not be asked to try harder. Loop L4 (action, as intervened) records that interventions change the system being measured. Opening a cooling center changes who is exposed, and a messaging campaign changes care-seeking and therefore syndromic counts. Data collected after an intervention therefore do not show what would have happened without it, and treating them as if they did biases both the retrospective evaluation and the next forecast. Interventions must be logged as data, with time and place.

### A2. What existing mass-gathering surveillance and intelligence systems do

Table A2 compares PHIA with the surveillance and intelligence systems that hosts of recent mass gatherings have run and with the global tools available to them. The comparison uses the dimensions of the main text: whether the published description reports forecasts that were issued and scored; whether it reports independent streams reconciled by a rule agreed in advance; whether it records the owner, threshold, and lead time of each decision the system informs; whether the system covers more than infectious disease; and whether it was built to persist. The review is focused and not systematic. It covers the published descriptions of the host systems of the last four Olympic and FIFA cycles, the early-warning system of the Hajj, and the two families of global tools that concern importation, and it assesses each on the same dimensions. A practice may exist without being reported in a published description, and the table should be read with that limit in mind. The pattern is consistent. Host systems aim at early detection: they report what has already presented, within a day in most cases and within an hour at the 2019 Hajj, and they verify and review their alerts before acting. In these operations centers the analysts who write the daily report integrate many data streams. The published accounts present the decision owners as recipients of the report, and they seldom record thresholds or the actions taken at them.

Forecasts and models are part of this practice. Planning for a mass gathering begins with a risk assessment, which is made before the event and used to set priorities and allocate resources (4, 22), and Paris published its prioritization of pathogens for wastewater surveillance in advance (6). Before the Rio de Janeiro Games of 2016, CDC projected which countries were at risk of sustained Zika virus transmission after importation by a traveler to the Games, and found that travel to the Games was under 0.25% of travel to the countries then affected (104). The Games went ahead. No case of Zika was afterwards linked to them, and none was found among 117 members of the Spanish team who were tested on their return (105). The Zika epidemic of that year is therefore consistent with the record that outbreaks at summer Games are rare (15): the epidemic was in the host country, and it did not spread through the Games. Before the Tokyo Games, real-time analyses of the effect of the Games on COVID-19 were presented to the organizing committee and evaluated afterwards against what happened (106), and wastewater was sampled inside the Olympic and Paralympic Village (107). A dynamic model estimated new cases among athletes within the closed loop of the Beijing Winter Games of 2022 (108). For the Paris Games, a research demonstration project endorsed by the World Meteorological Organization was set up to run forecasts of thunderstorms, urban heat, and air quality at a resolution of about 100 m alongside the operational forecasts and to compare them daily with observations (109). At Milano-Cortina 2026, respiratory illness among the United States team’s athletes was forecast by structured elicitation from clinicians who had worked at earlier Games, with an evaluation intended after the Games (110). WHO’s guidance has moved in the same direction. Its guide to event-based surveillance for mass gatherings treats public health intelligence as the key to early warning, alert, and response (111). Its review of heat, air pollution, and solar ultraviolet radiation at mass gatherings identifies the gaps for research (112). Its 2026 guidance on heat asks organizers to link forecasts to thresholds, risk tiers, actions, and decision authority, and to log each decision (38).

What remains unsettled, in these accounts and in practice, is how best to integrate such forecasts with surveillance. Few accounts report forecasts that were scored against what followed, rules agreed before the event for reconciling signals that disagree, or a record of who acted at which threshold and with what lead time. The global tools estimate importation, qualitatively through event-based surveillance and probabilistically through the air-transportation network, and they are not connected to a host’s local signals. The forecasting hubs forecast and score on a fixed schedule, for no particular event or owner. PHIA does not claim these elements as new. What it adds is their combination, stated explicitly so that it can be tested: an index for each threat, built from origin incidence, arrivals, susceptibility, and places of contact; a reconciliation rule that compares the index with local signals; owners with thresholds and lead times; a scored forecast archive; and more than one class of threat, in one architecture designed to outlast the event.

**Table A2.** Mass-gathering surveillance and intelligence systems compared with PHIA on the dimensions of the main text. “Streams” lists the data the system combined; “forecast” asks whether the published description reports forecasts that the system issued and scored; “rule” whether it reports independent streams reconciled by a rule agreed in advance; “owners” whether it records the decision owner, threshold, and lead time; “threats” the classes of threat covered; “persists” whether the system was designed to outlast the event. Sources are the published descriptions cited; “none reported” and a dash describe the published description and not necessarily the practice, and the forecasts and models made for the same events outside these systems are discussed in the text.

| System (event) | Streams and products | Forecast, scored | Rule | Owners, thresholds, lead times | Threats | Persists | Source |
|---|---|---|---|---|---|---|---|
| London 2012 (HPA syndromic) | GP in-hours and out-of-hours, NHS Direct, and ED syndromic systems; statistical exceedance alerts; daily reports | none reported | analyst judgment | recipients named; no thresholds reported | infectious (syndromes) | yes: became the national real-time syndromic service | (1) |
| Rio 2016 (participatory) | crowdsourced symptom reports through the Guardians of Health app alongside the national event-based system; daily | none reported | – | – | infectious | – | (113) |
| Tokyo 2020 (Tokyo Metropolitan Government) | notifiable, sentinel, syndromic, cluster, and ambulance-transfer surveillance and the Tokyo Infectious Alert system; daily reports | none reported | analyst judgment | – | infectious (non-COVID) | – | (24) |
| Tokyo 2020 (WHO event-based) | EIOS media screening: 103,830 items, 587 signals, none judged a significant risk | none reported | triage criteria | reported to NIID | infectious | yes (EIOS) | (28) |
| Qatar 2022 | notifiable-disease and laboratory reporting (SAVES) with focal points in every facility and enhanced sentinel surveillance; daily and weekly trend reports; clinicians’ notification rate raised from 2.5% to 41%; wastewater surveillance of SARS-CoV-2, enterovirus, and poliovirus at five treatment plants | none reported | – | – | infectious | national system | (27, 114) |
| Hajj 2019 (HEWS) | ED and outpatient records of 16 hospitals read hourly, hotline event reports; moving-average alarms (121) reviewed by two epidemiologists; 49 field investigations, 2 confirmed events | none reported | alarm verification by rule | response teams; 6-h response target | infectious, heat illness, trauma | planned national expansion | (25) |
| Paris 2024 (Santé publique France) | national ED and physician networks, mandatory notification, targeted wastewater, event-based; pathogen prioritization published in advance; daily bulletins | none reported | analyst judgment | – | infectious | built on national systems | (5, 6, 26) |
| 2026 World Cup (HSOC) | health-system and health-department data across host cities in three countries; wastewater compilation; curated daily situation reports to decision-makers | none reported (the analysis in this paper is retrospective) | analyst judgment | decision-makers named as recipients | infectious | continues in steady state, with weekly situation reports from August 2026 | (7, 115) |
| Global event-based surveillance (EIOS and similar) | screening of open sources with qualitative assessment of importation, spread, and impact | no | triage criteria | – | infectious | yes | (28) |
| Air-network import-risk models | effective distance and import probability by country from the world air-transportation network | probability of import, not a time series; not scored against local outcomes | – | – | infectious | research tools | (29, 30) |
| Forecast hubs (COVID-19, influenza) | ensemble probabilistic forecasts of cases, hospitalizations, and deaths, weekly, scored with proper scoring rules | yes | – | no event; no owner | infectious | yes | (31, 89, 103) |
| PHIA (this paper; a design, evaluated retrospectively) | the streams above plus airline flows, origin incidence, and wastewater; twenty-four-model forecasts at every horizon; global-to-local index; action bands | yes, issued, scored, archived, and published | yes, agreed in advance | owner, threshold, and lead time per decision row; thresholds set by the owner from costs and losses | infectious, smoke, heat, healthcare demand | designed to persist | this paper |

### A3. Principles for building and operating PHIA

The architecture specifies what PHIA computes. The principles below govern how it must be built and run. Each becomes much more expensive to satisfy the later it is addressed, which is why the main text includes them in the stages of Section A5 and does not treat them as details of implementation.

#### Data governance

The limiting factor is not modeling capability but access to data, their latency, and permission to use them. Agreements with county health, hospital systems, EMS agencies, environmental agencies, and mobility data providers should start at the same time as model development. Each agreement should specify which data are shared, at what latency, and in what form, because a source delivered monthly cannot support a system designed for daily decisions, whatever else the agreement permits. Much of this work has been done: the HSOC holds the agreement templates and HIPAA-compliant workflows under which it received health-system and health-department data for the World Cup. PHIA would extend those instruments to the forecasting and modeling components and would not draft new ones.

#### Privacy and re-identification

The data that are most valuable for operations (fine-grained mobility, facility-level health-service use) also have the greatest risk of re-identification: four spatiotemporal points are enough to re-identify most individuals in a mobility trace (70). Minimum aggregation standards, thresholds for small-cell suppression, and a documented re-identification review should be defined before any data are ingested and applied consistently across products, following the aggregation frameworks developed for mobility analysis during the pandemic (55, 116). Mobility data need particular care: their public health value is real, and so are the concerns they raise about privacy, consent, and civil liberties (32). The problem can be solved, and the HSOC solved it for the World Cup. It supported decisions with curated, aggregated data, and no one in the center held identifiable records, because a decision needs the count and not the individual record.

#### Equity

The populations most exposed to heat, smoke, and gaps in healthcare access in Los Angeles also have the least capacity to contest how data about them are used, and they are the least likely to be well represented in the data streams on which the system relies, a problem known as data absenteeism (56, 117). Two safeguards follow. In the analysis, outputs should be stratified and reported for small areas, since regional averages hide the concentrations that matter (14). In procedure, an equity review should assess both what the system measures and what it omits, and it should be conducted with community partners and not only within the university (118). Susceptibility matters as much as exposure. Smoke harms most the people with heart or lung disease, older adults, children, and pregnant women. Children spend more time outdoors, are more active there, and inhale more air for their body weight than adults, so the same air gives them a larger dose (119). In California’s heat wave of 2006, children under five and adults of 65 and over were at greatest risk (11), and heat also raises the risk of adverse pregnancy outcomes (120). These groups will be among the spectators, volunteers, and school groups at the venues, and they live in the county in every other week as well. The measles brief and the analysis that links heat and smoke to emergency-department demand (Section A5) are meant to serve children, outdoor workers, and unsheltered residents throughout the year. In this sense the applications of the main text serve Los Angeles County now.

#### Uncertainty communication

Communicating uncertainty to decision-makers is a recognized challenge (121, 122). Model outputs delivered under time pressure may be read as point predictions, whatever intervals are attached to them. The representation of uncertainty is therefore a design problem for the output layer and not a caveat for a methods section. We argue that action bands (ranges over which the recommended action does not change) are easier to use in operations than numeric intervals, because they express statistical uncertainty in terms of the decision.

#### Validation and the reporting of failure

Every component in operation should have a validation plan specified in advance, prospective scoring, and a published retrospective evaluation that covers the Games period (35, 103). Documented accuracy, including documented failure, is what turns a demonstration into infrastructure. A system that publishes only its successes gives a future user no basis for judging how much to rely on it, and for this reason the after-action literature from earlier mass gatherings is much less useful than it could be. The decision-maker decides whether to use a forecast, and the published record indicates that most do not (20, 21). Evidence of the kind that the case studies begin to supply can change that decision: a scored record against past events, a stated lead time, and a statement of what would have been done differently. Papers such as this one, and the archives on which they are based, are the means by which a forecast becomes acceptable as evidence.

#### Cross-sector partnership

PHIA is a cross-sector undertaking and not an academic project with agencies as observers. It draws on academic groups, public health agencies, healthcare systems and EMS, community organizations, and technical or industry partners, and each contributes something the others cannot. Academic groups contribute methods and the capacity to evaluate prospectively. Agencies contribute operational authority, data stewardship, and knowledge of which decisions are actually made and when. Healthcare systems and EMS contribute clinical and dispatch data and the context needed to interpret them. Community organizations contribute standing relationships with the populations least well represented in the data (56, 117). Technical partners contribute the engineering that keeps a system running reliably at 02:00. We deliberately do not assign these contributions to institutions here. A workable division of labor depends on funding, existing agreements, and the interest of each institution. It will differ across the components that the program takes on first, and the partners should negotiate it among themselves; no one of them should specify it in advance. The published record does suggest what durable arrangements have in common. Academic-practice partnerships, formalized in the academic health department model, report benefits for services, training, and workforce on both sides (123, 124). Community engagement is among the lessons of the COVID-19 response that have had to be relearned most often (118). The COVID-19 forecasting and scenario hubs showed that standing collaborations between government and academia can produce analytics that inform the response on an operational schedule (31, 89). That such collaborations are also the most plausible way to sustain this kind of capability between events is our inference and not a finding of those studies. Two commitments are worth making early, however the roles are finally divided. First, responsibility for scientific standards and for the interpretation of outputs should be held explicitly by a named party and not spread across the partnership, since the admission rule and the scoring both require someone who is accountable for saying what an estimate does and does not support. Second, the public health agencies of Los Angeles should be able to operate the platform after any single technical partnership ends. The outcome to avoid is a system that works only while a vendor relationship is funded. Who hosts and runs the platform after 2028, and with what funds, is not settled here. The record of event surveillance is the reason to settle it before the Games and not after them: London 2012 left England a syndromic service that still operates (1, 2), whereas event-limited surveillance is expensive and rarely outlasts the event unless it is designed into routine practice from the start (3, 4). The roadmap commits only to the requirement that the county’s agencies be able to run the platform. Whether the county, the university, or the two together host it, and how its operating cost is met, should be decided in the agreements that precede the models. Communication also has owners. The county health officer speaks to the emergency operations center, the hospitals, and the public. The HSOC speaks to the decision-makers it serves, in the daily report and between reports. LA28 speaks to venues, teams, and the governing body. The community organizations speak to the residents whom the data under-represent. The system’s task is to give each of them what it needs, in the form it uses and as fast as it needs it, and not to come between them.

### A4. Action thresholds and the quantities of the global-to-local risk assessment

#### Two thresholds

The decision layer distinguishes elevated risk (VERIFY) from an opportunity to intervene (ACT). At VERIFY, staff check the signal: they re-check the denominator, the nearest monitor, the sampling frequency, and the reporting lag, and they issue the brief more often. These checks cost staff attention, so the threshold is set low, and the number of false alarms it may produce is limited by the attention of the people who read the brief. (The HSOC’s experience is that a curated daily report is read and a dashboard that displays everything is not.) At ACT, a countermeasure is put before its owner, and the threshold follows from the cost–loss decision problem (39, 40). Let a countermeasure cost *C*, and let the event, if it occurs without the countermeasure, cause a loss *L* that the countermeasure averts. Let *p* be the forecast probability that the event occurs. Acting costs *C* with certainty, and not acting costs *L* with probability *p*. Acting has the lower expected cost when *C < pL*, that is, when

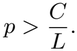

If the countermeasure only reduces the loss to *L*^*′*^, the threshold is *C/*(*L* − *L*^*′*^). The quantities on the right depend on the threat and the countermeasure, not on the model. Severity and transmissibility determine *L*. The available countermeasure and its own lead time determine *C* and limit the horizon at which *p* must be known. The owner sets both. The architecture supplies a calibrated *p*, which is why coverage is audited: if an 80% band covers only 60% of outcomes, the comparison with the ratio has no meaning. The bands of the main text are illustrative: ROUTINE below 2 and ACT above 6 expected infectious arrivals per 30 days for the measles index from all origins, and 1.0 and 2.5 for its US-origin part; the heat-index and AQI categories for heat and smoke; and the 75th and 90th percentiles for norovirus. They take the place of thresholds for which the owners have not yet estimated *C* and *L*. The cost–loss model has been applied in public health where health services use weather and climate services: heat–health warning systems, whose costs have been compared with the deaths they avert (80); climate-driven early warning for dengue, where a decision-tree evaluation of a state-level system finds that the cost of the response and the false-alarm rate are the main drivers of cost-effectiveness (125); and humanitarian forecast-based financing (98). Its application to epidemic forecasts is recent. When influenza forecasts are scored by their value across cost–loss ratios, the models rank differently than under the log score, and over-prediction is separated from under-prediction, which the usual scores do not do (126). The two owners of Fig. 2 of the main text are at different places on the relative value curve (40). Most of a county health officer’s countermeasures are cheap relative to the loss they avert (a verification, an outreach for prophylaxis, an advisory), so *C/L* is small and the threshold is low. A forecast is most valuable to a user whose ratio is near the base rate of the event, and it has no value at the extremes. For a user with a small ratio, the forecast therefore helps less with the decision to act than with the direction of attention (which plant, which airport, which week), and this is the VERIFY tier. The health officer also has expensive decisions whose cost can be estimated, an outbreak response among them (a median of $152,308 per US measles outbreak and $32,805 per case in the years since elimination (127)), and these are the ACT rows. The loss is often not monetary, and the loss of credibility after a false alarm is a real part of *C*, which is why the false-alarm rate of VERIFY must stay within what the readers of the brief can attend to. For the organizer, *C* and *L* are monetary and the cost–loss model applies directly. The organizer therefore owns the rare and expensive ACT decisions and the health officer the cheap and frequent VERIFY decisions, and the same forecast serves both at different thresholds. For measles, the loss is greatest among the contacts whom vaccination cannot protect in time. Post-exposure prophylaxis is the vaccine within 72 hours of exposure or immune globulin within six days. Immune globulin is recommended for infants under 12 months, for pregnant women without evidence of immunity, and for severely immunocompromised persons, although infants of 6 to 11 months may be vaccinated instead if they are reached within the 72 hours (41). Families who visit with infants therefore raise *L*, and lower *C/L*, beyond what the county’s own age structure implies. Immune globulin also has a lead time of its own. It is given intramuscularly to infants and intravenously to pregnant and severely immunocompromised contacts (41), and the intravenous product has to be found and infused in a clinical setting within the six days. Its supply is therefore one of the things to arrange before an alert.

#### From a risk index to the probability of an actionable event

The cost–loss comparison needs the probability of the event on which the owner acts, and the case studies supply it to different degrees. For heat and smoke, the event is the exceedance, at a venue’s station or grid cell, of a category that the agencies themselves use, and the forecast’s interval gives its probability directly. A point forecast at the threshold corresponds to a probability of one half, and an upper 80% bound at the threshold corresponds to one in ten. The coverage of the intervals (Table A4) is the check on those probabilities. For measles and norovirus, the forecast is of an index, and an index is not the owner’s event. The measles index *E* is the expected number of infectious arrivals in 30 days under the assumptions of Section A6. If arrivals were independent, the chance of at least one would be 1 − *e*^−*E*^, which is already 0.86 at the illustrative VERIFY threshold of 2. The index therefore cannot serve as the probability with which the cost of a countermeasure is compared. The events on which the county program acts are narrower and rarer: an infectious traveler identified in time for an exposure notice, a secondary case, an outbreak. Whether their frequency rises with the index, and how steeply, is an empirical question that the retrospective analysis cannot answer. We propose to convert the index to a probability by calibration. Each issue in the archive pairs the index and its local signals with an indicator of whether the event followed within the horizon of the decision. A monotone regression of the indicator on the index, logistic or isotonic, converts the index to a probability, and a reliability diagram checks the result. The same method applies to a sewershed, where the pairs are a plant’s forecast band and the outbreak reports of its catchment in the following weeks. Four things must be settled with the public health data partners before any threshold can be set from costs and losses. The first is the definition of the event for each decision row: which notices and which outbreak reports, over which window. The second is the records themselves, dated precisely enough to be ordered against the issue dates (the county has offered its exposure notices, syndromic feed, and outbreak reports). The third is a sufficient number of events for the calibration to be reliable. For measles in one county and one season the events will be few, so the design includes pooling across seasons and across the host cities of the HSOC’s network, and reporting the calibration with its uncertainty. The fourth concerns what the calibrated probability means once a brief is acted on. The cost–loss comparison needs the probability of the event if the countermeasure is withheld, and a record in which countermeasures were taken gives the probability under that practice. Section A5 discusses this distinction. Until these are settled, the bands of the main text are thresholds on the index, chosen for illustration, and the relative values of Section A5 are those of forecasting the measured series, not of averting the event.

#### The five quantities

The risk assessment of Fig. 2 of the main text weighs five quantities. The risk index is a function of four of them, and the measles case study implements the first two. The fifth, what is circulating in the host setting, is measured directly. The index does not use it, so that the local measurements can be compared with the index under the reconciliation rule. The data for each quantity follow, and the sources that the case study used are marked “used”. *What is circulating at origin*: WHO’s provisional monthly counts by country (used); the case counts that ministries of health publish, on which the HSOC relied more; subnational shares where available (Mexico’s states and the US wastewater allocation, used); wastewater at the origin where programs exist; and event-based surveillance for pathogens without routine reporting. *Who is coming*: airline segment counts attributed to true origins (used); the organizer’s visitor projections by market (used for LA28); ticketing by country of residence; and the team base camps, which require agreements with the organizer and FIFA or the IOC. *Who is susceptible here*: immunization coverage by school from the state’s annual kindergarten assessment, which the state publishes school by school with measles vaccine coverage and the share of pupils with a permanent medical exemption (128); under agreement, aggregated coverage by ZIP code and age from the state immunization registry; age structure; for vector-borne disease, the vectors present; and for heat and smoke, the housing and occupational conditions that determine exposure (unsheltered residents, outdoor workers) and the ages and medical conditions that determine susceptibility (Section A3). For measles the spatial unit matters. Nonvaccination clusters at a fine scale, and coverage reported for a county or a state can greatly understate the outbreak risk in a cluster (129), so this quantity should be estimated from school-level data and not from district averages. The school data describe children at school entry. They do not describe infants, adults whose vaccination history is unknown, or visitors. *Where they meet*: the venue schedule and capacities, fan zones, hotel occupancy, public transport, the base camps, and in 2028 the Olympic and Paralympic Villages at UCLA (130), a congregate housing and dining setting. These determine the contact between visitors and residents, which could enter the index as a multiplier for each setting on expected introductions, taken from the attack rates in the outbreak literature (131). *What is circulating here*, the quantity that the index does not use: wastewater from the county sewersheds (used, for the comparison), laboratory orders, the syndromic feed, and the exposure notices (offered). *Law and policy* affect these quantities and should be part of the assessment. Requirements for entry change who arrives immune: Saudi Arabia requires the quadrivalent meningococcal vaccine of all Hajj pilgrims, and no major Hajj-related outbreak of meningococcal meningitis has been identified since the vaccine was included in 2001 (8). Requirements for school attendance, and the exemptions they allow, change susceptibility in the host population: California eliminated nonmedical exemptions in 2016, and in the first year the share of kindergartners who entered school not up to date on their vaccinations fell from 7.15% to 4.42%, although medical exemptions and other routes of entry largely replaced the personal belief exemptions and the earlier geographic pattern of vaccine refusal persisted (132). The assessment should therefore record, for each origin and for the host jurisdiction, what is required, which exemptions are allowed, and how the requirements are enforced. Local susceptibility, contact between visitors and residents, and the local data other than wastewater depend on the data-use agreements of the roadmap. The index is designed so that each quantity can be added without changing the others, and the forecast archive scores each version of the index, however incomplete.

### A5. From retrospective case studies to operational use

Table A3 sets out the stages from the retrospective analyses of this paper to operational use through the Olympic and Paralympic Games. For each stage it separates what can be shown about forecast performance and lead time from what can be shown about public health decision-making. The distinction matters because forecast performance is a property of the model, whereas decision-making is a property of the partnership. Decision-making cannot be evaluated without owners who have set their thresholds from their own costs and losses and have agreed to log what they did (Loop L4 of Fig. 1 of the main text). The two near-term applications of the main text are the means of Stages 1 and 2: the weekly measles brief for the county’s acute communicable disease program, and the winter gastrointestinal season compared with the county’s syndromic feed and outbreak reports. The first milestone of Stage 1 is the Super Bowl at SoFi Stadium on 14 February 2027, the region’s next international mass gathering. There the three case studies would first run together in shadow mode: the measles brief through the preceding weeks; the sewershed forecasts compared with the county’s syndromic feed at the winter peak of norovirus; and the two-day venue flag for the stadium and the fan events, which in February would concern air quality and weather, not heat. The event calendar of summer 2027 is the first prospective test of the heat and smoke case study in its own season.

**Table A3.** Staged validation and implementation. Each stage adds what the previous one cannot show; the metrics of a stage are pre-specified before it begins and published afterwards, including failures.

| Stage | When | What it demonstrates | Metrics | Data and partners | Status |
|---|---|---|---|---|---|
| 0. Retrospective analysis | 2026 | forecast skill against persistence; calibration of bands; nominal lead time of each case study; hit, miss, and false-alarm record against illustrative thresholds; where the forecast fails | MALE and coverage by horizon; hits, misses, false alarms; relative value across *C/L*; timeliness of the band against the decision deadline | public data; HSOC wastewater compilation | done for the four threats (measles, heat, smoke, and norovirus), all on real inputs |
| 1. Prospective shadow operation | 2026–27 season; Super Bowl LXI (14 Feb 2027) | forecasts archived before the outcome is known and scored against data as first reported; realized lead time over the first clinical report; timeliness against the owner's deadline; false-alarm burden on readers; the three case studies run together in shadow mode at the Super Bowl | lead time in days; fraction of exposure notices and outbreaks preceded by VERIFY; alerts per week; coverage of the issued bands | LAC DPH acute communicable disease and environmental health programs; county syndromic feed and outbreak reports; HSOC laboratory orders | proposed |
| 2. Operational pilot of one decision per threat | 2027 | thresholds set by the owner from *C/L*; decisions logged as data; what was done differently; the cost of acting on a wrong forecast and of ignoring a right one | alert-to-action fraction; decisions logged; the owner's estimates of *C* and *L*; time saved against the first clinical report; opportunity cost of false alarms | the owners above, the event organizers of the 2027 calendar, the EMS Agency for heat and smoke | proposed |
| 3. Olympic and Paralympic operation under load | 14–30 July and 15–27 August 2028 | the integrated system: products from one core, reconciliation across all threats, the governance spine in operation; pre-registered evaluation including documented failure | all of the above; system availability; divergence between products; decisions taken and their outcomes | all partners; LA28; the IOC | planned |

#### What the analyses are asked, in the frame of the three claims

Each case study of the main text follows one threat through the five layers: from its data through a model family, a comparison with the independent signals available, and an illustrative action band with a proposed owner and lead time, to an archive of scored forecasts. Each is assessed with the same four questions, and Table A4 records what the retrospective analysis can already answer. *Lead time*: the intervals between the first issues at which the band reached VERIFY and ACT and the first clinical signal of the episode (an exposure notice, an observed exceedance at the venue, an outbreak report). They are to be reported as distributions over episodes once a season of prospective operation exists. *Standing-alert cost*: the number of issues per season in VERIFY or ACT after which nothing followed. This is the attention that the brief uses, and it is the quantity that the reconciliation rule is meant to limit. *Timeliness*: whether the band was issued within the owner’s lead time for the decision it informs. *Relative value*: the range of cost–loss ratios over which acting on the flag costs the owner less than both fixed policies, never acting and always acting, computed from the flag’s record of hits, false alarms, and misses (39, 40). This range, and not skill alone, tells an owner whether acting on the band is worthwhile at their own *C/L*. The same record is kept for the flag of the persistence forecast, to which the same rule is applied. A forecast must do better than that flag to add anything to the level already observed. The computation follows the table. All three columns use real inputs.

##### Relative value

Let a flag have *a* hits, *b* false alarms, *c* misses, and *d* quiet cases among *n*, so that the event has base rate *s* = (*a* + *c*)*/n*. Let the owner’s countermeasure cost *C* and avert a loss *L*, with *α* = *C/L*. Per case, and in units of *L*, the owner spends *α*(*a* + *b*)*/n* + *c/n* by acting on the flag, min(*α, s*) under the better of the two fixed policies (always acting when *α < s*, never acting otherwise), and *αs* with a perfect forecast. The relative value of the flag is the share of a perfect forecast’s saving that the flag achieves (40),

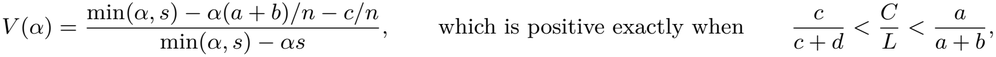

that is, when the cost–loss ratio lies between the frequency of the event when the flag is down and its frequency when the flag is up. *V* is largest at *α* = *s*, where it equals the hit rate minus the false-alarm rate. Outside this range a fixed policy is cheaper: an owner with a cheaper countermeasure should always act, and an owner with a more expensive countermeasure should not act on this flag. Table A4 gives the ranges, which tools/relative_value.py computes from the pipelines’ counts. Four remarks qualify them.

**Table A4.** The three case studies assessed against the three claims of the main text. Entries are what the retrospective analysis can show now; “prospective” marks what requires Stage 1 or later.

|  | Measles importation (monthly) | Heat and smoke at outdoor events (daily) | Norovirus in the sewersheds (weekly) |
|---|---|---|---|
| Owner; decision; lead time | county acute communicable disease program; exposure response, prophylaxis, outreach; 1–3 d | organizer and public safety, health officer advising; staffing, messaging, schedule; 2 d | environmental health, venue operators; inspections, hygiene messaging, staffing; 2 wk |
| Skill against persistence (MALE, decision forecast / persistence; WIS relative to persistence) | 0.47 / 1.95, 0.59 / 2.40, 0.69 / 2.70 at 1, 2, 3 months for the median of the twenty-four models, selected on the targets of 2025 (champion 0.66 at 2 months); relative WIS 0.29; 80% coverage 81 / 80 / 80% | heat: mean absolute error 3.4 / 3.3°F at 2 days for the mean of the twenty-four models that the decision layer uses, selected on the targets before the windows (champion 3.9); relative WIS 1.01; coverage 87%; smoke: MALE 0.199 / 0.215 at 2 days for the mean of the twenty-four models (champion 0.221); relative WIS 0.91; coverage 86% | 0.41 / 0.46 at 2 weeks for the softmax-weighted mixture of the twenty-four models that the decision layer uses, selected on the targets of 2024 (champion 0.42); relative WIS 0.88; coverage 78% |
| Earlier warning: band reached before the first clinical signal? | all-origins index at or above its illustrative VERIFY threshold (2) from February through July and at ACT (6) in March and April, months before the June exposure notices; domestic index in ROUTINE in June; sewershed detections in the same week as the notices, so lead over the first clinical signal in that episode was days at most | heat: 150 of the 252 station-days at or above VERIFY flagged two days ahead and 11 of 59 episodes flagged on their first day, each after a one-day break, against 27 episodes under a Weather Service product issued a median of 2 days before; smoke: none of the 10 location-day exceedances flagged in advance (no event day reached the level); the air district's advisories led the first exceedance by 3 and 2 days, from the fire report and the calendar | 95 of the 117 plant-weeks at or above VERIFY flagged two weeks ahead and, at Hyperion, two of three episodes of two weeks or more flagged on their first week (as by persistence), the three single-week exceedances missed; no plant-week of the Games weeks reached VERIFY |
| Standing-alert cost | six consecutive months in VERIFY or ACT on the all-origins index (two of them in ACT); the domestic index in VERIFY or ACT February through April | heat: 20 flagged station-days in which VERIFY was not reached (179 under the escalation rule), against 162 station-days under a product; smoke: 6 flagged location-days and 0 flagged event days in which the level was not reached; 38 location-days under the escalation rule | 29 flagged plant-weeks in which the level was not reached (97 under the escalation rule), 7 of them at Hyperion; none in the Games weeks |
| Actionable form: band inside the owner's lead time? | monthly issue; weekly issue is the first near-term application | two-day issue matches the schedule decision; the event-hour reading remains to be built | two-week issue matches inspection and staffing |
| Relative value: *C/L* at which acting on the flag costs less than never and always acting | not estimable from seven resolved monthly issues: the realized all-origins index stood at or above VERIFY in every one, so the record has no quiet month (US-origin index: 2 hits, 1 false alarm, 2 misses, 2 quiet months); a curve needs the weekly archive and an event defined on the county's records | heat: two-day flag, 0.14 to 0.88 (at most 0.56 of a perfect forecast's value); escalation rule, 0.01 to 0.58; the Weather Service's products assessed against the same threshold, 0.15 to 0.51 (171 of 252 station-days at 162 standing station-days); smoke: none at two days, the flag having no hit; the advisory counted as VERIFY, below 0.03 (all 10 exceedances at 340 standing location-days) | two-week flag, 0.05 to 0.77 (at most 0.75); escalation rule, 0.006 to 0.54; the event is the exceedance in the sewershed, not an outbreak |
| Against the flag of the persistence forecast, under the same rule at the same horizon | persistence of a cumulative count forecasts no new cases: its index is zero and its flag is the policy of never acting, so the row above is the comparison | heat: persistence's flag, with 174 hits, 39 false alarms, and 78 misses (*C/L* from 0.12 to 0.82, at most 0.63), is the cheaper rule below *C/L* = 0.56 and the forecast's above; persistence flagged the first day of 18 of the 59 episodes, the forecast of 11 of those and of no other; smoke: neither flag has a hit at two days (6 false alarms for the forecast, 10 for persistence) | persistence's flag, with 94 hits, 32 false alarms, and 23 misses (0.05 to 0.75, at most 0.73); the forecast's flag is the cheaper at every *C/L*, by one hit and three false alarms; each flagged the first week of the same 14 of 28 episodes |
| Decision changed | prospective (Stage 2) | prospective | prospective |

First, the event in each computation is the exceedance of the band’s own threshold by the measured series: a station’s heat index, a grid cell’s AQI, a plant’s concentration. For heat and smoke, that is the event on which the owner acts. For norovirus it is not: the range is the value of forecasting the sewershed concentration, and its value for outbreak response cannot be computed until the forecasts are linked with the county’s outbreak reports (Section A4). For measles the record does not support the computation at all. Of the monthly issues of 2026, seven have a realized value, and the realized all-origins index was at or above its VERIFY threshold in every one of them. The record therefore has no quiet month, and no false-alarm rate can be computed (the issued band agreed in six months and was too low in January). For the US-origin index the record is two hits, one false alarm, two misses, and two quiet months.

Second, the escalation rule is a second operating point of the same probabilistic forecast. The point forecast raises a flag when the chance of exceedance is about one half, and the upper bound of the 80% interval raises one when the chance is about one in ten, so the second rule serves owners with cheaper countermeasures. For norovirus (base rate 0.21) the two-week flag has value for *C/L* between 0.05 and 0.77 (at most 0.75 of a perfect forecast’s value) and the escalation rule for *C/L* between 0.006 and 0.54 (at most 0.76). The escalation rule is the cheaper of the two below *C/L* = 0.23. For heat (base rate 0.29) the ranges are 0.14 to 0.88 (at most 0.56) and 0.01 to 0.58 (at most 0.70), and the two rules cost the same at 0.38. A hygiene message or a notice to venue operators is at the low end of these ranges, and an inspection round or a schedule change is at the high end.

Third, value relative to the fixed policies is not value relative to persistence. The persistence forecast predicts for day or week *t* + *h* the value observed at the issue time *t*. The pipelines apply the same rules to it and score it against the same outcomes, and a forecast must do better than its flag to add anything to the level already observed. Consider two flags on the same cases, the second raised more often and with fewer misses. They cost the same at *α*^*\**^ = (*c*_1_ − *c*_2_)*/*[(*a*_2_ + *b*_2_) − (*a*_1_ + *b*_1_)]; the second is the cheaper rule below *α*^*\**^ and the first above it. A flag that is raised no more often than another and misses no more often is the cheaper at every *α*. For norovirus the forecast’s flag is the cheaper of the two at every cost–loss ratio, but by a small margin. The persistence flag has 94 hits, 32 false alarms, and 23 misses (value for *C/L* between 0.05 and 0.75, at most 0.73). The forecast’s flag has one more hit and three fewer false alarms, and under the escalation rule one more hit and 17 fewer false alarms. The forecast’s gain of 11% in error therefore makes little difference to decisions, and most of the value of the two-week flag comes from a level that persists relative to a trailing threshold. For heat neither flag is the cheaper at every ratio. The persistence flag has 174 hits, 39 false alarms, and 78 misses (0.12 to 0.82, at most 0.63), against the forecast’s 150, 20, and 102. The forecast is thus right more often when it raises a flag (88% against 82% of flagged station-days), and it misses more. Among the two flags and their escalation rules, the cheapest is the escalation rule of persistence for *C/L* below 0.07, the forecast’s escalation rule from there to 0.34, the persistence flag from there to 0.56, and the forecast’s flag above that. The forecast therefore adds value over persistence for an owner with a cheap countermeasure who acts on its upper bound and for an owner with an expensive one, and it adds none in between. For smoke neither flag has a hit at two days (the forecast raised 6 false alarms and persistence 10). One day ahead, each flagged 2 of the 10 exceedances, the forecast with 3 false alarms and persistence with 8 (value for *C/L* up to 0.40 and 0.20, each at most 0.20). For measles there is nothing to compare: the persistence forecast of a cumulative count predicts no new cases, so its index is zero and its flag is the policy of never acting. In neither case study did the forecast flag an onset that persistence did not flag. Of the 59 heat episodes, 39 began after two days below the threshold. The forecast flagged the first day of none of them, whereas a Weather Service product was in effect on the first day of 22. The 11 first days that the forecast did flag were all among the 18 episodes that resumed a hot spell after a one-day break, and persistence flags every one of those by construction. Of the 28 norovirus episodes across the plants, the forecast flagged the first week of 14, the same 14 that persistence flagged, and six of them were rises already under way when the analysis period began. Both flags therefore gain their value after the onset. The stress tests of Section A9 reach the same finding, and this is that finding in the record of 2026: a lead over an onset has to come from the data layer, from a signal that changes before the series does.

Fourth, the agencies’ products are assessed here against thresholds for which they were not issued. The Weather Service issues its heat products for forecast zones and on its own criteria, not for a heat index of 90°F at a station. Part of their 162 standing station-days and 81 misses is therefore a difference of definition, and their range (0.15 to 0.51, at most 0.42) understates their value. The station-day record also does not show their advantage at the onset: a product was in effect on the first day of 27 episodes. For smoke the two-day flag has no hit, so at no cost–loss ratio is acting on it worth more than never acting. The air district’s advisories, counted as VERIFY on every location-day they covered, have value for *C/L* below 0.03 (at most 0.85). They are worth acting on for countermeasures that cost less than about 3% of the loss they avert, such as a mask or an advisory for sensitive groups, and not for a schedule change. These are the organizer’s two thresholds of the main text, expressed in numbers.

#### What the analyses implement and what remains proposed

The architecture of the main text is a design, and the retrospective analyses implement part of it. Table A5 separates the two, because the distinction determines what the results show. The analyses evaluate forecasts of single series and compare them, after the fact, with independent signals. They do not evaluate the integrated system, in which the signals are aligned, reconciled under an agreed rule, and delivered to an owner who acts.

##### The status of the data

The analyses of Sections A6 to A8 use no individual-level data. Their inputs are public aggregates and environmental measurements: airline passenger counts by segment, case counts by country and state, wastewater concentrations by treatment plant, weather observations by station, and gridded air quality. The HSOC compilation gathers the measles wastewater results that CDC and Verily publish plant by plant, and it is available on request. The exposure notices are those that the Los Angeles County Department of Public Health issued to the public, with the dates given in the HSOC’s public situation reports (data/external/la_measles_events_2026.csv). The prospective stages are different. The county’s syndromic feed and outbreak records are patient-level or outbreak-level data, and their use would require the data-use agreements and the privacy review described under governance (Section A3).

#### Counterfactual simulation for causal impact

Whether an alert changed a decision for the better is a comparison with what would have happened otherwise. This comparison needs care, because acting on a wrong forecast, or drawing the wrong lesson from a right one, has a cost. Two things reduce the risk of doing so. The first is to bring the uncertainty to the point of decision, so that a band conveys no more precision than the forecast has; the intervals, their audited coverage, and the action bands of Sections A1 and A3 serve that purpose. The second is the distinction between predicting what will happen and predicting what would happen under a stated course of action, which van Geloven and colleagues set out for clinical prediction models (133). A prediction model fitted to a record answers the question that the record poses: *what is Los Angeles County’s risk of a measles outbreak, given that it may take a countermeasure?* It gives the risk under the practice of the record, and it may use any variable that predicts, whether an exposure, a confounder, or a collider (134). A decision poses a different question: *what is the county’s risk of an outbreak if it does not take the countermeasure?* That is the probability *p* of the cost–loss comparison of Section A4, in which not acting costs *L* with probability *p*, and it is a counterfactual quantity. A record of actions gives it only under causal assumptions. The reasons for which a countermeasure was taken (the confounders) must be measured and included, and colliders must be left out, so that, given the confounders, the countermeasure can be treated as if it had been assigned at random (133, 134). Where the countermeasure works, the risk under practice is lower than the risk without the countermeasure. If the first is mistaken for the second, too little action follows, and a prediction that changes what is done makes itself wrong (133).

**Table A5.** What the retrospective analyses of the main text implement and what remains proposed architecture, by element of Figs. 1 and 2 of the main text.

| Element | Implemented in the retrospective analyses | Proposed, not yet implemented |
|---|---|---|
| Data inputs | airline segment counts; WHO monthly measles counts; the HSOC compilation of US measles wastewater samples; hourly airport weather observations and the Weather Service's heat products; AirNow PM<sub>2.5</sub> grids and the dates of the air district's advisories; the state's norovirus wastewater data; all public or compiled by the HSOC | mobile-device and ticketing counts; immunization coverage; laboratory orders; the county's syndromic feed, dated exposure notices, and outbreak reports; emergency-department and EMS demand; fire reports and the satellite smoke product; origin wastewater and event-based surveillance |
| Model families | one forecasting scheme of twenty-four statistical models and their combinations, applied to each series; the attribution of air passengers to true origins; the allocation of the US measles forecast to states by wastewater detections | the six model families of Section A1 as such (population and mobility, spatiotemporal, mechanistic transmission, exposure and health impact, healthcare demand, and anomaly detection and nowcasting) and the couplings between them |
| Global-to-local index | the first two quantities, origin incidence and attributed arrivals, for measles | local susceptibility and contact between visitors and residents; the index for other imported infections; calibration of the index to the probability of an event (Section A4) |
| Integration | independent signals compared with the forecasts after the fact: the Los Angeles County sewersheds and the exposure notices beside the measles index; the Weather Service's products and the air district's advisories beside the heat and smoke forecasts; the joint heat and smoke flag as a union rule | alignment in time and space; comparison as of the issue time; the reconciliation rule in operation, on streams that share no inputs (wastewater, syndromic feed, outbreak reports); uncertainty propagated through fusion |
| Decision support | illustrative ROUTINE, VERIFY, and ACT bands; the record of hits, misses, and false alarms against them; relative value against the fixed policies (Table A4) | owners who have agreed to the rows of Fig. 2*C* of the main text; thresholds set by those owners from their costs and losses; the admission rule applied with them; decisions logged (Loop L4) |
| Products and feedback | a scored forecast archive (Loop L2) | the dashboard, situation report, advisory, and public lanes; Loops L1, L3, and L4 |
| Governance | none required: the inputs are public or were compiled by the HSOC under its own agreements | data-use agreements; privacy and re-identification review; equity review; latency standards |

Two consequences follow for the stages of Table A3. In the retrospective analysis and in shadow operation, the two questions have the same answer, because no one acts on the forecasts. The outcomes are those of existing practice, and the calibration of Section A4 estimates the risk that an added countermeasure would reduce. From the operational pilot onward the answers differ. An episode that an ACT brief averts is recorded as a false alarm. A forecast that learns from that record moves toward the risk under the new practice. And the number of days by which a step was brought forward does not show what the step averted. The log of Loop L4 is kept for this reason: it holds each action with its time, its reason, and the signals that were visible when it was taken, and these are the confounders of the comparison.

Counterfactual simulation addresses both the risk without a countermeasure and the effect of taking one (135, 136). A model of the process is built from the available data and checked against the course that was observed. It is then run many times under each strategy of interest (no countermeasure, the countermeasure as logged, the same step two days earlier, a different step), and its stochastic variation gives an interval for each. The effect of a strategy is the difference between its course and the natural course, or between two strategies. The architecture has a place for this. The transmission family produces counterfactual scenarios, the integration layer compares scenarios, and the decision layer reports the effect of countermeasures (Fig. 1 of the main text). The last question of the decision layer, which action changes the trajectory, is answered by a set of such scenarios with their assumptions stated. The scenario hubs have produced comparisons of this kind on an operational schedule (89). For the measles brief, the model would include introductions at the rate that the index gives, immunity where visitors and residents meet, and the timing of notices and prophylaxis. Run with and without the steps that an ACT brief started, it gives the cases averted, with an interval. This is the averted loss *L* − *L*^*′*^ of Section A4, and it is what the third claim asks for. No such model is built here. Its assumptions cannot be tested on the data (133), and no randomized comparison is possible for a Games, so a simulation fitted to the logged season is the best evaluation available (136).

### A6. Measles case study: data, methods, and sensitivity

This section documents the pipeline that produces Fig. 3 of the main text. The code writes the numbers of the measles section of the main text and of this section into tex/numbers.tex and tex/tab_*.tex. The exceptions, typed by hand, are the skill and trailing-window sensitivity figures noted below and the descriptive counts in the paragraphs on data handling. Panel (a) of Fig. 3 of the main text is a vector drawing of the all-origins index by month, with its US-origin part shown within it, set in the same type as the map beside it. Every value drawn in it is one of those macros. The sewershed strip marks the detection dates only, and every sample is shown in Fig. A2c. The four pipelines (WC26, AQI26, HEAT26, and NORO26_Retrospective) are in one repository, https://github.com/andrewjholbrook/PHIA (63). Each pipeline has four folders (data, code, figures, tex), and every adjustable assumption is in its code/config.yaml with a comment that gives its source. One command at the top of the repository, bash run_all.sh, rebuilds the four pipelines from the raw inputs and computes the relative values of Section A5 from their records. It takes two to three hours on two cores, more than half of it for the stress tests of Section A9, and under an hour for the measles pipeline alone. A second mode recomputes everything that follows the forecast archives in minutes. The paper reads copies of the files that the repository writes, and a check confirms that no number or figure in the paper differs from them.

**Table A6.** Inputs to the measles case study. data/raw/MANIFEST.json records URL, license, size, SHA-256, and download date of every raw file; data/PROVENANCE.md lists every derived file with the script that wrote it.

| File (data/raw/) | Content and use | Access |
|---|---|---|
| BTS T-100 Segment, All Carriers (44) | Passengers on every non-stop segment with a US endpoint, by carrier, aircraft type, and month, January–June 2026. Flows into the seven airports, the US part of the network, upstream traffic into US gateways. | manual query (settings in data/README.md) |
| WHO provisional monthly measles data (45) | Suspected, clinical, epi-linked, lab-confirmed, and total measles cases per country-month, 2012-01 to 2026-09, release of September 2026. Forecast targets. | manual download |
| OpenFlights airports and routes | Names and coordinates; the 2014 route topology with one row per carrier and route. Foreign–foreign network legs and upstream traffic into foreign gateways. | scripted (GitHub mirror) |
| OurAirports | ISO 3166-2 region of each airport (state / province); coordinates for airports absent from OpenFlights. | scripted |
| World Bank WDI | Population (2024) and GDP (2023) per country: incidence denominators, gravity model. | scripted |
| HSOC measles wastewater compilation (42) | Every US measles wastewater sample from CDC's measles wastewater dataset (137) and Verily's public plant pages (138), 1 January to 2 August 2026: plant, state, county, sewershed population, collection date, concentration, limit of detection (CDC). 33,913 samples at 699 sampling sites in 50 states, with the samples that both sources hold counted once (below). State allocation of the US forecast and the Los Angeles County signal. | provided by HSOC; available on request |
| JHU CSSE FIPS lookup | State and territory populations (Census 2019) and county centroids. Denominators of the state allocation; coordinates for CDC plants, which are published by county only. | scripted |
| data/external/ | Hand-curated tables with a source column per row: US and Mexican state case counts (two snapshots), Taiwan covariates. | in repository |

#### Data

##### T-100 handling

The download contains the year 2026, months 1–6. Rows with zero passengers are dropped. Foreign carriers report with a lag: Air Canada, Copa, Emirates, Air India, French bee, and nine smaller foreign carriers have no June rows. A carrier is treated as foreign when under 5% of its passengers are on US-domestic segments. For a foreign carrier whose reporting stops in April or May, the missing months up to June are imputed segment by segment with the mean of the last two reported months of that carrier and segment (1.26 million passengers, 0.24% of the file, flagged imputed). US carriers are never imputed. Spirit Airlines, the largest carrier without June rows, ceased operations on 2 May 2026, so its absence is real. After imputation, 295 origin airports have non-stop service into the seven airports over the half year (113 abroad, in 52 countries), with 31.6 million inbound passengers.

##### WHO handling

A country-month exists in the file only once it has been reported. The last usable month is the last one reported by at least 60% (config) of the median number of countries that reported in the preceding twelve months. That month is July 2026 (133 countries; August has 58 and is dropped). Within a country’s span from January 2023 to its last report, months without a row are set to zero cases and flagged (1,464 country-months across 97 countries, almost all of them small countries). The workbook is a single release, so forecasts are scored against the counts as revised by September 2026 and not as first reported. Our earlier analysis of the daily HSOC situation reports scored forecasts against the counts as first reported, which is the stricter test, and it should be repeated here once monthly releases are archived. The series that enter the forecasting engine are cumulative counts from January 2023 (189 countries with at least seven months).

##### The Verily rows and their attribution

Verily’s plant pages state that their data are generated by the WastewaterSCAN program and license their content under CC BY-NC 4.0 (138). The program asks that any use of its data include the following attribution and cite the data article of Boehm et al. (139, 140): “These data were collected as part of the WastewaterSCAN / SCAN project, a partnership between Stanford University, Emory University, and Verily funded philanthropically through a gift to Stanford University.”

##### Wastewater handling and the allocation of the US forecast to states

The CDC rows give concentrations per liter of wastewater, and the Verily rows give them per gram of solids. The compilation also held 3,022 CDC rows per gram of solids, at 131 sites and dated 1 January to 1 March 2026. Each of them has the state, date, and concentration of a Verily row, so the two sources held the same WastewaterSCAN samples. Script 03b removes the CDC copies, so that each sample is counted once. The 33,913 samples that remain come from 582 sites in CDC’s dataset and 148 plants on Verily’s pages. Of the CDC sites, 31 had held WastewaterSCAN rows and are therefore plants that both programs sample, which leaves 699 distinct sites. A CDC sample is a detection when its concentration reaches the reported limit of detection (most CDC laboratories substitute half the limit for non-detects). The Verily rows have no limit and report zero for non-detects, so a Verily sample is a detection when its concentration is positive. In all, 475 of 33,913 samples are detections (1.4%). The national forecast for the United States is divided among the states by these detections, and the division is recomputed at every issue month from the samples available at the time (script 03b). The samples of the Los Angeles County plants take no part in the division, because those plants supply the local signal with which the index is compared. For issue month *m* and state *s*, with *n*_*s*_ samples and *d*_*s*_ detections collected in the 60 days to the end of *m, p*_0_ the pooled national detection rate over the same days, and *P*_*s*_ the state population,

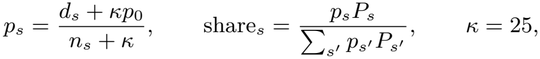

so a state without monitoring is assigned the national rate, a heavily sampled state with no detections approaches zero, and an airport in state *s* is assigned the incidence forecast 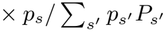. The detection rate is a relative measure: detection depends on cases per sewershed resident, on sampling frequency, and on assay sensitivity. For this reason the rate is shrunk, and the case-count shares described below are kept as a sensitivity analysis. At the World Cup issue (end of May) 14% of Utah’s samples were detections against 1.1% nationally, which gives Utah 24% of the US forecast, close to the 24% of national cases that the situation reports attributed to it in mid-June. California, with 1.3% of samples positive (Sacramento and Merced) and a large population, receives 26% (Table A7, Fig. A2). The Los Angeles County sewersheds (4 plants, 291 samples) are the local signal of Fig. 3*a* of the main text, with detections on 4 January, 8 April, 21 June, 22 June and on no other day. Because their samples are left out of the division of the US forecast among the states, the index and the local signal use no data in common.

**Table A7.** The wastewater state allocation at the World Cup issue month (samples of April–May, shrunk detection rate, share of the US forecast) next to the hand-curated mid-June case-count shares, and at the latest issue month. Shares are of the national forecast; states listed are the eight largest at the World Cup issue plus every state in the case-count snapshot. The samples of the Los Angeles County plants are not counted.

|  | wastewater, issue 2026-05 |  |  |  | cases | wastewater, issue 2026-07 |  |  |
| State | samples | detections | rate (%) | share (%) | share (%) | samples | detections | share (%) |
|---|---|---|---|---|---|---|---|---|
| California | 1809 | 23 | 1.3 | 25.8 | – | 1872 | 15 | 15.4 |
| Utah | 454 | 69 | 14.5 | 23.8 | 23.6 | 419 | 33 | 11.7 |
| New York | 415 | 2 | 0.5 | 5.2 | – | 388 | 2 | 5.0 |
| Arizona | 0 | 0 | 1.1 | 4.1 | – | 0 | 0 | 2.8 |
| Florida | 350 | 1 | 0.3 | 3.7 | 6.8 | 309 | 1 | 3.8 |
| Idaho | 126 | 5 | 3.5 | 3.2 | – | 110 | 0 | 0.1 |
| Virginia | 198 | 1 | 0.6 | 2.5 | 6.2 | 299 | 0 | 0.3 |
| South Carolina | 235 | 2 | 0.9 | 2.3 | – | 155 | 0 | 0.3 |
| Texas | 727 | 0 | 0.0 | 0.5 | 8.8 | 640 | 4 | 8.9 |
| Pennsylvania | 544 | 1 | 0.2 | 1.5 | 3.2 | 484 | 4 | 5.1 |
| United States | 9998 | 109 | 1.1 | 100 | 100 | 9169 | 73 | 100 |

##### Subnational snapshots

Mexico’s national forecast is divided among its states with the shares in data/external/subnational_measles_shares.csv (Jalisco and Mexico City from Mexico’s daily report of 15 June as printed in the HSOC situation report; the rest of the country receives the remaining share and population). The same file holds the US case-count snapshots that the index used before the wastewater data were available (mid-June: CDC national count of 11 June, with Pennsylvania, Virginia, Utah, Texas, and Florida as printed in the situation reports of 16–24 June; late summer: CIDRAP summary of CDC data). These are now the state_shares sensitivity analysis of Table A13. Territories without a WHO series (Puerto Rico, Guam, Hong Kong, French Polynesia, …) are assigned the incidence of the reporting state (config territory_parent). Taiwan and twelve small territories have no series and are excluded from the index (63,000 World Cup passengers, listed in summary_numbers.json).

#### Forecasting scheme

The scheme is the one used throughout PHIA, here applied to monthly steps (code/forecast_engine.py in the repository; the pipelines of Sections A7 and A8 run the same scheme on daily and weekly levels, level_engine.py). Its third version, used throughout this paper, issues twenty-four models in four families for every series, horizon *h* ∈ {1, 2, 3}, and issue date. The set was chosen to include the benchmarks that the forecasting literature expects of any new method (61, 141): the naive baselines, the classical statistical models fitted by maximum likelihood, and the gradient-boosting learners that won the most recent M competition (142), in addition to the transparent extrapolators of the first two versions. The models forecast the cumulative count *y*_*t*+*h*_ from the history *y*_0_, …, *y*_*t*_, at every issue month *t* from the sixth month of each series.

*Family B, baselines* (61): M1 persistence (no new cases); M15 seasonal naive, the increments of the same calendar months one year earlier; M16 seasonal mean, their mean over the earlier years; M17 the mean monthly increment of the whole history, continued (the drift method). *Family T, transparent extrapolators*: M2 last month’s increment continued; M3/M4 ordinary least squares slope over the short (3) and long (6) month window; M5/M6 Poisson regression of the monthly rate on time over the same windows (slope clipped to *±*1.1 per month); M7 the long exponential damped by *ϕ*^*k*^, *ϕ* = 0.85; M8 a quadratic over the long window; M9 the blend 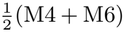; M10 the median of M1–M9. *Family S, classical statistical models*, fitted by maximum likelihood at every issue on the log monthly rates *u*_*j*_ = log(1 + *r*_*j*_) with statsmodels (143), the forecast rates summed into the increment: M18–M20 exponential smoothing in the state-space form (144), simple (ETS(A,N,N)), Holt’s linear trend (A,A,N) and damped Holt (A,A_*d*_,N) with the damping estimated; M21 ARIMA, with the order chosen by AICc over *p, q* ∈ {0, 1} and *d* ∈ {0, 1} (145), re-selected every six issues and refitted at every issue; M22 the Theta method (146). They are issued once eight monthly rates exist (M10 before). *Family L, pooled learners*, trained on the pooled resolved forecasts of all countries (features: relative last-month, short- and long-window rates, their log ratio, log level, horizon, series length; target: log ratio of the realized increment to the short-linear increment): M11 ridge, M12 random forest, M13 gradient boosting, M14 *k*-nearest neighbors, M23 LightGBM (147), M24 extra-trees. No model may project a decrease or an increment above six times the largest monthly increment ever observed times *h*.

**Fig. A2.**
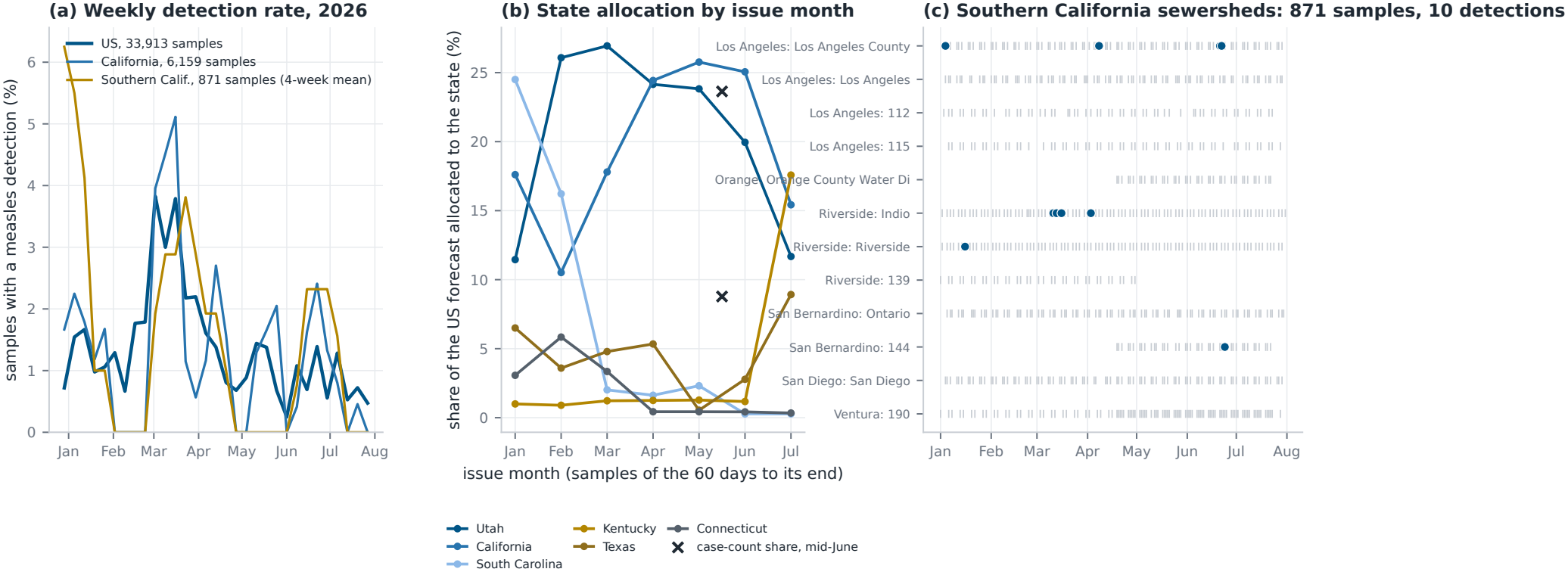
The wastewater signal. (*a*) Weekly share of samples with a measles detection, United States, California, and Southern California. (*b*) The share of the US forecast allocated to the largest states, by issue month; crosses are the mid-June case-count shares. (*c*) Every Southern California sewershed sample (ticks) and detection (dots), January–July 2026.

Errors are scored on the increment,

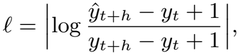

because the cumulative level depends on the arbitrary start month, and the importation index uses the increment. This is the only change to the scheme. At each (country, *h, t*) the champion is the model with the smallest mean *ℓ* over its last *k* = 20 forecasts whose target month is *≤ t* (M4 until one has resolved). The same trailing scores are used to form the inverse-squared-error, softmax, and top-three mixtures, the median, the equal-weight mean of all twenty-four, and Comb, the mean of the three exponential smoothing models, which is the benchmark of the M4 competition (141). The oracle is the best single model in hindsight. Intervals are conformal: the 0.5 and 0.8 quantiles of the model’s own resolved *ℓ* at that country and horizon are applied multiplicatively to the increment, which gives 50% and 80% intervals. (The errors are pooled across the transparent models before three own errors exist, and a default half-width of 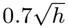 is used before six pooled ones exist.) The adaptive version moves the nominal level of the 80% interval by *γ* = 0.15 after each miss or hit (148). Skill is scored by the mean absolute log error of the increment and, following the forecasting hubs (103, 149, 150), by the weighted interval score (WIS) on the log increment, computed from the median and the two intervals (62) and reported relative to persistence, together with coverage at both levels.

The forecast that the importation index uses is chosen out of sample, as in the other pipelines. The candidates are the champion, the four mixtures and means, the median, and persistence, and the one chosen has the lowest mean *ℓ* at the two-month horizon over the targets of 2025-01 to 2025-12, before any 2026 target is seen. The choice was the median of the twenty-four models (0.589, ahead of the error-weighted mixture of the twenty-four models (0.630), the softmax-weighted mixture of the twenty-four models (0.634), the mean of the three best models (0.635), the mean of the twenty-four models (0.651), the champion of the twenty-four models (0.662) and persistence (2.398); 6,458 forecasts). Table A8 and Fig. A3 summarize 6,647 resolved forecasts per model and horizon over the whole record. The decision forecast’s mean *ℓ* is 0.47, 0.59, and 0.69 at one, two, and three months, against 1.95, 2.40, and 2.70 for persistence and 0.50, 0.66, and 0.79 for the champion. Its WIS is 0.29 of that of persistence at two months, and its 80% intervals cover 81, 80, and 80% of outcomes. The best single model at two months is M2 last-rate linear (0.58). The champion was a learner in 18% of the country-months at that horizon, a classical model in 11%, an extrapolator in 33%, and a baseline in 39%. The end-of-May forecast for June–July 2026 is compared with the WHO counts in Fig. A3c. The 80% interval covers 74% of 133 countries (adaptive 75%). The two forecasts that were too high and that matter for Los Angeles are those for Guatemala and Mexico, whose epidemics peaked in April–May.

**Table A8.**
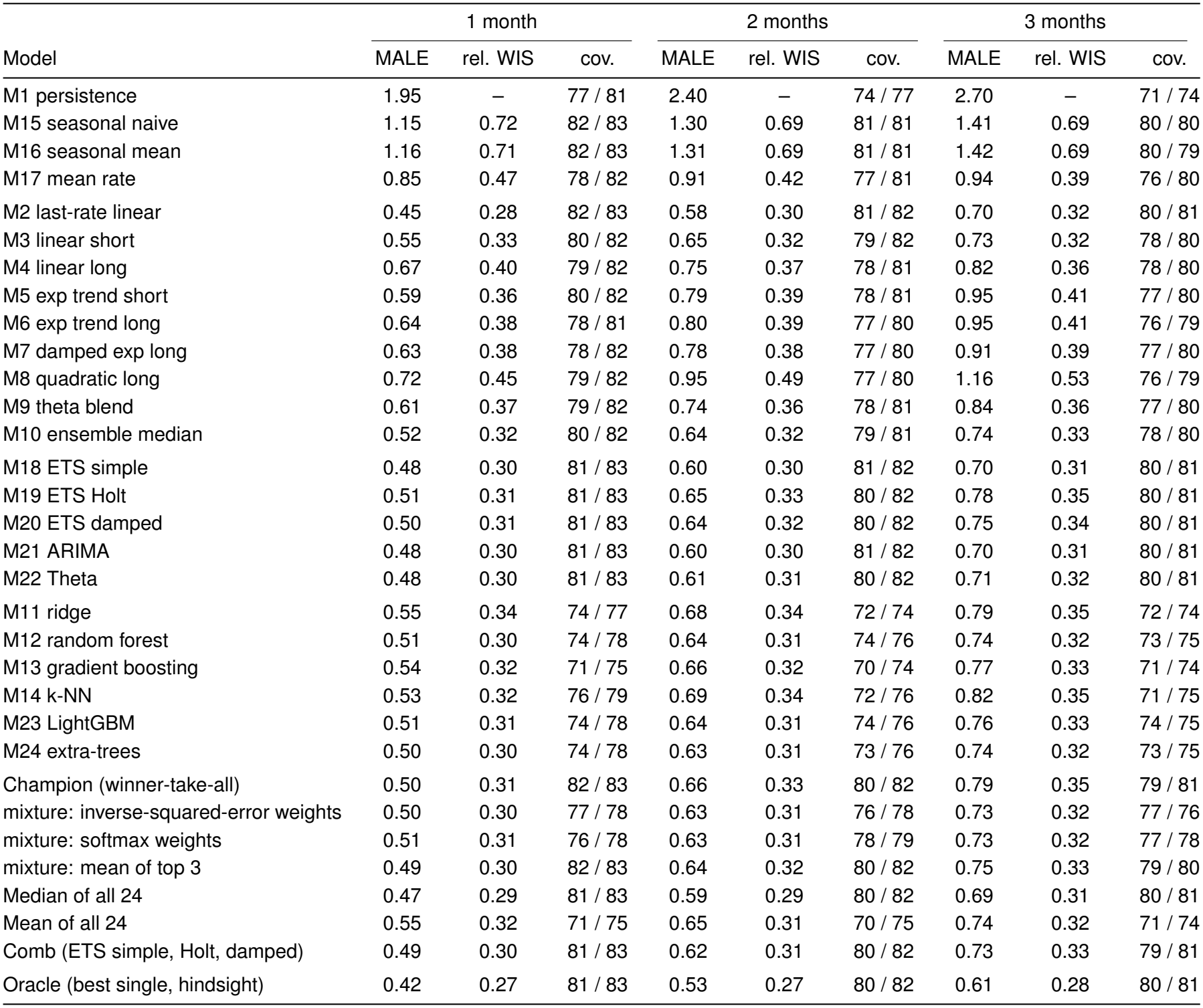
Skill by model and horizon over all resolved forecasts, 189 countries, issue months from 2023-06 to 2026-06, the models grouped by family (baselines, extrapolators, classical models, learners) and the combinations below. MALE: mean absolute log error of the *h*-month increment; rel. WIS: the weighted interval score on the log increment relative to persistence’s (below one is better); cov.: coverage of the 80% interval, static / adaptive, in percent.

#### Air-mobility network and effective distance

The edge weight *W*_*ij*_ is the number of passengers per period on the non-stop segment *i → j*. For US airports every segment is in T-100 (domestic and international, 14,746 segments in June). For foreign airports T-100 covers only the US-bound segments, so the remaining legs come from the OpenFlights route table. The number of carriers on a route is converted to passengers with the airport’s own ratio of passengers per carrier-route, observed on its T-100 routes, or with the global median (2,886 per month) when the airport has no US service (29,916 segments). Only the shares of an airport’s departures matter for what follows, so the absolute scale of the OpenFlights legs matters only where an airport has both kinds of segment. The transition probabilities *P*_*ij*_ = *W*_*ij*_*/* ∑_*k*_ *W*_*ik*_ define the edge length *D*_*ij*_ = 1 − ln *P*_*ij*_. The effective distance *d*_eff_(*i*) is the length of the shortest *D*-path from *i* to a super-node that merges the seven destination airports (29), and the path itself is the most probable route. The network has 3,663 origins.

##### One-stop attribution

T-100 counts a passenger on each segment flown, so a passenger who flies Dhaka–Doha–Los Angeles appears as a passenger from Doha. For each gateway *g* with *F*_*gS*_ passengers into the destination set, a share *c*_*g*_ is treated as connecting and is redistributed to the airports upstream of *g* in proportion to their traffic into *g* (T-100 passengers into a US gateway, excluding the seven destinations; OpenFlights carrier counts into a foreign gateway, excluding US origins). The remainder, (1 − *c*_*g*_)*F*_*gS*_, stays with *g*. The shares are assumptions (Table A9): 0.30 by default, higher for connecting hubs (Doha 0.85, Dubai 0.80, Atlanta 0.60, Dallas 0.55, Denver 0.40), and lower for airports where most passengers begin or end their journeys (Las Vegas 0.10, Honolulu 0.10, San Francisco 0.20). Totals are conserved exactly: 208 non-stop origins in June become 1,857 attributed origins with at least one passenger. Halving all shares or multiplying them by 1.5 changes the World Cup index by +4% and −4% (Table A13).

**Fig. A3.**
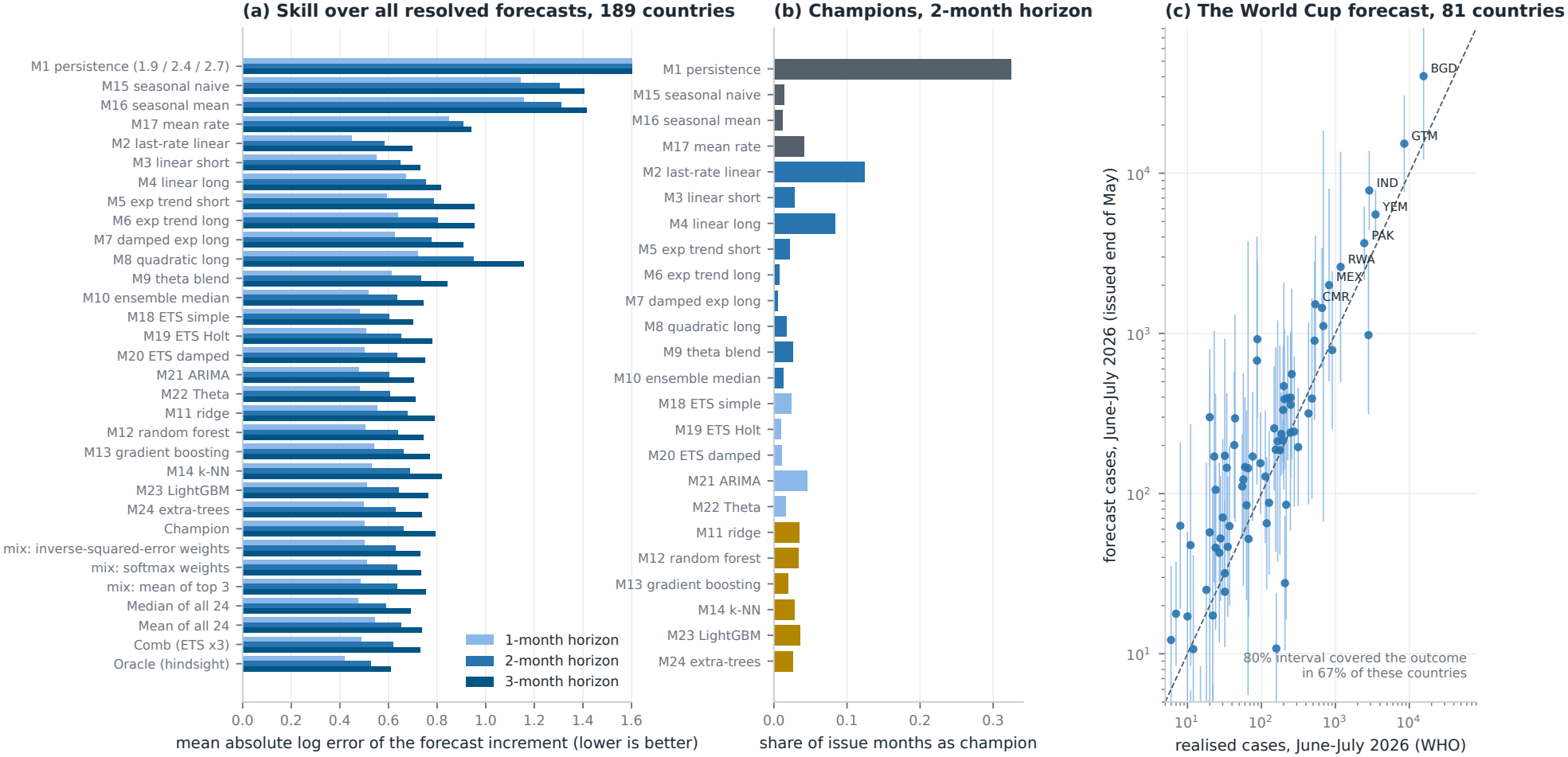
(*a*) Skill by model and combination; persistence is off the scale at 1.95 / 2.40 / 2.70. (*b*) Share of issue months at which each model was champion at the two-month horizon (gray: baselines; blue: extrapolators; light blue: classical models; gold: pooled learners). (*c*) Forecast against realized June–July 2026 cases for the forecast issued with data through May 2026, countries with at least ten cases either way, with 80% intervals.

**Table A9.**
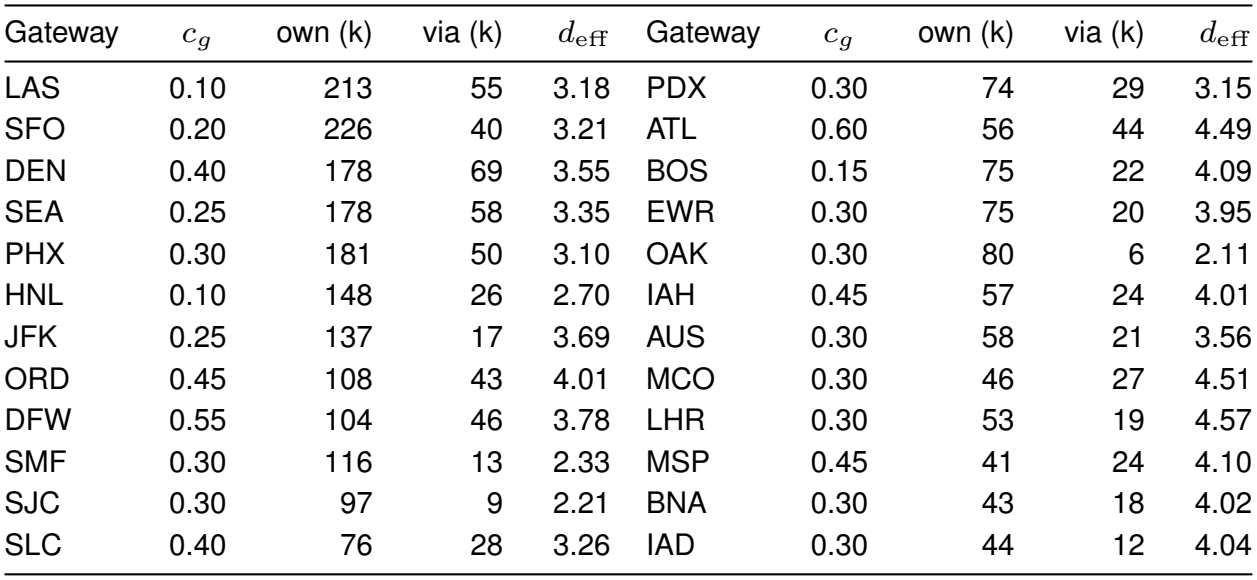
Assumed connecting share *c*_*g*_, own-origin and connection-attributed passengers (thousands, June 2026) and effective distance for the twenty-four largest gateways.

#### Scenarios

##### World Cup 2026

The flows are the T-100 passengers of June 2026 (the tournament ran from 11 June to 19 July, and T-100 for July was not yet published), scaled from 30 days to the 39 tournament days: 7.50 million attributed arrivals, 192,000 per day. The forecast is the decision forecast (the median of the twenty-four models) issued with data through May 2026 for the two-month increment of June–July, divided by two to give a monthly rate. Countries whose last report is earlier than May use their latest issue and are flagged stale_months.

##### LA28

No observation exists for 2028, so the scenario is the June 2026 network grown by 2% a year for two years, scaled to a 31-day travel window (the Olympic Games, 14–30 July 2028, plus one week before and after), plus an uplift for Games visitors. The Paralympic window is treated in the next paragraph. The LAEDC study commissioned by LA28 estimates that the Games will draw about two million visitors (46). That figure covers the Olympic and Paralympic Games together, and the scenario assigns all of it to the Olympic window (the alternative, in which it is split between the two Games, is given with the Paralympic window below). Of these visitors, 40% are taken as international (Paris 2024 counted 53% of its overnight visitors as foreign, Rio 2016 about a third). International visitors are divided among countries by a gravity model (151)

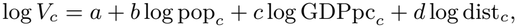

fitted by least squares to the twelve historic Los Angeles markets published by the Los Angeles Tourism & Convention Board (152), with distance measured from the country’s main gateway to LAX (Table A10). The fit to routine tourism gives *d ≈* −2.

Evaluated with distances to Paris, that fit places 99% of Paris 2024’s reported visitors in Germany and the United Kingdom, whereas the reported mix (153) is led by the United States (Table A10, right). Calibrating *d* to that mix, with *b* and *c* fixed, gives −0.2. The reported list omits France’s neighbors, so the true value lies between the two estimates, and the scenario uses *d* = −1, the central value of the tourism-demand literature, with both extremes reported as sensitivity analyses (Table A13). Country totals are multiplied by an air share (1.0 by default; Mexico 0.6 and Canada 0.9, since some of their visitors arrive by road) and divided among the country’s origin airports in proportion to their World Cup attributed flows (a country without such flows is assigned to its largest airport). Domestic visitors (1.2 million, 55% by air) are divided among US origins in proportion to their World Cup flows. The uplift, 1.43 million air arrivals, is added to every segment of each origin’s most probable path in the baseline network, and effective distances are recomputed. The result is 7.64 million arrivals over 31 days, 246,000 per day. International origins grow by a median factor of 1.73 per day and domestic origins by 1.18, and effective distances shorten by a median of 0.30 (international 0.45). No model forecasts two years ahead, so the scenario applies the *measles incidence of 2026* to the flows of 2028. In the event-window view it uses the same decision forecast as for the World Cup (issued with data through May 2026, two-month horizon) and the mid-June state shares, so that the LA28 and World Cup columns of Table A11 differ only in the flows. In the time-series view it uses the 2026 forecast of the same calendar month (June 2028 uses the forecast issued with data through May 2026, July 2028 the one issued through June, and August 2028 the one issued through July). The third set of rows in importation_landscape.csv (la28_latest) applies the latest forecast (data through July 2026) and the late-summer state shares instead, and it is reported as a sensitivity analysis (Table A13).

**Table A10.** Left: gravity model fitted to the historic Los Angeles markets (Mexico, Canada, United Kingdom, France, Australia, Germany, South Korea, China, Japan, Sweden, Denmark, Norway; the published Scandinavian figure is divided among the last three). Right: shares of the six countries whose Paris 2024 visitor numbers were reported, observed, and under the two fitted distance elasticities with distances to Paris.

| Term | estimate | s.e. | *p* | Country | observed share | LA fit (*d* ≈ −2) | calibrated (*d* ≈ −0.2) |
|---|---|---|---|---|---|---|---|
| intercept | 9.32 | 11.81 | 0.453 | USA | 0.32 | 0.01 | 0.35 |
| log population | 0.65 | 0.30 | 0.061 | DEU | 0.18 | 0.42 | 0.17 |
| log GDP per capita | 0.80 | 0.82 | 0.356 | GBR | 0.16 | 0.57 | 0.14 |
| log distance to LAX | -1.96 | 0.57 | 0.009 | BRA | 0.15 | 0.00 | 0.05 |
| *R*<sup>2</sup> | 0.74 | *n* = 12 markets |  | CHN | 0.12 | 0.00 | 0.20 |
| distance elasticity, Paris-calibrated | -0.19 |  |  | JPN | 0.07 | 0.00 | 0.09 |
| distance elasticity used for LA28 | -1.00 |  |  |  |  |  |  |

##### The Paralympic window

The Paralympic Games run from 15 to 27 August 2028 (154, 155), and the travel window, with the same margin of one week, is 8 August to 3 September (27 days). LA28’s visitor projection does not separate the two Games. The Paralympic uplift is therefore scaled from the Olympic uplift by the ratio of Paralympic to Olympic ticket sales at Paris 2024, 2.5 to 9.5 million (153), that is 0.263, and spread over the shorter window, which gives a per-day uplift of 0.30 times the Olympic one. Since the two million visitors already cover both Games, this overstates the total. If the two million were instead divided by the same ticket ratio, the Olympic uplift would fall to 11% and 11% and the Paralympic uplift to about 3%; we report this as a sensitivity analysis. The Paris tourism office’s own count of tourists during the Paralympic period (1.9 million, 3% below the previous year) shows that the Paralympics add far fewer visitors than the Olympics, so the ticket ratio is more likely too high than too low. The domestic uplift is additive in the visitor count. The index inside the Paralympic window is therefore the August index outside the window multiplied by one plus 0.30 times the Olympic in-window share, 14%, which is an uplift of about 4% (0.74 against 0.71 expected infectious arrivals per 30 days). The measles incidence is that of the same month of 2026. The uplift of the all-origins index is additive in the visitor count in the same way, and the same scaling of its August in-window share, 26%, gives about 8% (1.63 against 1.51). The pipeline computes these quantities from the window and the two ticket counts in its configuration (la28.paralympic in code/config.yaml). LA28’s own Paralympic visitor projection, once published, would replace the Paris ratio.

##### Importation index

For origin airport *i* with *N*_*i*_ attributed passengers in the event window and origin population incidence *λ*_*i*_ (forecast cases per person per day, the monthly rate divided by 30.44),

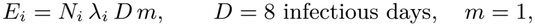

is the expected number of arriving passengers who are infectious during the window, if travelers are infected at the rate of the origin population. The lower and upper values use the 80% interval of the forecast increment, and the World Cup rows also give *E*_*i*_ with the realized incidence of June–July. *E*_*i*_ is an index of importation pressure and not a prediction of introductions. Travelers are not a random sample of the population; illness and exit screening reduce travel while infectious; reported cases understate incidence by a factor that differs between countries; and *m* is left at one because no country-specific correction could be justified. The index is meant for comparison: across origins, across scenarios, and with the realized outcome. Table A11 lists the countries that contribute most to it.

**Table A11.** Countries with the largest expected infectious arrivals under the World Cup flows (forecast issued end of May 2026 for June–July, 80% interval, and the same flows with the realized June–July incidence) and under the LA28 scenario with the same forecast (the measles incidence of 2026). pax: attributed passengers in the window; *d*_eff_ : smallest effective distance among the country’s origins.

|  | World Cup 2026 (39-day window) |  |  |  |  | LA28 scenario (31 days) |  |
| Origin country | pax (k) | *d*<sub>eff</sub> | champion | expected [80%] | realised | pax (k) | expected [80%] |
|---|---|---|---|---|---|---|---|
| Guatemala | 21 | 3.3 | M9 theta blend | 2.32 [1.16, 4.64] | 1.30 | 23 | 2.50 [1.25, 5.00] |
| Mexico | 287 | 1.6 | M2 last-rate linear | 1.30 [0.32, 5.19] | 0.53 | 271 | 1.23 [0.31, 4.90] |
| United States | 5,769 | 1.0 | M2 last-rate linear | 1.07 [0.29, 3.97] | 1.46 | 5,431 | 1.01 [0.27, 3.74] |
| Canada | 172 | 3.0 | M2 last-rate linear | 0.16 [0.04, 0.72] | 0.02 | 192 | 0.18 [0.04, 0.80] |
| United Kingdom | 103 | 3.6 | M21 ARIMA | 0.08 [0.03, 0.21] | 0.04 | 114 | 0.08 [0.03, 0.23] |
| Peru | 15 | 5.0 | M5 exp trend short | 0.05 [0.01, 0.14] | 0.05 | 18 | 0.06 [0.02, 0.17] |
| Japan | 125 | 4.3 | M23 LightGBM | 0.02 [0.00, 0.12] | 0.00 | 136 | 0.02 [0.00, 0.13] |
| Philippines | 29 | 5.8 | M4 linear long | 0.02 [0.01, 0.03] | 0.00 | 28 | 0.02 [0.01, 0.03] |
| El Salvador | 28 | 3.3 | M2 last-rate linear | 0.01 [0.01, 0.01] | 0.02 | 26 | 0.01 [0.01, 0.01] |
| United Arab Emirates | 10 | 6.2 | M2 last-rate linear | 0.01 [0.01, 0.03] | 0.01 | 14 | 0.02 [0.01, 0.04] |
| Italy | 34 | 5.8 | M17 mean rate | 0.01 [0.00, 0.03] | 0.01 | 46 | 0.02 [0.01, 0.04] |
| Bangladesh | 0 | 9.5 | M9 theta blend | 0.01 [0.00, 0.04] | 0.00 | 4 | 0.11 [0.03, 0.37] |

##### Two views of the index

The event-window view (Tables A11 and A12) uses the two-month increment of the forecast issued before each window and the window’s attributed passengers, for every origin in the world. The time-series view is the index as an operations desk would have seen it month by month. For every month *m* of 2026 it takes the decision forecast (the median of the twenty-four models) one month ahead, issued with data through *m* − 1 (horizon 1), and applies it to that month’s attributed passengers (T-100 for January–June and the June network afterwards, since T-100 for later months was not published). The result is expressed per 30 days, so that the window lengths cancel, and the band is the horizon-1 conformal interval. Fig. 3*a* of the main text shows this series for all origins, with its US-origin part drawn inside it, and Fig. A4 shows the US-origin part with its own thresholds; importation_timeseries_2026.csv holds both parts for January–August. The forecast values of the US part from January to August are 0.81, 2.50, 2.11, 2.31, 0.93, 0.79, 0.63 and 0.68. With the WHO count of month *m* once known, the values are 2.27, 1.41, 2.08, 0.77, 0.84, 0.88 and 1.29 for January–July. The forecast was therefore too high in February and April and too low in January and July, as the US series changed direction. In the all-origins series (Fig. 3*a* of the main text; forecast 1.7, 5.3, 6.6, 7.4, 5.1, 3.9, 2.5 and 1.5, realized 5.9, 6.7, 6.4, 5.1, 4.1, 3.0 and 2.3, the circles of the figure), Guatemala and Mexico account for most of the index from March to July. Its US-origin part is 46, 48, 32, 31, 18, 20, 25, and 47% of the forecast index from January to August. The realized value fell inside the forecast’s 80% band in 6 of the 7 months that have one; January is the exception. The realized series peaks in February and falls through the summer, whereas the forecast index peaks in April. It turns later than the epidemic did, as models that extrapolate do at an epidemic peak. The US state allocation at month *m* uses the wastewater samples available at the issue date, the end of *m* − 1. Mexico uses the mid-June snapshot up to June and the late-summer snapshot afterwards. The strip beneath the index shows every Los Angeles County sample of the same months, with its detections. The LA28 curve applies the same per-30-day computation day by day. Outside the travel window it uses the 2026 flows of the same month grown by 2% a year for two years, and inside it the Games network plus the uplift, in both cases with the 2026 forecast of the same calendar month, so that the two curves differ only in the flows. Both years are drawn on one January–August axis. The decision underlays are the ROUTINE, VERIFY, and ACT bands of the measles decision row in our earlier analysis of the HSOC situation reports, with thresholds of 1.0 and 2.5 expected infectious arrivals per 30 days for the US-origin index (2 and 6 for the all-origins index), set in config.yaml. They are illustrative, and the thresholds are to be agreed with LAC DPH. Fig. A5 draws the US-origin index on an Albers equal-area map of the United States with Alaska and Hawaii as insets. Every US origin whose attributed passengers reach 2,000 in either window is joined to Los Angeles along its great circle (straight from the insets) by a two-sided ribbon. The blue side (left of the direction of travel) has width 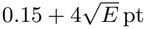, where *E* is the 2026 expectation per 30 days, and the gold side has the same formula with the LA28 expectation. States are shaded by the shrunk wastewater detection rate at the World Cup issue month and hatched where no plant is monitored, and the ten largest origins are labeled where a label fits. Fig. 3*b* of the main text is drawn in the same way for every origin on an Equal Earth map (156) centered on Los Angeles, with ribbons split where they cross the cut meridian (61.6°E) and width 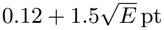; land is from Natural Earth 1:110m. Both maps are TikZ, written by code/12_map_tikz.py and code/13_map_usa_tikz.py.

##### The reconciliation rule applied to 2026

The rule of the main text was not in operation in 2026, and no decision was taken on it. The retrospective analysis can only classify the season as the rule would have classified it. On 4 January a county plant detected measles RNA while the forecast index was in ROUTINE (1.7, against 5.9 once January’s counts were reported). That is one rising signal, which calls for verification. From February the index was at or above VERIFY without a local signal, which again calls for verification and for a more frequent brief. On 8 April a detection coincided with an index at ACT. These are two signals that rely on different data, and the rule calls for escalation. We have no clinical record for the county in April, because the situation reports begin in June, so we cannot say whether a case or an exposure followed. On 21 and 22 June two detections came in the week of the exposure notices at LAX and Burbank, with the index in VERIFY. The rule again calls for escalation, in the same week as the first clinical signal. Two conclusions follow. First, the agreement of the signals in June is real, but it shows agreement and not lead: the detections did not precede the notices by more than days, and the index had been elevated since February. Second, the analysis cannot show that acting on the agreement would have changed anything. Whether an escalation in April would have been a timely warning or a false alarm, and whether an escalation in June would have brought an exposure notice forward by a day, are questions for the county’s dated records and for the prospective brief of Stage 1 (Section A5).

**Fig. A4.**
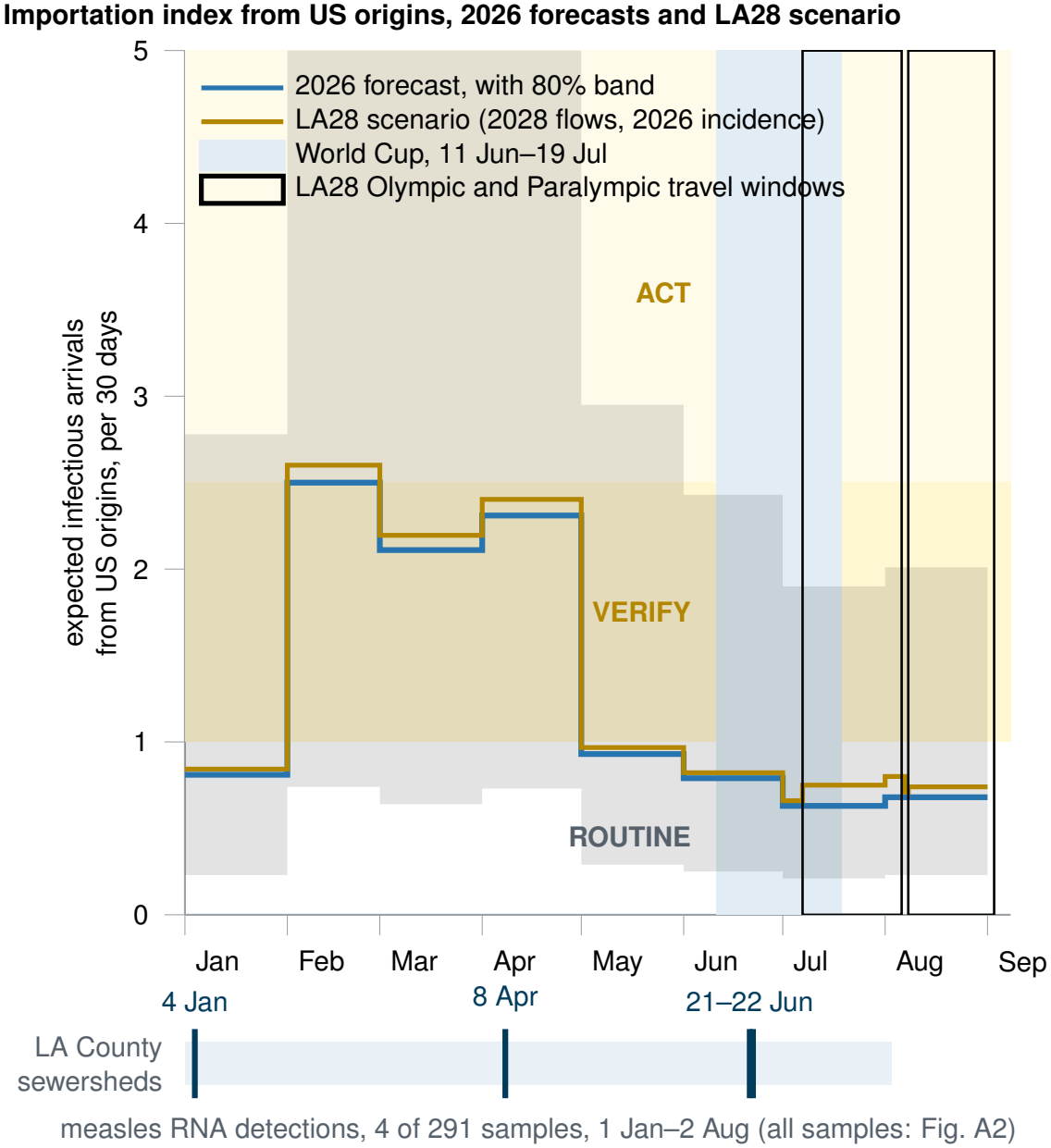
The US-origin part of the index, January–August, drawn as in Fig. 3*a* of the main text with the US-origin decision thresholds (1.0 and 2.5): the one-month-ahead forecast (blue) with its 80% conformal band, and the LA28 scenario (gold), with the World Cup shaded, the Olympic and Paralympic travel windows outlined, and the Los Angeles County sewershed detections beneath. The state wastewater allocation affects only this part of the index.

**Table A12.** The ten origin airports in the world with the largest expected infectious arrivals per 30 days (the quantity shown by the ribbon widths of Fig. 3*b* of the main text), under the 2026 forecast with the World Cup flows (2026) and with the LA28 flows (LA28); and the ten largest US origins (Fig. A5).

| Origin |  | 2026 | LA28 | Origin |  | 2026 | LA28 |
|---|---|---|---|---|---|---|---|
| GUA | Guatemala City | 1.76 | 2.38 | SLC | Salt Lake City, UT | 0.320 | 0.379 |
| GDL | Guadalajara | 0.61 | 0.73 | SFO | San Francisco, CA | 0.072 | 0.085 |
| SLC | Salt Lake City | 0.32 | 0.38 | PHX | Phoenix, AZ | 0.054 | 0.064 |
| PVR | Puerto Vallarta | 0.17 | 0.21 | PVU | Provo, UT | 0.048 | 0.057 |
| DAC | Dhaka | 0.01 | 0.10 | SMF | Sacramento, CA | 0.035 | 0.041 |
| SFO | San Francisco | 0.07 | 0.09 | SJC | San Jose, CA | 0.029 | 0.034 |
| LHR | London | 0.05 | 0.07 | SEA | Seattle, WA | 0.028 | 0.033 |
| YVR | Vancouver | 0.05 | 0.07 | OAK | Oakland, CA | 0.023 | 0.028 |
| MEX | Mexico City | 0.06 | 0.07 | BOI | Boise, ID | 0.021 | 0.025 |
| PHX | Phoenix | 0.05 | 0.06 | PDX | Portland, OR | 0.019 | 0.023 |

**Fig. A5.**
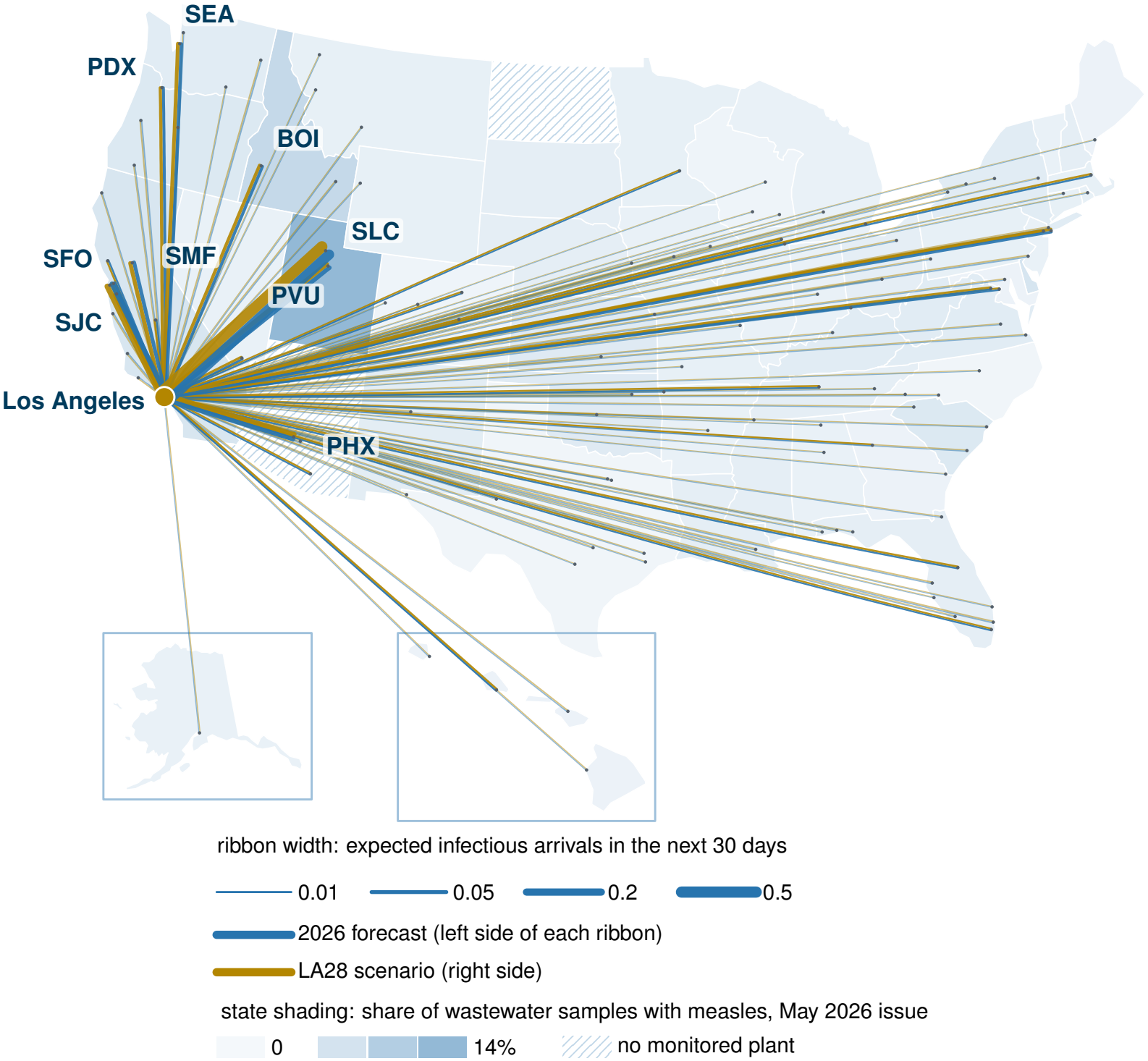
Where the US-origin part of the index comes from: Albers equal-area projection, one two-sided ribbon per US origin airport (blue side: 2026 expectation per 30 days; gold side: LA28), the largest origins labeled; states are shaded by the share of wastewater samples with a detection at the end of May, hatched where no plant is monitored.

##### Sensitivity

Table A13 varies the three assumptions that are not data. It also replaces the 2026 measles incidence of the LA28 scenario with the latest forecast (data through July 2026), under which the LA28 Olympic-window index falls to 2.0, because the Guatemalan and Mexican epidemics that account for most of it had receded by then. And it replaces the wastewater state allocation with the hand-curated case-count shares, which changes only the domestic part of the index. The connecting shares and the distance elasticity change the totals by a few percent and leave the ranking essentially unchanged. Shortening the trailing window of the champion score to *k* = 6 from 20 makes the champion slightly worse at every horizon (Table A13) and leaves the index unchanged, because the forecast that the index uses, the median of the twenty-four, has no trailing score. In the second version of the scheme, whose index used the champion, the same change moved the World Cup total by more than half, which is one reason why the selection rule now prefers a combination that does not depend on a window. The scheme keeps *k* = 20, the value used in our earlier daily analysis. The lesson for operations is that models that extrapolate overshoot at an epidemic peak, that the median reduces this but does not remove it, and that every forecast should be shown with the incidence that was later realized.

##### Limitations and next steps

Segment data cannot identify true origins. The one-stop attribution is a documented approximation; Airline Origin–Destination Survey (DB1B) data would replace it for domestic itineraries, and IATA or Sabre market data for international ones. The OpenFlights topology is a snapshot from 2014. Routes opened since then that touch the United States are in T-100, but the legs between foreign airports are out of date. National incidence is assumed uniform within a country, except for the two subnational allocations. The wastewater allocation of the US forecast treats the share of positive samples as proportional to incidence, which ignores differences between programs in sewershed size, sampling frequency, and assay sensitivity, and Mexico’s allocation depends on one mid-June snapshot of two states. The wastewater compilation starts in January 2026, so the January index has no state allocation and uses the national rate everywhere. The main figure shows the index from all origins. The wastewater data affect only its US-origin part, 21% of the whole over the tournament, and Figs. A4 and A5 show that part separately. The index counts passengers by the origin of their journeys, returning residents and visitors alike, and gives no information about who the travelers are. The WHO workbook is provisional and is a single release. The LA28 visitor total, international share, air shares, and connecting shares are assumptions with sources, and the gravity model is fitted to twelve markets. The project’s plan has four next steps. The WHO workbook would be archived monthly and the CDC and state dashboards weekly, so that forecasts can be scored against the counts as they were first reported. A case series by US state from those dashboards would be compared with the wastewater allocation. A baseline of the Los Angeles sewersheds would be established before the Games, so that a detection in July 2028 can be compared with the months before it. And the same pipeline would be applied to other threats that arrive by air.

**Table A13.** One-at-a-time sensitivity of the index (expected infectious arrivals over the event window) and of the ten largest origin airports.

| Scenario | variant | total | international | domestic | top-10 overlap |
|---|---|---|---|---|---|
| World Cup | config = as configured | 5.20 | 4.13 | 1.07 | 10 / 10 |
| LA28 | config = as configured | 5.54 | 4.53 | 1.01 | 10 / 10 |
| World Cup | connection_share_factor = 0.5 | 5.41 | 4.27 | 1.14 | 9 / 10 |
| World Cup | connection_share_factor = 1.5 | 4.98 | 3.99 | 0.99 | 9 / 10 |
| LA28 | distance_elasticity = LA routine fit (about -2) | 6.27 | 5.27 | 1.01 | 8 / 10 |
| LA28 | distance_elasticity = Paris-calibrated (about -0.2) | 5.20 | 4.20 | 1.01 | 10 / 10 |
| LA28 | measles_landscape = latest forecast (July 2026) | 2.02 | 1.21 | 0.81 | 6 / 10 |
| World Cup | domestic_allocation = hand-curated state case shares | 5.08 | 4.13 | 0.95 | 8 / 10 |
| LA28 | domestic_allocation = hand-curated state case shares | 5.43 | 4.53 | 0.90 | 8 / 10 |
| forecast engine | k_trail = 6 vs 20, horizon 1 | champion MALE 0.519 vs 0.502 |  |  |  |
| forecast engine | k_trail = 6 vs 20, horizon 2 | champion MALE 0.698 vs 0.662 |  |  |  |
| forecast engine | k_trail = 6 vs 20, horizon 3 | champion MALE 0.830 vs 0.792 |  |  |  |
| forecast engine | k_trail = 6 vs 20, horizon 1 | decision forecast MALE 0.474 vs 0.474 |  |  |  |
| forecast engine | k_trail = 6 vs 20, horizon 2 | decision forecast MALE 0.589 vs 0.589 |  |  |  |
| forecast engine | k_trail = 6 vs 20, horizon 3 | decision forecast MALE 0.691 vs 0.691 |  |  |  |
| World Cup | k_trail = 6 | 5.20 | 4.13 | 1.07 | 10 / 10 |

### A7. Heat and smoke case study: data, methods, and results

This section documents the two pipelines that produce Fig. 4 of the main text: the smoke pipeline, AQI26_Retrospective (version 2, which uses the gridded data), and the heat pipeline, HEAT26_Retrospective, which reads the smoke pipeline’s site list and location-days for the joint flag. The code writes the numbers of the heat and smoke section of the main text and of this section into tex/numbers.tex and tex/tab_*.tex. Both pipelines have the layout of WC26_Retrospective and are rebuilt from the raw inputs by the same command. The smoke pipeline takes about an hour on two cores, most of it for its stress test, and the heat pipeline about half an hour. The heat pipeline reads the smoke pipeline’s files where that pipeline writes them and keeps no copy. Every adjustable assumption is in code/config.yaml with a comment that gives its source. The smoke pipeline is described first, then the heat pipeline and the joint results.

**Table A14.** Inputs to the smoke pipeline. data/PROVENANCE.md lists every derived file with the script that wrote it and its hash.

| File (data/) | Content and use | Access |
|---|---|---|
| AirNow daily PM<sub>2.5</sub> AQI grids (49, 157) | 123 daily files US-YYMMDD-max_pm25, 1 May–31 August 2026: the 24-h mean PM<sub>2.5</sub> AQI on a 0.0225° grid of the contiguous US (about 2.5 km), interpolated by AirNow from the monitors (inverse distance weighting, power 5, ten nearest neighbors), the product behind the AirNow map archive, converted from GRIB2 to GeoTIFF by C. Sinai. These are preliminary, real-time values, which is what an operations desk would have seen. | file archive, no account |
| raw/cyrus/..._wide.csv | The grid value at each of the 54 LA28 venues on each day, extracted in R by C. Sinai from the venue point file of the Los Angeles County Department of Regional Planning and reproduced exactly by the pipeline's own sampling of the grids (data/processed/raster_check.csv). | with the repository |
| external/la28_venue_setting.csv | Outdoor, covered, or indoor, with the basis for each venue, and the Para sports or ceremonies assigned to the venue by the LA28 Paralympic venue plan of June 2025 (154, 155); the flag applies to outdoor and covered venues. | in repository |
| external/events_summer_2026.csv | 72 outdoor event days of the summer with site, date, and source, of which 61 fall in the analysis window: the 8 World Cup matches at SoFi Stadium (158); the 4 days of the FIFA Fan Festival at the Memorial Coliseum and the 30 fan-zone days at ten sites (159); and the Dodgers home dates of the highlighted series of the published schedule (160). | in repository |
| external/fan_zone_sites.csv | The ten fan-zone sites with coordinates (approximate to about 1 km, well inside one grid cell). | in repository |
| external/advisories_2026.csv | The two particle-pollution advisories of the South Coast Air Quality Management District that bracket the summer's exceedances, with issue dates, periods, extensions, and the areas named (51, 52, 161). | in repository |
| external/dl/counties.json | Census cartographic county boundaries (1:500k) for the map. | scripted |

#### Smoke: data

##### From grid to locations, and the analysis window

The value at a point is the value of the grid cell that contains it. The grid is already an interpolation of the monitors, so no second interpolation is applied. Venues and sites in the same cell share one series, which we call a *location*. The 54 venues and ten fan-zone sites give 44 locations. Of these, 35 are in the Los Angeles region (Los Angeles County and the Honda Center in Anaheim), and nine are at the LA28 football, softball, canoe, and surfing venues elsewhere (Columbus, Nashville, New York, Oklahoma City, San Diego, San Jose, St. Louis, Trestles). The nine are forecast with the others, are used to train the pooled learners, and appear in the skill tables, but they are not included in the Los Angeles counts. The analysis window is the union of the World Cup dates and the LA28 Olympic and Paralympic dates on the 2026 calendar, 11 June–30 July and 15–27 August (63 days in two spans; the gap between them, 31 July to 14 August, is outside the analysis). The engine runs from 1 May, so that the first forecasts of the windows have six weeks of history and of resolved errors behind them. The forecasts issued for the six weeks before the windows, 1,320 per model at the decision horizon, are used to select the decision forecast out of sample (below). The date of each file is taken as the day of the 24-h mean. AirNow’s fact sheet gives the time standard of the grids as GMT, so a local day is offset by up to seven hours, which does not affect a forecast one to three days ahead. Table A18 lists the Los Angeles locations.

##### Smoke: forecasting scheme

The scheme of Section A6 runs here on a daily level series (code/level_engine.py): an AQI value is a level, not a cumulative count, so the models work on *z* = log(1 + *y*) and forecast the level *h* days ahead; errors are the absolute log error 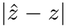. The same twenty-four models in four families are issued at every location, horizon *h* ∈ {1, 2, 3} days and issue day from the tenth day of each series, with the step a day and the seasonal period a week: the baselines M1 persistence, M15 seasonal naive (the value seven days before the target), M16 seasonal mean (the mean of the same weekday so far), and M17 the historical mean; the extrapolators M2 the last day’s change continued, M3/M4 ordinary least squares slope over the short (3) and long (7) day window, M5/M6 the mean of the short and long window (mean reversion), M7 the long slope damped by *ϕ*^*k*^, *ϕ* = 0.85, M8 a quadratic over the long window, M9 the blend 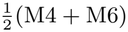, and M10 the median of M1–M9; the classical models M18–M20 (ETS simple, Holt, and damped Holt), M21 (ARIMA by AICc, the order re-selected weekly), and M22 (Theta, deseasonalized at the weekly period when the seasonality test passes), fitted by maximum likelihood on *z*_0_, …, *z*_*t*_ once twelve days exist with their implied step clipped as for the trend models; and the learners M11–M14, M23, and M24 trained on the pooled resolved forecasts of all locations and refitted weekly (features: level, last change, deviations from the short and long means, both slopes, distance to the 7-day maximum, horizon, day of week; target: the change of *z* over the horizon; used once 50 resolved rows exist, M10 before). Slopes are clipped to *±*0.7 per day on the log scale; no forecast exceeds three times the largest value seen so far at the location, or falls below zero.

At every (location, horizon, issue) the *champion* is the model with the lowest mean absolute log error over its last 20 resolved forecasts (M10 before any forecast has resolved). The three mixtures (inverse-squared-error, softmax, mean of the top three), the median and the mean of all twenty-four, Comb, and the hindsight oracle are formed from the same scores. Intervals are 50% and 80% conformal intervals from the resolved log errors of the forecast itself: for a model or the champion, the errors of the chosen model, and for a mixture, its own realized errors (pooled across the transparent models when fewer than three exist). The adaptive variant of Gibbs and Candès (148) is applied at 80%. Coverage is audited against the realized value (37), and the weighted interval score is computed on *z* as in Section A6. Nothing at issue day *t* uses an observation after *t*. The decision layer uses the two-day horizon, because two days is the lead time of the decisions that an outdoor event can still take: staffing, advisories, a schedule change. It uses one issued forecast, selected out of sample. Among the six issued combinations and persistence, the forecast selected is the one with the lowest mean absolute log error at the decision horizon over the targets of the six weeks before the analysis windows, which was the mean of the twenty-four models (0.263, ahead of the median of the twenty-four models (0.274), the softmax-weighted mixture of the twenty-four models (0.275), persistence (0.277), the error-weighted mixture of the twenty-four models (0.279), the mean of the three best models (0.305) and the champion of the twenty-four models (0.335)). Inside the windows its error was 0.199 against 0.215 for persistence and 0.221 for the champion, and its WIS was 0.91 of that of persistence, with 80% coverage of 86% (adaptive 81%; 50% coverage 58%). Its margin over persistence, 7%, is too small to matter, and over the full data period the corresponding errors are 0.21 and 0.22.

##### Smoke: decision bands and scoring

The bands are the AQI categories (162): ROUTINE below 101 (Good and Moderate), VERIFY from 101 (Unhealthy for Sensitive Groups, 35.5 *µ*g/m^3^ as a 24-h mean), and ACT from 151 (Unhealthy, 55.5 *µ*g/m^3^). The point forecast sets the band. As a sensitivity analysis, the *escalation rule* lets the upper 80% bound raise the band by one step, so that a forecast whose interval reaches the next category is treated as being in that category. According to the HSOC’s notes, the owners are the event organizer and public safety, who decide on staffing, messaging, and schedule; the county health officer advises and owns the advisory for sensitive groups. A forecast band is scored against the band of the realized daily AQI at the location. It is a hit when both are at VERIFY or above, a false alarm when only the forecast is, a miss when only the outcome is, and quiet otherwise. Over the 2,205 Los Angeles location-days of the analysis windows that have a two-day forecast, the band of the decision forecast gave 6 flags (0 hits and 6 false alarms, all in the days after an episode) and 10 misses. The escalation rule gave 38 flags (0 hits) and the same misses: an interval wide enough to reach the next category on an ordinary day produces standing alerts. Persistence under the same two rules gave 10 and 56 flags with no hit. A shorter horizon does not change these results much. At one day the error of the decision forecast is lower (MALE 0.142 against 0.199 at two days; 6.8 against 9.6 AQI points) and about the same as that of persistence (0.15). Its band gives 2 hits, 3 false alarms, and 8 misses (escalation rule: 2 hits, 17 false alarms). The hits are 5 July (Fairplex, Pomona), 5 July (Industry Hills), the second day of the fireworks episode, which persistence flags equally (2 hits, 8 false alarms). The misses are the onsets, which a forecast that extrapolates a trend cannot anticipate at any horizon. Table A16 lists every exceedance with the forecast that was issued for it, and Table A17 the two advisory episodes. Of the 61 event days of the windows, the forecast flagged 0, the escalation rule flagged 0, and 0 reached the level.

**Table A15.** Skill by model and horizon over the resolved forecasts for target days in the analysis window at the 44 locations, the models grouped by family: mean absolute log error (MALE), mean absolute error in AQI points, the weighted interval score relative to persistence’s (rel. WIS), and 80% coverage (static / adaptive). Daily AQI at a venue behaves much like a random walk around its seasonal mean, so that nothing improves on persistence by more than a few percent and the combinations differ from one another by less than that.

|  | 1 day |  |  |  | 2 days |  |  |  | 3 days |  |  |  |
| Model | MALE | MAE | rel. WIS | cov. | MALE | MAE | rel. WIS | cov. | MALE | MAE | rel. WIS | cov. |
|---|---|---|---|---|---|---|---|---|---|---|---|---|
| M1 persistence | 0.148 | 7.1 | – | 83 / – | 0.215 | 10.2 | – | 83 / – | 0.241 | 11.5 | – | 85 / – |
| M15 seasonal naive | 0.274 | 13.1 | 1.86 | 88 / – | 0.274 | 13.1 | 1.33 | 88 / – | 0.274 | 13.1 | 1.17 | 86 / – |
| M16 seasonal mean | 0.224 | 10.8 | 1.37 | 93 / – | 0.224 | 10.8 | 0.97 | 92 / – | 0.224 | 10.8 | 0.86 | 92 / – |
| M17 historical mean | 0.208 | 10.1 | 1.24 | 91 / – | 0.211 | 10.2 | 0.90 | 91 / – | 0.212 | 10.3 | 0.80 | 91 / – |
| M2 last change | 0.216 | 11.0 | 1.44 | 80 / – | 0.416 | 22.2 | 1.95 | 79 / – | 0.570 | 32.0 | 2.35 | 79 / – |
| M3 linear short | 0.204 | 10.1 | 1.36 | 82 / – | 0.369 | 18.7 | 1.69 | 80 / – | 0.495 | 26.2 | 2.01 | 80 / – |
| M4 linear long | 0.174 | 8.4 | 1.16 | 83 / – | 0.279 | 13.6 | 1.30 | 83 / – | 0.350 | 17.3 | 1.44 | 85 / – |
| M5 moving mean short | 0.177 | 8.5 | 1.16 | 85 / – | 0.213 | 10.2 | 1.00 | 87 / – | 0.231 | 11.0 | 0.98 | 88 / – |
| M6 moving mean long | 0.190 | 9.2 | 1.27 | 89 / – | 0.209 | 10.1 | 0.99 | 89 / – | 0.220 | 10.7 | 0.92 | 88 / – |
| M7 damped trend long | 0.169 | 8.1 | 1.13 | 83 / – | 0.263 | 12.7 | 1.22 | 83 / – | 0.317 | 15.4 | 1.30 | 85 / – |
| M8 quadratic long | 0.279 | 14.4 | 1.75 | 83 / – | 0.512 | 28.9 | 2.27 | 82 / – | 0.727 | 44.2 | 2.85 | 81 / – |
| M9 theta blend | 0.149 | 7.2 | 0.98 | 86 / – | 0.205 | 9.8 | 0.95 | 85 / – | 0.241 | 11.5 | 1.01 | 87 / – |
| M10 ensemble median | 0.155 | 7.4 | 1.05 | 82 / – | 0.235 | 11.2 | 1.10 | 83 / – | 0.275 | 13.1 | 1.15 | 82 / – |
| M18 ETS simple | 0.151 | 7.2 | 1.01 | 83 / – | 0.213 | 10.2 | 0.98 | 83 / – | 0.239 | 11.4 | 0.98 | 85 / – |
| M19 ETS Holt | 0.152 | 7.3 | 1.01 | 83 / – | 0.216 | 10.4 | 1.00 | 84 / – | 0.245 | 11.7 | 1.01 | 86 / – |
| M20 ETS damped Holt | 0.152 | 7.2 | 1.01 | 83 / – | 0.213 | 10.2 | 0.99 | 84 / – | 0.240 | 11.5 | 0.99 | 86 / – |
| M21 ARIMA (AICc) | 0.151 | 7.4 | 0.97 | 85 / – | 0.205 | 10.0 | 0.92 | 86 / – | 0.222 | 10.9 | 0.90 | 88 / – |
| M22 Theta method | 0.151 | 7.2 | 1.01 | 83 / – | 0.213 | 10.2 | 0.99 | 83 / – | 0.240 | 11.5 | 0.99 | 85 / – |
| M11 ridge | 0.156 | 7.7 | 0.98 | 91 / – | 0.192 | 9.4 | 0.86 | 90 / – | 0.203 | 9.9 | 0.83 | 90 / – |
| M12 random forest | 0.170 | 8.1 | 1.09 | 87 / – | 0.225 | 10.8 | 1.02 | 90 / – | 0.239 | 11.5 | 0.98 | 93 / – |
| M13 gradient boosting | 0.155 | 7.6 | 1.01 | 90 / – | 0.205 | 10.1 | 0.93 | 89 / – | 0.217 | 10.6 | 0.89 | 92 / – |
| M14 k-NN | 0.171 | 8.3 | 1.10 | 86 / – | 0.238 | 11.5 | 1.08 | 88 / – | 0.249 | 12.0 | 1.03 | 90 / – |
| M23 LightGBM | 0.169 | 8.1 | 1.08 | 87 / – | 0.222 | 10.7 | 0.99 | 90 / – | 0.231 | 11.1 | 0.95 | 93 / – |
| M24 extra-trees | 0.159 | 7.7 | 1.02 | 87 / – | 0.214 | 10.3 | 0.97 | 91 / – | 0.228 | 11.0 | 0.93 | 93 / – |
| Champion (winner-take-all) | 0.160 | 7.5 | 1.06 | 83 / 82 | 0.221 | 10.5 | 0.99 | 86 / 83 | 0.235 | 11.1 | 0.94 | 87 / 82 |
| mixture: inverse-squared-error weights | 0.144 | 6.9 | 0.96 | 83 / 82 | 0.199 | 9.6 | 0.91 | 87 / 82 | 0.217 | 10.4 | 0.89 | 89 / 81 |
| mixture: softmax weights | 0.143 | 6.9 | 0.95 | 84 / 82 | 0.198 | 9.5 | 0.91 | 86 / 82 | 0.217 | 10.4 | 0.89 | 89 / 81 |
| mixture: mean of top 3 | 0.155 | 7.4 | 1.03 | 83 / 82 | 0.216 | 10.3 | 0.98 | 87 / 82 | 0.233 | 11.1 | 0.96 | 89 / 84 |
| Median of all 24 | 0.143 | 6.9 | 0.95 | 84 / 82 | 0.198 | 9.6 | 0.91 | 87 / 83 | 0.219 | 10.6 | 0.91 | 88 / 82 |
| Mean of all 24 | 0.142 | 6.8 | 0.93 | 85 / 82 | 0.199 | 9.6 | 0.91 | 86 / 81 | 0.224 | 10.7 | 0.92 | 87 / 81 |
| Comb (mean of ETS simple, Holt, damped) | 0.151 | 7.2 | 1.01 | 83 / 82 | 0.214 | 10.2 | 0.99 | 84 / 81 | 0.241 | 11.5 | 0.99 | 86 / 80 |
| Oracle (best single, hindsight) | 0.147 | 7.0 | 0.99 | 82 / 81 | 0.193 | 9.4 | 0.89 | 87 / 83 | 0.198 | 9.6 | 0.81 | 91 / 82 |

##### The advisory as a forecast

The air district’s advisories are the official product that the owners already receive. They can be treated as a venue-level forecast: VERIFY at every Los Angeles location on every day on which an advisory was in force (10 days). On that basis they flag 350 location-days. All 10 exceedances of the summer fall within them (no misses), and on 340 of the flagged location-days the daily mean stayed below the level. This is the cost–loss choice of Section A4 in numbers. For a countermeasure as cheap as a message to sensitive groups or an extra medical post, a VERIFY for the whole air basin is appropriate. For a schedule change, an ACT decision needs the venue-level, hourly measurements on the day. The advisory of 17 June also stated that the World Cup venue and fan zones were not expected to be affected, and the grid confirms it (the daily mean at SoFi Stadium on match days was at most 63, and the 17 event days under an advisory were all below the level).

##### Smoke over the LA28 Olympic and Paralympic dates

The same forecasts are evaluated at every outdoor and covered LA28 venue on every day, and the flagged days are counted over two periods: the Olympic dates shifted to 2026 (14 July–30 July), for all 31 outdoor and covered venues in the region, and the Paralympic dates (15 August–27 August), for the 12 outdoor and covered venues among the 21 that the LA28 Paralympic venue plan assigns to Para sports or ceremonies (154, 155). The largest daily AQI at any venue was 66 over the Olympic dates (Exposition Park, 16 July) and 65 over the Paralympic dates (Whittier Narrows, 27 August). The forecast flagged 0 and 0 venue-days respectively, and the escalation rule 0 and 0. The venue-days at or above the sensitive-groups level were 0 and 0 (Table A26 gives the counts beside those for heat). The Paralympic venues are the halls and arenas of Downtown and Exposition Park, Venice Beach, the Long Beach cluster, the Carson cluster, and Santa Anita Park, with the Opening Ceremony at the Inglewood stadium and the Closing Ceremony at the Coliseum. The Para cycling road course and the marathon course beyond its start at Venice Beach had not been announced and are not included.

**Table A16.** Every Los Angeles location-day at or above the sensitive-groups level, with the two-day forecast (the mean of the twenty-four models) issued for it: observed daily AQI and band, issue day, forecast with its 80% interval, its band, its band under the escalation rule, and the outcome.

| Day | location | observed | band | issued | two-day forecast (80%) | band | band, escalation rule | outcome |
|---|---|---|---|---|---|---|---|---|
| 20 Jun | Fairplex, Pomona | 107 | VERIFY | 18 Jun | 45 (28–70) | ROUTINE | ROUTINE | miss |
| 4 Jul | City of Downey | 107 | VERIFY | 2 Jul | 51 (37–70) | ROUTINE | ROUTINE | miss |
| 4 Jul | Fairplex, Pomona | 132 | VERIFY | 2 Jul | 51 (32–80) | ROUTINE | ROUTINE | miss |
| 4 Jul | Honda Center, Anaheim | 115 | VERIFY | 2 Jul | 50 (35–71) | ROUTINE | ROUTINE | miss |
| 4 Jul | Industry Hills | 127 | VERIFY | 2 Jul | 52 (38–71) | ROUTINE | ROUTINE | miss |
| 4 Jul | Santa Anita | 119 | VERIFY | 2 Jul | 52 (38–71) | ROUTINE | ROUTINE | miss |
| 4 Jul | Whittier Narrows | 130 | VERIFY | 2 Jul | 51 (39–68) | ROUTINE | ROUTINE | miss |
| 4 Jul | Whittier Narrows Recreation Area | 130 | VERIFY | 2 Jul | 51 (39–68) | ROUTINE | ROUTINE | miss |
| 5 Jul | Fairplex, Pomona | 164 | ACT | 3 Jul | 49 (31–77) | ROUTINE | ROUTINE | miss |
| 5 Jul | Industry Hills | 118 | VERIFY | 3 Jul | 51 (37–69) | ROUTINE | ROUTINE | miss |

**Table A17.** The two advisory episodes of summer 2026: dates, the day the air district issued its advisory, the largest daily AQI observed at a Los Angeles location, location-days at or above the sensitive-groups level (observed / flagged by the two-day forecast / flagged under the escalation rule), hits, false alarms, and misses within the episode, the advisory’s lead over the first exceedance, the first forecast flag in the episode (issue day and target), and the event days in the episode, flagged and reaching the level.

| Episode | dates | advisory issued | max. observed (location, day) | location-days ≥ USG obs. / flagged / flagged by escalation | hit / false / miss | advisory lead (days) | first forecast flag | events / flagged / ≥ USG |
|---|---|---|---|---|---|---|---|---|
| Boyle Heights structure fire (cold-storage warehouse) | 17 Jun–24 Jun | 17 Jun | 107 (Fairplex, Pomona, 20 Jun) | 1 / 0 / 19 | 0 / 0 / 1 | 3 | none | 11 / 0 / 0 |
| Independence Day fireworks | 4 Jul–5 Jul | 2 Jul | 164 (Fairplex, Pomona, 5 Jul) | 9 / 0 / 0 | 0 / 0 / 9 | 2 | none | 6 / 0 / 0 |

These counts apply the air quality of summer 2026 to the venues and dates of the Games; they are not a forecast for 2028. One summer with little smoke does not make smoke a small threat to the Games. The fires of January 2025 burned in midwinter and into densely populated neighborhoods (163), outside the usual wildfire season and in fuels unlike those of a typical wildfire. Smoke of that kind during a week of the Games, possibly on a hot day, is the rare case with severe consequences, and for that case the fire reports and the advisories must be used together with the forecast.

#### Heat: data and the daily heat index

##### From hourly observations to a daily series, and from sites to stations

The heat index is the Weather Service’s apparent temperature (47, 165). It is computed with the Rothfusz regression on air temperature and relative humidity, with its adjustments for low and high humidity, and with the simpler formula where that regression does not apply, below about 80°F. Relative humidity is the station’s own where it is reported and is otherwise computed from the dew point. The index describes conditions in shade, and the Weather Service notes that direct sun can add up to 15°F, which is the condition of a spectator in an open stand. Guidance for outdoor work and for sport uses the wet-bulb globe temperature (WBGT) instead, which combines air temperature with humidity, air movement, and radiant heat (166), and the IOC’s consensus statement asks that it be measured at the field of play and not estimated from temperature and humidity (50). WHO’s 2026 guidance on heat at mass gatherings recommends WBGT where physically active groups are exposed. Where WBGT cannot be measured, or where the decision concerns spectators who are mostly seated, it recommends another validated index or a heat-health warning indicator in local use, with thresholds defined for the index chosen and not taken from another index. Its template for escalation, to be adapted locally, opens the first tier when a forecast shows a possible exceedance within 24 to 72 hours (38), and the two-day horizon of this section falls within that interval. The heat index is used here because its categories are the Weather Service’s own and because the airport record has temperature and humidity but no measure of radiant heat. The bands of this section therefore understate the heat stress of athletes, staff, and spectators in the sun, and a sensitivity analysis with an estimated WBGT (below) puts bounds on the difference. A local day runs from midnight Pacific daylight time, seven hours behind UTC. Its value is the maximum heat index over the day’s observations, and it is valid when at least six observations fall between 10:00 and 20:00 local time. 19 station-days failed that rule, most of them at El Monte, which reports in daytime only; they were filled by linear interpolation between neighboring days and flagged. The maximum over 17:00–22:00 local time is kept separately for evening events. Each of the 55 Los Angeles sites of the smoke pipeline (the 45 LA28 venues and 10 World Cup fan zones) is assigned to its nearest station by great-circle distance, at a median distance of 6.6 km and at most 17.9 km. The downtown and Exposition Park venues are assigned to Hawthorne, which lies between them and the coast and understates their heat. A gridded real-time mesoscale analysis would remove this limitation (below). Table A20 lists the stations with their zones, sites, and record.

##### Heat: forecasting scheme and skill

The engine of the smoke pipeline runs unchanged on the daily maximum heat index of each station as a level series (code/level_engine.py, copied: the twenty-four models of the four families, the champion, the mixtures, the median, the mean, and Comb, at horizons of one to three days, with 50% and 80% conformal intervals). It runs from 1 May, so that the first forecasts of the windows have six weeks of history behind them. The decision layer uses the two-day forecast. As in the smoke pipeline, the issued combination that it uses is selected out of sample, among the six combinations and persistence, by the error over the targets before 11 June. The forecast selected was the mean of the twenty-four models (0.054, ahead of the softmax-weighted mixture of the twenty-four models (0.056), the median of the twenty-four models (0.056), persistence (0.057), the error-weighted mixture of the twenty-four models (0.057), the champion of the twenty-four models (0.062) and the mean of the three best models (0.064); 420 forecasts). Inside the windows, over 882 forecasts per model, its mean absolute error at two days was 3.4°F against 3.3°F for persistence and 3.9°F for the champion. It was 2.5°F against 2.3°F at one day and 4.2°F against 4.2°F at three days. Its WIS was 1.01 of that of persistence, and its intervals covered 87% of outcomes at 80% and 53% at 50% (Table A21). Two days ahead, the daily maximum heat index at a station is a matter for weather forecasting, and a scheme that extrapolates the station’s own history performs about as persistence does. The appropriate model family is the Weather Service’s gridded forecast, and the statistical scheme used here is the baseline against which that forecast would be scored.

**Table A18.**
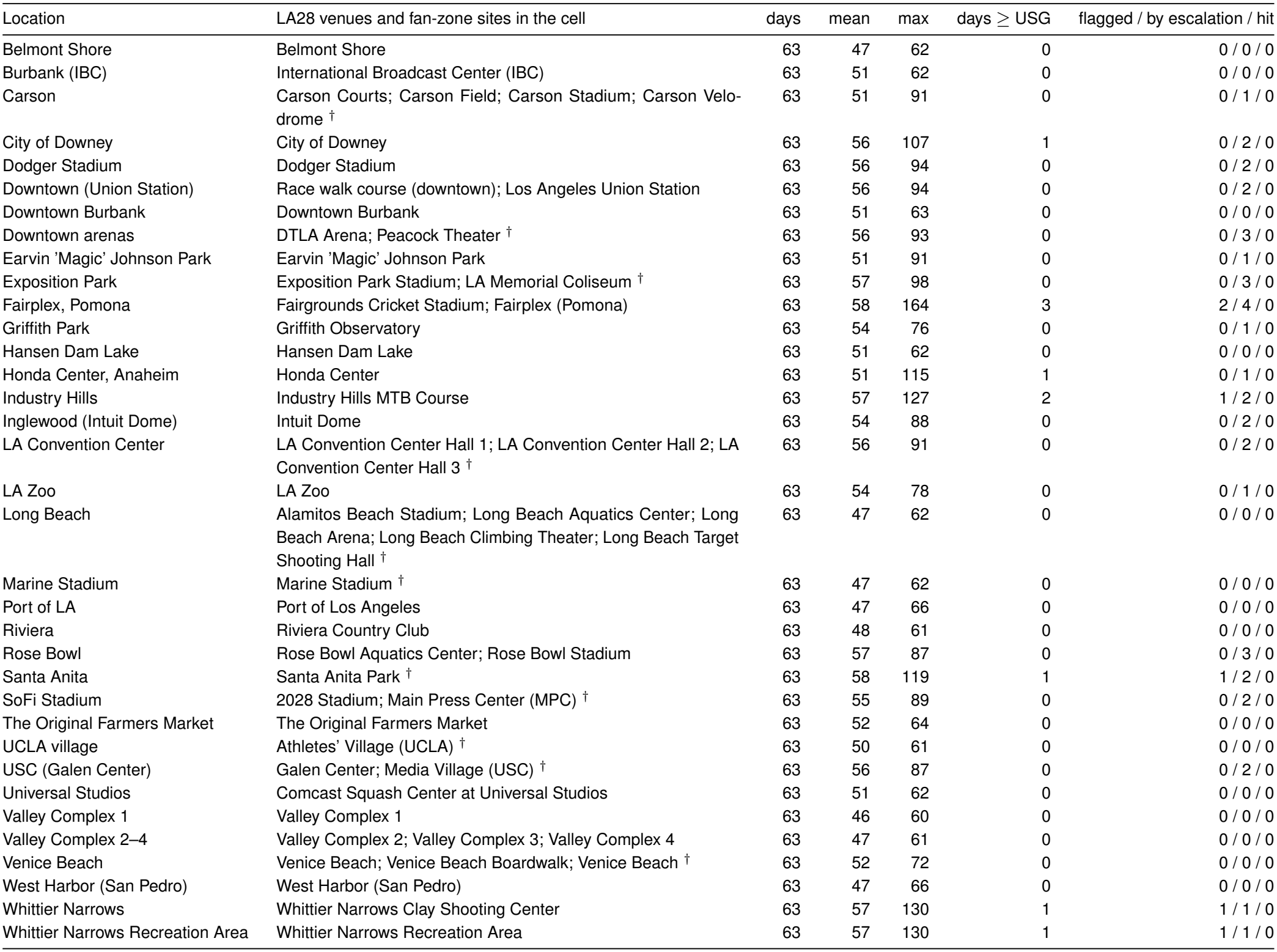
The Los Angeles locations: the LA28 venues and fan-zone sites sharing the grid cell (*†*, a cell with a Paralympic venue), days in the analysis windows, mean and maximum daily AQI over them, days at or above the sensitive-groups level, and days flagged by the two-day forecast, flagged under the escalation rule, and hit.

| Location | LA28 venues and fan-zone sites in the cell | days | mean | max | days ≥ USG | flagged / by escalation / hit |
|---|---|---|---|---|---|---|
| Belmont Shore | Belmont Shore | 63 | 47 | 62 | 0 | 0 / 0 / 0 |
| Burbank (IBC) | International Broadcast Center (IBC) | 63 | 51 | 62 | 0 | 0 / 0 / 0 |
| Carson | Carson Courts; Carson Field; Carson Stadium; Carson Velo-drome<sup>†</sup> | 63 | 51 | 91 | 0 | 0 / 1 / 0 |
| City of Downey | City of Downey | 63 | 56 | 107 | 1 | 0 / 2 / 0 |
| Dodger Stadium | Dodger Stadium | 63 | 56 | 94 | 0 | 0 / 2 / 0 |
| Downtown (Union Station) | Race walk course (downtown); Los Angeles Union Station | 63 | 56 | 94 | 0 | 0 / 2 / 0 |
| Downtown Burbank | Downtown Burbank | 63 | 51 | 63 | 0 | 0 / 0 / 0 |
| Downtown arenas | DTLA Arena; Peacock Theater<sup>†</sup> | 63 | 56 | 93 | 0 | 0 / 3 / 0 |
| Earvin ’Magic’ Johnson Park | Earvin ’Magic’ Johnson Park | 63 | 51 | 91 | 0 | 0 / 1 / 0 |
| Exposition Park | Exposition Park Stadium; LA Memorial Coliseum<sup>†</sup> | 63 | 57 | 98 | 0 | 0 / 3 / 0 |
| Fairplex, Pomona | Fairgrounds Cricket Stadium; Fairplex (Pomona) | 63 | 58 | 164 | 3 | 2 / 4 / 0 |
| Griffith Park | Griffith Observatory | 63 | 54 | 76 | 0 | 0 / 1 / 0 |
| Hansen Dam Lake | Hansen Dam Lake | 63 | 51 | 62 | 0 | 0 / 0 / 0 |
| Honda Center, Anaheim | Honda Center | 63 | 51 | 115 | 1 | 0 / 1 / 0 |
| Industry Hills | Industry Hills MTB Course | 63 | 57 | 127 | 2 | 1 / 2 / 0 |
| Inglewood (Intuit Dome) | Intuit Dome | 63 | 54 | 88 | 0 | 0 / 2 / 0 |
| LA Convention Center | LA Convention Center Hall 1; LA Convention Center Hall 2; LA Convention Center Hall 3<sup>†</sup> | 63 | 56 | 91 | 0 | 0 / 2 / 0 |
| LA Zoo | LA Zoo | 63 | 54 | 78 | 0 | 0 / 1 / 0 |
| Long Beach | Alamitos Beach Stadium; Long Beach Aquatics Center; Long Beach Arena; Long Beach Climbing Theater; Long Beach Target Shooting Hall<sup>†</sup> | 63 | 47 | 62 | 0 | 0 / 0 / 0 |
| Marine Stadium | Marine Stadium<sup>†</sup> | 63 | 47 | 62 | 0 | 0 / 0 / 0 |
| Port of LA | Port of Los Angeles | 63 | 47 | 66 | 0 | 0 / 0 / 0 |
| Riviera | Riviera Country Club | 63 | 48 | 61 | 0 | 0 / 0 / 0 |
| Rose Bowl | Rose Bowl Aquatics Center; Rose Bowl Stadium | 63 | 57 | 87 | 0 | 0 / 3 / 0 |
| Santa Anita | Santa Anita Park<sup>†</sup> | 63 | 58 | 119 | 1 | 1 / 2 / 0 |
| SoFi Stadium | 2028 Stadium; Main Press Center (MPC)<sup>†</sup> | 63 | 55 | 89 | 0 | 0 / 2 / 0 |
| The Original Farmers Market | The Original Farmers Market | 63 | 52 | 64 | 0 | 0 / 0 / 0 |
| UCLA village | Athletes’ Village (UCLA)<sup>†</sup> | 63 | 50 | 61 | 0 | 0 / 0 / 0 |
| USC (Galen Center) | Galen Center; Media Village (USC)<sup>†</sup> | 63 | 56 | 87 | 0 | 0 / 2 / 0 |
| Universal Studios | Comcast Squash Center at Universal Studios | 63 | 51 | 62 | 0 | 0 / 0 / 0 |
| Valley Complex 1 | Valley Complex 1 | 63 | 46 | 60 | 0 | 0 / 0 / 0 |
| Valley Complex 2–4 | Valley Complex 2; Valley Complex 3; Valley Complex 4 | 63 | 47 | 61 | 0 | 0 / 0 / 0 |
| Venice Beach | Venice Beach; Venice Beach Boardwalk; Venice Beach<sup>†</sup> | 63 | 52 | 72 | 0 | 0 / 0 / 0 |
| West Harbor (San Pedro) | West Harbor (San Pedro) | 63 | 47 | 66 | 0 | 0 / 0 / 0 |
| Whittier Narrows | Whittier Narrows Clay Shooting Center | 63 | 57 | 130 | 1 | 1 / 1 / 0 |
| Whittier Narrows Recreation Area | Whittier Narrows Recreation Area | 63 | 57 | 130 | 1 | 1 / 1 / 0 |

**Table A19.** Inputs to the heat pipeline. data/PROVENANCE.md lists every derived file with the script that wrote it and its hash.

| File (data/) | Content and use | Access |
|---|---|---|
| raw/asos/{ID}.csv (48) | Routine hourly METAR observations of 14 airport weather stations of Los Angeles and Orange Counties and the western Inland Empire (Los Angeles International, Hawthorne, Santa Monica, Burbank, Van Nuys, Whiteman, El Monte, Brackett Field, Long Beach, Torrance, Fullerton, John Wayne, Ontario, Chino), 1 May–31 August 2026 in UTC, from the ASOS archive of the Iowa Environmental Mesonet: air temperature, dew point, and relative humidity, 35,687 rows. The downtown station (USC) returned no observations for the period and is omitted. | IEM web service, no ac-count |
| raw/vtec/LOX_2026.json, SGX_2026.json (53) | Every heat advisory, extreme heat watch, and extreme heat warning issued in 2026 by the Weather Service offices for Los Angeles/Oxnard and San Diego, with issue time, period, and the forecast zones named, from the Mesonet's archive of VTEC-coded products (164). | IEM web service, no ac-count |
| the smoke pipeline, AQI26_Retrospective | Its site list, AQI series and location-days, event days, and advisories, read where the smoke pipeline writes them (sites in code/config.yaml) and never copied, so that the two pipelines cannot differ; external/dl/ holds the county boundaries for the map. | with the repository |
| code/config.yaml | Stations with their forecast zones, the quality rule for a daily maximum, the heat-index bands, the mapping of products to bands, and the engine's parameters, which are those of the smoke pipeline. | in repository |

**Table A20.** The 14 stations: the forecast zones whose Weather Service products are applied to the station (coastal stations are matched to both the beach and the inland-coast zone), the sites assigned to it and their median distance in km, station-days of the analysis windows at or above VERIFY (daily maximum heat index 90°F) and at or above ACT (103°F), the maximum, the two-day forecast’s flags, hits, false alarms, and misses, and the station-days on which a Weather Service heat product and an extreme heat warning were in effect for its zone.

| Station | NWS zone | sites | km | ≥VERIFY | ACT | max HI | flags | hits | false | miss | product days | warning days |
|---|---|---|---|---|---|---|---|---|---|---|---|---|
| Chino | Inland Empire | 0 | – | 40 | 6 | 108 | 33 | 29 | 4 | 11 | 22 | 19 |
| Ontario | Inland Empire | 0 | – | 37 | 2 | 105 | 27 | 24 | 3 | 13 | 22 | 19 |
| Van Nuys | W San Fernando Valley, E San Fernando Valley | 4 | 2.8 | 30 | 0 | 102 | 22 | 19 | 3 | 11 | 27 | 7 |
| Brackett Field (La Verne) | San Gabriel Valley | 2 | 1.7 | 29 | 0 | 103 | 20 | 18 | 2 | 11 | 27 | 7 |
| El Monte | San Gabriel Valley | 6 | 8.8 | 27 | 1 | 104 | 20 | 18 | 2 | 9 | 27 | 7 |
| Whiteman (Pacoima) | E San Fernando Valley | 1 | 2.4 | 27 | 1 | 107 | 18 | 16 | 2 | 11 | 27 | 7 |
| Burbank | E San Fernando Valley | 6 | 7.8 | 23 | 1 | 103 | 14 | 13 | 1 | 10 | 27 | 7 |
| Fullerton | Orange inland | 1 | 11.8 | 18 | 0 | 102 | 10 | 8 | 2 | 10 | 19 | 13 |
| Long Beach | LA inland coast, LA beaches | 8 | 6.5 | 8 | 0 | 98 | 3 | 3 | 0 | 5 | 24 | 7 |
| Hawthorne | LA inland coast | 18 | 11.6 | 4 | 0 | 93 | 1 | 1 | 0 | 3 | 24 | 7 |
| John Wayne (Santa Ana) | Orange coastal | 0 | – | 4 | 0 | 96 | 2 | 1 | 1 | 3 | 15 | 0 |
| Torrance | LA inland coast, Palos Verdes | 3 | 9.6 | 3 | 0 | 92 | 0 | 0 | 0 | 3 | 24 | 7 |
| Los Angeles International | LA beaches, LA inland coast | 0 | – | 1 | 0 | 92 | 0 | 0 | 0 | 1 | 24 | 7 |
| Santa Monica | LA beaches, LA inland coast | 6 | 5.4 | 1 | 0 | 93 | 0 | 0 | 0 | 1 | 24 | 7 |

##### Heat: decision bands, the Weather Service’s products, and scoring

The bands are the Weather Service’s heat-index categories (47). The categories describe the likelihood of heat disorders with prolonged exposure or strenuous activity, which is the condition of an outdoor event: ROUTINE below 90°F (Caution from 80°F), VERIFY from 90°F (Extreme Caution), and ACT from 103°F (Danger; Extreme Danger from 125°F). The point forecast sets the band, with the escalation rule of the smoke pipeline as a sensitivity analysis, and a forecast band is scored against the band of the realized daily maximum in the same way. The windows have 882 station-days, of which 252 were at or above VERIFY and 11 at or above ACT (the highest daily maximum was 108°F, at Chino on 26 August). Over these, the band of the decision forecast gave 150 hits, 20 false alarms, and 102 misses, and the escalation rule gave 247 hits, 179 false alarms, and 5 misses. As for smoke, a wide interval on a warm day produces standing alerts under the escalation rule. The agency’s product for comparison is the Weather Service’s own. A heat advisory or an extreme heat watch is counted as VERIFY, and an extreme heat warning as ACT, at a station on every local day that the product’s period overlaps, provided that the product’s zone list names one of the station’s zones (a watch that was replaced by a warning before it took effect is dropped). Products were in effect on 333 station-days, 121 of them under warnings. Scored in the same way, they gave 171 hits, 162 false alarms, and 81 misses; the forecast and the products have 108 hits and 39 misses in common. An episode is a run of consecutive station-days at or above VERIFY, and there were 59. The forecast flagged 11 episodes on their first day. Each of these was a hot spell that resumed after a one-day break, and none was among the 39 that began after two days below the threshold (Section A5). A product was in effect on the first day of 27 episodes, having been issued a median of two days before it (range 1–9 days). Table A22 lists the summer’s products that named a station zone, and Table A23 gives the record by window.

##### Heat and smoke together at the sites and the events

Heat or smoke alone can endanger an outdoor event, so the two analyses are combined at each site. The heat band comes from the site’s station and the smoke band from its grid cell. The *joint flag* is the higher of the two forecast bands, and the joint outcome is the higher of the two observed bands. A *compound* site-day is one on which both observed bands reached VERIFY. The joint flag is a union and not an interaction. It suits countermeasures that are specific to heat or to smoke and have separate owners (water, shade, and the schedule for heat; the message to sensitive groups, indoor refuge, and masks for smoke). It states that at least one of them is warranted, and it does not estimate a burden. In California’s record the burden of exposure to both is more than additive: all-cause mortality was raised by 6.1% on days of extreme heat only, by 5.0% on days of extreme PM only, and by 21.0% on days with both (33), and the synergistic effects of extreme heat and wildfire smoke on cardiorespiratory hospitalizations at the ZIP-code level are larger in lower-income, less-insured, denser, and minority communities (34). In the architecture this interaction is modeled in the healthcare-demand family. That family forecasts emergency-department and EMS load from both exposures, with an interaction term fitted on the county’s own record, and it would set the EMS Agency’s ACT band on expected burden and not on the higher category. That model needs the outcome feed of the roadmap, and the summer of 2026 had no compound site-day on which to score it (Table A24). A site is *exposed* when it is an outdoor or covered venue or a fan zone; 41 of the 55 sites are exposed. Over the 2,583 exposed site-days of the windows, heat reached VERIFY on 559, smoke on 12, either on 571, and both on 0. The joint forecast flagged 358 site-days (318 hits, 40 false alarms, 253 misses), and a Weather Service product was in effect on 1,035 site-days (409 hits, 626 false alarms, 162 misses) (Table A24). Of the 61 event days of the windows, seven were at or above VERIFY for heat at the site’s station (six fan-zone days at the Fairplex and Downtown Burbank and one Dodgers home game), none was at or above VERIFY for smoke, and none reached ACT. The joint forecast flagged three event days (three hits, zero false alarms, four misses), and 16 event days were under a Weather Service product. The largest heat index at an event was 100°F at the Fairplex (Pomona) fan zone on 15 July. The daily maximum is reached in the afternoon. Of the seven event days at or above VERIFY, only two remained there over 17:00–22:00, the hours of a fan zone or an evening game. The daily maximum therefore overstates the exposure of an evening event, just as the daily mean AQI understates it, and the product for venues should be built on the hours of the event (Table A25).

**Table A21.**
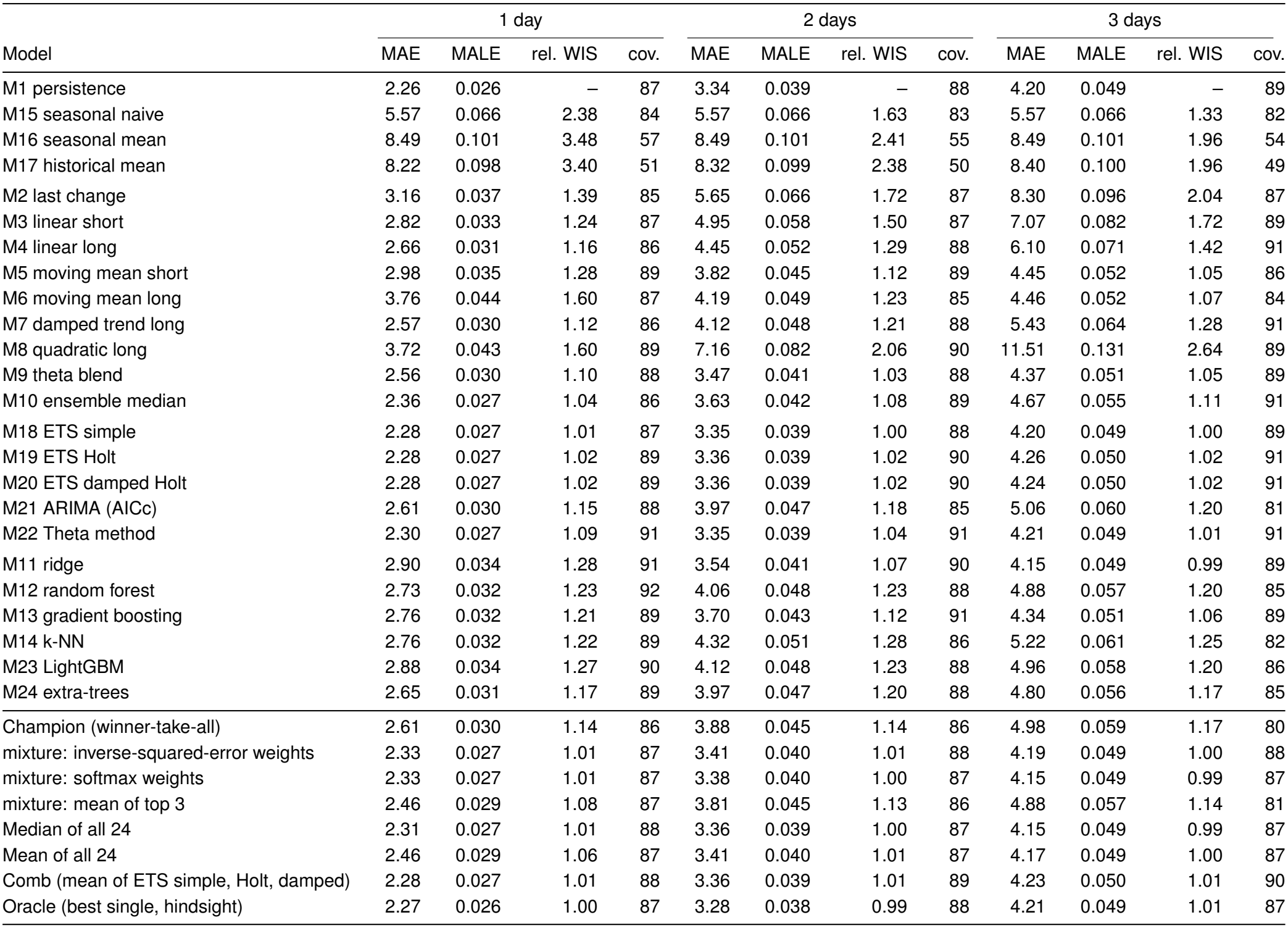
Skill by model and horizon over the resolved forecasts for target days in the analysis windows at the 14 stations, the models grouped by family: mean absolute error of the daily maximum heat index in °F, mean absolute log error (MALE), the weighted interval score relative to persistence’s (rel. WIS) and 80% coverage.

|  | 1 day |  |  |  | 2 days |  |  |  | 3 days |  |  |  |
| Model | MAE | MALE | rel. WIS | cov. | MAE | MALE | rel. WIS | cov. | MAE | MALE | rel. WIS | cov. |
|---|---|---|---|---|---|---|---|---|---|---|---|---|
| M1 persistence | 2.26 | 0.026 | – | 87 | 3.34 | 0.039 | – | 88 | 4.20 | 0.049 | – | 89 |
| M15 seasonal naive | 5.57 | 0.066 | 2.38 | 84 | 5.57 | 0.066 | 1.63 | 83 | 5.57 | 0.066 | 1.33 | 82 |
| M16 seasonal mean | 8.49 | 0.101 | 3.48 | 57 | 8.49 | 0.101 | 2.41 | 55 | 8.49 | 0.101 | 1.96 | 54 |
| M17 historical mean | 8.22 | 0.098 | 3.40 | 51 | 8.32 | 0.099 | 2.38 | 50 | 8.40 | 0.100 | 1.96 | 49 |
| M2 last change | 3.16 | 0.037 | 1.39 | 85 | 5.65 | 0.066 | 1.72 | 87 | 8.30 | 0.096 | 2.04 | 87 |
| M3 linear short | 2.82 | 0.033 | 1.24 | 87 | 4.95 | 0.058 | 1.50 | 87 | 7.07 | 0.082 | 1.72 | 89 |
| M4 linear long | 2.66 | 0.031 | 1.16 | 86 | 4.45 | 0.052 | 1.29 | 88 | 6.10 | 0.071 | 1.42 | 91 |
| M5 moving mean short | 2.98 | 0.035 | 1.28 | 89 | 3.82 | 0.045 | 1.12 | 89 | 4.45 | 0.052 | 1.05 | 86 |
| M6 moving mean long | 3.76 | 0.044 | 1.60 | 87 | 4.19 | 0.049 | 1.23 | 85 | 4.46 | 0.052 | 1.07 | 84 |
| M7 damped trend long | 2.57 | 0.030 | 1.12 | 86 | 4.12 | 0.048 | 1.21 | 88 | 5.43 | 0.064 | 1.28 | 91 |
| M8 quadratic long | 3.72 | 0.043 | 1.60 | 89 | 7.16 | 0.082 | 2.06 | 90 | 11.51 | 0.131 | 2.64 | 89 |
| M9 theta blend | 2.56 | 0.030 | 1.10 | 88 | 3.47 | 0.041 | 1.03 | 88 | 4.37 | 0.051 | 1.05 | 89 |
| M10 ensemble median | 2.36 | 0.027 | 1.04 | 86 | 3.63 | 0.042 | 1.08 | 89 | 4.67 | 0.055 | 1.11 | 91 |
| M18 ETS simple | 2.28 | 0.027 | 1.01 | 87 | 3.35 | 0.039 | 1.00 | 88 | 4.20 | 0.049 | 1.00 | 89 |
| M19 ETS Holt | 2.28 | 0.027 | 1.02 | 89 | 3.36 | 0.039 | 1.02 | 90 | 4.26 | 0.050 | 1.02 | 91 |
| M20 ETS damped Holt | 2.28 | 0.027 | 1.02 | 89 | 3.36 | 0.039 | 1.02 | 90 | 4.24 | 0.050 | 1.02 | 91 |
| M21 ARIMA (AICc) | 2.61 | 0.030 | 1.15 | 88 | 3.97 | 0.047 | 1.18 | 85 | 5.06 | 0.060 | 1.20 | 81 |
| M22 Theta method | 2.30 | 0.027 | 1.09 | 91 | 3.35 | 0.039 | 1.04 | 91 | 4.21 | 0.049 | 1.01 | 91 |
| M11 ridge | 2.90 | 0.034 | 1.28 | 91 | 3.54 | 0.041 | 1.07 | 90 | 4.15 | 0.049 | 0.99 | 89 |
| M12 random forest | 2.73 | 0.032 | 1.23 | 92 | 4.06 | 0.048 | 1.23 | 88 | 4.88 | 0.057 | 1.20 | 85 |
| M13 gradient boosting | 2.76 | 0.032 | 1.21 | 89 | 3.70 | 0.043 | 1.12 | 91 | 4.34 | 0.051 | 1.06 | 89 |
| M14 k-NN | 2.76 | 0.032 | 1.22 | 89 | 4.32 | 0.051 | 1.28 | 86 | 5.22 | 0.061 | 1.25 | 82 |
| M23 LightGBM | 2.88 | 0.034 | 1.27 | 90 | 4.12 | 0.048 | 1.23 | 88 | 4.96 | 0.058 | 1.20 | 86 |
| M24 extra-trees | 2.65 | 0.031 | 1.17 | 89 | 3.97 | 0.047 | 1.20 | 88 | 4.80 | 0.056 | 1.17 | 85 |
| Champion (winner-take-all) | 2.61 | 0.030 | 1.14 | 86 | 3.88 | 0.045 | 1.14 | 86 | 4.98 | 0.059 | 1.17 | 80 |
| mixture: inverse-squared-error weights | 2.33 | 0.027 | 1.01 | 87 | 3.41 | 0.040 | 1.01 | 88 | 4.19 | 0.049 | 1.00 | 88 |
| mixture: softmax weights | 2.33 | 0.027 | 1.01 | 87 | 3.38 | 0.040 | 1.00 | 87 | 4.15 | 0.049 | 0.99 | 87 |
| mixture: mean of top 3 | 2.46 | 0.029 | 1.08 | 87 | 3.81 | 0.045 | 1.13 | 86 | 4.88 | 0.057 | 1.14 | 81 |
| Median of all 24 | 2.31 | 0.027 | 1.01 | 88 | 3.36 | 0.039 | 1.00 | 87 | 4.15 | 0.049 | 0.99 | 87 |
| Mean of all 24 | 2.46 | 0.029 | 1.06 | 87 | 3.41 | 0.040 | 1.01 | 87 | 4.17 | 0.049 | 1.00 | 87 |
| Comb (mean of ETS simple, Holt, damped) | 2.28 | 0.027 | 1.01 | 88 | 3.36 | 0.039 | 1.01 | 89 | 4.23 | 0.050 | 1.01 | 90 |
| Oracle (best single, hindsight) | 2.27 | 0.026 | 1.00 | 87 | 3.28 | 0.038 | 0.99 | 88 | 4.21 | 0.049 | 1.01 | 87 |

##### Heat over the LA28 Olympic and Paralympic dates

The heat index was also evaluated at the 31 outdoor and covered venues over the Olympic dates on the 2026 calendar, and at the 12 Paralympic venues among them over the Paralympic dates. The station’s daily maximum heat index reached VERIFY on 185 of 527 Olympic venue-days (35%), at 13 venues on 15 of 17 days, and it never reached ACT (the maximum was 100°F). It reached VERIFY on 61 of 156 Paralympic venue-days (39%), at all 12 venues on 10 of 13 days, and it reached ACT once (104°F at Santa Anita Park on 26 August). The two-day forecast flagged 137 and 24 venue-days respectively, and a Weather Service product covered 310 and 63 venue-days (Table A26, Fig. A6). No venue-day reached the smoke level in either window, and none was compound. As for smoke, these counts apply the heat of summer 2026 to the venues and dates of the Games and are not a forecast for 2028. They show that heat, unlike smoke, is to be expected on most days of the Games at the inland venues.

**Table A22.** Heat products of the Weather Service’s Los Angeles/Oxnard (LOX) and San Diego (SGX) offices issued between June and August 2026 that named a station’s zone (53): product, time of issue, period in effect (Pacific daylight time), and the station zones named. Advisories and watches are counted as VERIFY, and warnings as ACT.

| Office | Product | Issued (PDT) | In effect from | Until | Station zones named |
|---|---|---|---|---|---|
| LOX | Heat Advisory | 21 Jun 11:48 | 23 Jun 08:00 | 24 Jun 21:00 | San Gabriel Valley, W San Fernando Valley, E San Fernando Valley, LA inland coast |
| LOX | Heat Advisory | 5 Jul 09:40 | 7 Jul 10:00 | 16 Jul 20:00 | LA beaches, W San Fernando Valley, LA inland coast, San Gabriel Valley, E San Fernando Valley, Palos Verdes |
| SGX | Heat Advisory | 6 Jul 00:09 | 8 Jul 10:00 | 10 Jul 20:00 | Inland Empire |
| LOX | Heat Advisory | 10 Jul 12:30 | 12 Jul 10:00 | 14 Jul 10:00 | W San Fernando Valley, E San Fernando Valley, San Gabriel Valley, LA inland coast |
| LOX | Extreme Heat Warning | 13 Jul 08:38 | 14 Jul 10:00 | 16 Jul 20:00 | W San Fernando Valley, LA inland coast, E San Fernando Valley, San Gabriel Valley |
| SGX | Extreme Heat Warning | 13 Jul 10:37 | 14 Jul 10:00 | 16 Jul 20:00 | Orange inland, Inland Empire |
| SGX | Heat Advisory | 13 Jul 10:37 | 15 Jul 10:00 | 16 Jul 20:00 | Orange coastal |
| SGX | Extreme Heat Warning | 21 Jul 10:23 | 22 Jul 10:00 | 27 Jul 20:00 | Inland Empire |
| LOX | Heat Advisory | 20 Jul 12:26 | 22 Jul 10:00 | 27 Jul 20:00 | LA beaches, E San Fernando Valley, LA inland coast, Palos Verdes, W San Fernando Valley, San Gabriel Valley |
| SGX | Heat Advisory | 20 Jul 12:11 | 22 Jul 10:00 | 27 Jul 20:00 | Inland Empire, Orange coastal, Inland Empire, Orange inland |
| LOX | Extreme Heat Warning | 28 Jul 09:57 | 30 Jul 10:00 | 9 Aug 20:00 | E San Fernando Valley, San Gabriel Valley, LA inland coast, W San Fernando Valley |
| SGX | Extreme Heat Warning | 28 Jul 01:56 | 30 Jul 10:00 | 9 Aug 20:00 | Orange inland, Inland Empire |
| SGX | Heat Advisory | 28 Jul 01:56 | 30 Jul 10:00 | 3 Aug 20:00 | Orange coastal |
| LOX | Heat Advisory | 28 Jul 09:57 | 30 Jul 10:00 | 2 Aug 20:00 | LA beaches, Palos Verdes |
| LOX | Heat Advisory | 2 Aug 20:28 | 3 Aug 10:00 | 9 Aug 20:00 | Palos Verdes, LA inland coast, W San Fernando Valley, E San Fernando Valley, San Gabriel Valley |
| SGX | Heat Advisory | 4 Aug 00:24 | 4 Aug 10:00 | 9 Aug 20:00 | Inland Empire, Orange inland |
| LOX | Heat Advisory | 16 Aug 12:21 | 18 Aug 10:00 | 20 Aug 19:56 | E San Fernando Valley, San Gabriel Valley, W San Fernando Valley |
| SGX | Extreme Heat Warning | 19 Aug 00:58 | 19 Aug 10:00 | 29 Aug 20:00 | Orange inland, Inland Empire |
| SGX | Heat Advisory | 18 Aug 11:56 | 19 Aug 10:00 | 20 Aug 20:00 | Inland Empire |
| SGX | Heat Advisory | 21 Aug 12:23 | 22 Aug 10:00 | 29 Aug 20:00 | Orange inland, Inland Empire, Inland Empire, Orange inland, Orange coastal |
| LOX | Heat Advisory | 22 Aug 14:25 | 23 Aug 10:00 | 29 Aug 20:00 | W San Fernando Valley, E San Fernando Valley, San Gabriel Valley, LA beaches, Palos Verdes, LA inland coast, LA beaches, Palos Verdes, LA inland coast, W San Fernando Valley, E San Fernando Valley, San Gabriel Valley |
| LOX | Extreme Heat Warning | 24 Aug 12:44 | 25 Aug 10:00 | 28 Aug 20:00 | Palos Verdes, LA beaches, LA inland coast, W San Fernando Valley, E San Fernando Valley, San Gabriel Valley |

**Table A23.** The heat record by window: station-days, station-days at or above VERIFY and ACT, days with at least one station at or above VERIFY, the maximum heat index, the two-day forecast’s flags, hits, and misses, and station-days under a Weather Service product.

| Window | station-days | ≥VERIFY | ACT | days with heat | max HI | flags | hits | misses | product days |
|---|---|---|---|---|---|---|---|---|---|
| World Cup, 11 June–19 July | 546 | 73 | 1 | 17 of 39 | 103 | 36 | 25 | 48 | 137 |
| Olympic dates, 14–30 July | 238 | 109 | 1 | 17 of 17 | 103 | 80 | 67 | 42 | 139 |
| Paralympic dates, 15–27 August | 182 | 110 | 10 | 13 of 13 | 108 | 79 | 78 | 32 | 98 |
| All analysis days | 882 | 252 | 11 | 41 of 63 | 108 | 170 | 150 | 102 | 333 |

**Table A24.** Exposed site-days (outdoor and covered venues and fan zones) by window: site-days, site-days with heat at or above VERIFY at the station, with smoke at or above the sensitive-groups level in the cell, with either and with both, and the joint forecast’s flags, hits, false alarms, and misses.

| Window | site-days | heat ≥VERIFY | smoke ≥VERIFY | either | both | joint flags | hits | false | misses |
|---|---|---|---|---|---|---|---|---|---|
| World Cup, 11 June–19 July | 1599 | 123 | 12 | 135 | 0 | 65 | 38 | 27 | 97 |
| Olympic dates, 14–30 July | 697 | 241 | 0 | 241 | 0 | 176 | 146 | 30 | 95 |
| Paralympic dates, 15–27 August | 533 | 280 | 0 | 280 | 0 | 170 | 170 | 0 | 110 |
| All analysis days | 2583 | 559 | 12 | 571 | 0 | 358 | 318 | 40 | 253 |

**Table A25.**
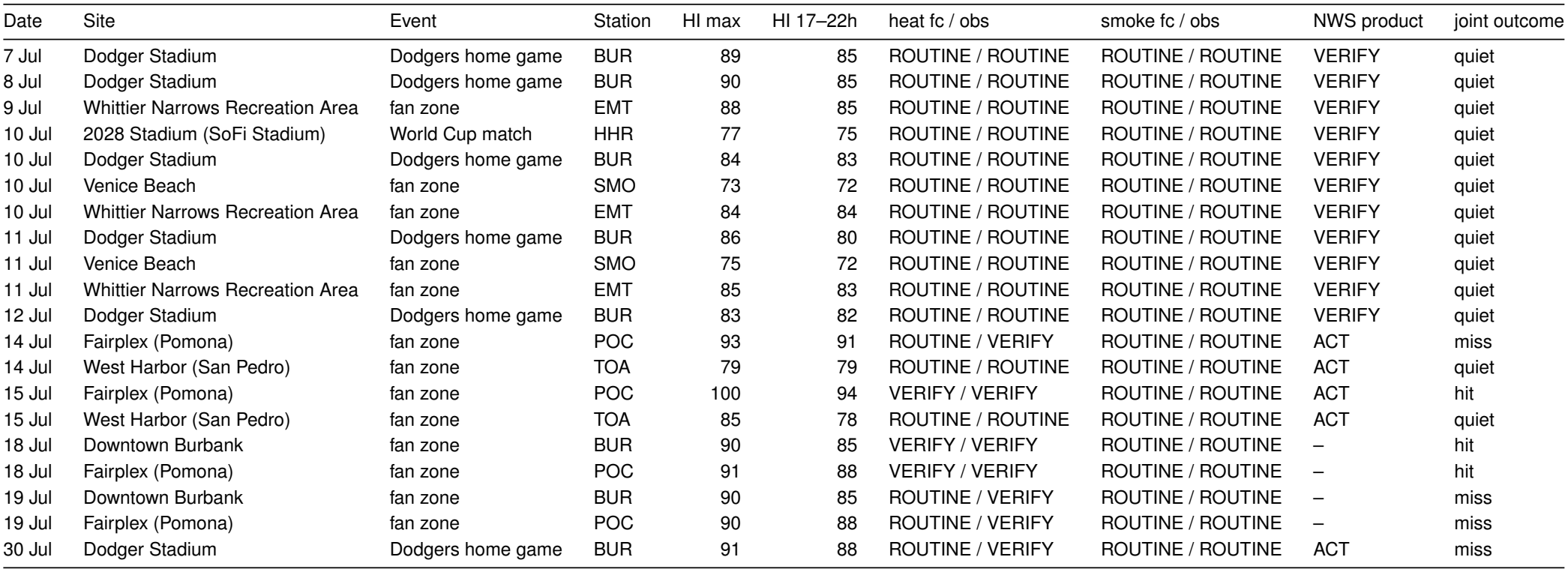
Event days at or above VERIFY for heat or smoke, flagged by the joint forecast or under a Weather Service product: station, daily maximum heat index and the maximum over 17:00–22:00, heat and smoke bands forecast and observed, the product in effect, and the joint outcome.

| Date | Site | Event | Station | HI max | HI 17–22h | heat fc / obs | smoke fc / obs | NWS product | joint outcome |
|---|---|---|---|---|---|---|---|---|---|
| 7 Jul | Dodger Stadium | Dodgers home game | BUR | 89 | 85 | ROUTINE / ROUTINE | ROUTINE / ROUTINE | VERIFY | quiet |
| 8 Jul | Dodger Stadium | Dodgers home game | BUR | 90 | 85 | ROUTINE / ROUTINE | ROUTINE / ROUTINE | VERIFY | quiet |
| 9 Jul | Whittier Narrows Recreation Area | fan zone | EMT | 88 | 85 | ROUTINE / ROUTINE | ROUTINE / ROUTINE | VERIFY | quiet |
| 10 Jul | 2028 Stadium (SoFi Stadium) | World Cup match | HHR | 77 | 75 | ROUTINE / ROUTINE | ROUTINE / ROUTINE | VERIFY | quiet |
| 10 Jul | Dodger Stadium | Dodgers home game | BUR | 84 | 83 | ROUTINE / ROUTINE | ROUTINE / ROUTINE | VERIFY | quiet |
| 10 Jul | Venice Beach | fan zone | SMO | 73 | 72 | ROUTINE / ROUTINE | ROUTINE / ROUTINE | VERIFY | quiet |
| 10 Jul | Whittier Narrows Recreation Area | fan zone | EMT | 84 | 84 | ROUTINE / ROUTINE | ROUTINE / ROUTINE | VERIFY | quiet |
| 11 Jul | Dodger Stadium | Dodgers home game | BUR | 86 | 80 | ROUTINE / ROUTINE | ROUTINE / ROUTINE | VERIFY | quiet |
| 11 Jul | Venice Beach | fan zone | SMO | 75 | 72 | ROUTINE / ROUTINE | ROUTINE / ROUTINE | VERIFY | quiet |
| 11 Jul | Whittier Narrows Recreation Area | fan zone | EMT | 85 | 83 | ROUTINE / ROUTINE | ROUTINE / ROUTINE | VERIFY | quiet |
| 12 Jul | Dodger Stadium | Dodgers home game | BUR | 83 | 82 | ROUTINE / ROUTINE | ROUTINE / ROUTINE | VERIFY | quiet |
| 14 Jul | Fairplex (Pomona) | fan zone | POC | 93 | 91 | ROUTINE / VERIFY | ROUTINE / ROUTINE | ACT | miss |
| 14 Jul | West Harbor (San Pedro) | fan zone | TOA | 79 | 79 | ROUTINE / ROUTINE | ROUTINE / ROUTINE | ACT | quiet |
| 15 Jul | Fairplex (Pomona) | fan zone | POC | 100 | 94 | VERIFY / VERIFY | ROUTINE / ROUTINE | ACT | hit |
| 15 Jul | West Harbor (San Pedro) | fan zone | TOA | 85 | 78 | ROUTINE / ROUTINE | ROUTINE / ROUTINE | ACT | quiet |
| 18 Jul | Downtown Burbank | fan zone | BUR | 90 | 85 | VERIFY / VERIFY | ROUTINE / ROUTINE | – | hit |
| 18 Jul | Fairplex (Pomona) | fan zone | POC | 91 | 88 | VERIFY / VERIFY | ROUTINE / ROUTINE | – | hit |
| 19 Jul | Downtown Burbank | fan zone | BUR | 90 | 85 | ROUTINE / VERIFY | ROUTINE / ROUTINE | – | miss |
| 19 Jul | Fairplex (Pomona) | fan zone | POC | 90 | 88 | ROUTINE / VERIFY | ROUTINE / ROUTINE | – | miss |
| 30 Jul | Dodger Stadium | Dodgers home game | BUR | 91 | 88 | ROUTINE / VERIFY | ROUTINE / ROUTINE | ACT | miss |

**Table A26.** Heat and smoke over the LA28 Olympic dates (outdoor and covered venues) and the Paralympic dates (Paralympic venues) on the 2026 calendar.

|  | Olympic dates (14–30 July) | Paralympic dates (15–27 August) |
|---|---|---|
| Venues (outdoor or covered) | 31 | 12 |
| Venue-days | 527 | 156 |
| Venue-days with heat index ≥ 90 at the nearest station | 185 | 61 |
| of which ≥ 103 | 0 | 1 |
| Venues with at least one such day | 13 | 12 |
| Days with at least one such venue | 15 | 10 |
| Venue-days flagged by the two-day heat forecast | 137 | 24 |
| Venue-days under an NWS heat product | 310 | 63 |
| Venue-days with smoke ≥ sensitive groups | 0 | 0 |
| Venue-days with both | 0 | 0 |
| Maximum heat index at a venue’s station | 100 | 104 |

##### Heat: a sensitivity analysis with an estimated wet-bulb globe temperature

The airport record cannot give a WBGT, because it has no measure of radiant heat and, as retrieved for this pipeline, no wind. It can, however, give a lower and an upper estimate, and each hourly observation was therefore evaluated twice (code/07_wbgt_sensitivity.py). The first estimate is for full shade.

The form of the WBGT for indoors and for shade, 0.7 *T*_nwb_ + 0.3 *T*_g_ (166, 167), was computed with the psychrometric wet-bulb temperature for the wick and a globe at air temperature. This estimate needs no assumption about sun or wind, and it is a lower bound. The second estimate is for the sun. The natural wet-bulb and globe temperatures came from the heat-balance model of Liljegren et al. (168), the method recommended for estimating outdoor WBGT from weather data (167), under a cloudless sky (the Haurwitz clear-sky irradiance (169) at the station’s position and the time of the observation) and a wind of 2 m/s at 2 m, with 1 and 4 m/s as its range. The cloudless sky gives an upper bound on the solar load, which the marine layer can only reduce, and the wind is an assumption. Pressure was set to 1,013 mb, and a value of 963 mb changes a daily maximum by at most 0.2°C. Our implementation of the model reproduces the authors’ program within 0.02°C on 1,008 test cases. Daily maxima were formed as for the heat index and counted at three reference levels: 25°C and 28°C, the limits for unacclimatized and for acclimatized workers at moderate work, and 30°C, the limit for acclimatized workers at light work, in the table that OSHA adapts from the NIOSH criteria (166, 170). Above 28°C the American College of Sports Medicine advises that canceling or rescheduling continuous competitive events be considered (171). The international federations have no common limit (50).

Over the 882 station-days of the windows, the median daily maximum was 22.7°C in full shade and 27.4°C in the sun (Table A27, Fig. A7). The sun added a median of 4.7°C to the estimate for the same day (range 3.1 to 5.1), and the wind changed it by a median of 2.9°C between 4 and 1 m/s. In the sun the estimate reached 28°C on 376 of the station-days (43%), against the 252 that were at or above VERIFY by the heat index. It did so on all of those, and on 124 of the 630 station-days (20%) that the heat index placed in ROUTINE. That last count is 10 at 4 m/s and 313 at 1 m/s. In full shade the estimate reached 28°C on 5 station-days. At the venues, 305 of the 527 Olympic venue-days (58%) and 110 of the 156 Paralympic venue-days (71%) reached 28°C in the sun, where the heat index reached VERIFY on 185 and 61, and none did in full shade. The largest estimate in the sun was 32.9°C (Chino, 27 August, with a heat index of 104°F).

Three conclusions follow. First, the two indices rank the station-days similarly (rank correlation 0.97 between the daily maximum heat index and the estimate in the sun). The choice of index therefore changes where the threshold falls much more than it changes the order of the days. Second, exposure changes the value more than the choice of index does. By this estimate, a person in the sun and a person in the shade at the same place differ by a median of 4.7°C of WBGT. The heat-index bands describe the person in the shade and understate the heat stress of the person in the sun, as was said where the index was introduced; the analysis gives the size of the difference. Third, the estimate cannot be used to set a band. Between full shade and the sun in a light wind, the count at 28°C ranges from 5 to 565 station-days. The estimate also uses the air at the station for the air at the venue, so it does not include the surfaces of a stadium or the surrounding city. The WBGT has to be measured where people are. The IOC’s consensus statement asks that, where the historical record suggests a risk of extreme heat, the parameters that the federations use be monitored on the field of play, at least hourly, over the competition period of every year from the award of the Games (50). For Los Angeles, the summer of 2027 is the last before the Games. The forecasts of this section were not rerun on the estimate, and the bands remain those of the heat index.

**Fig. A6.**
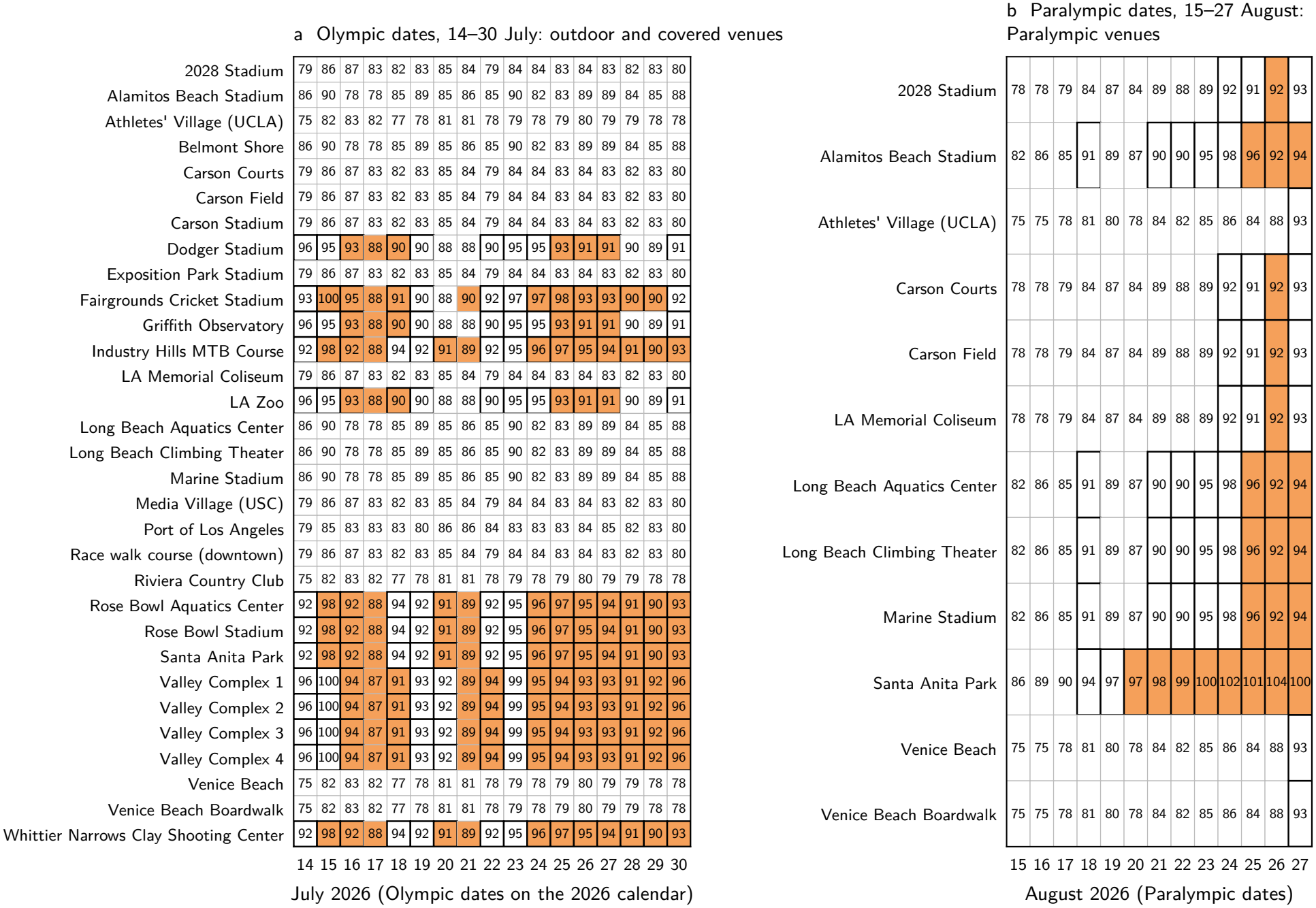
(*a*) LA28 outdoor and covered venues *×* days of the Olympic window and (*b*) the Paralympic venues among them *×* days of the Paralympic window, on the 2026 calendar: band of the two-day-ahead heat forecast (fill), band of the outcome (outline) and the observed daily maximum heat index at the venue’s station.

##### Limitations and next steps

A forecast that extrapolates the monitors cannot anticipate a fire that starts within its lead time, or an emission that is scheduled and not yet observed. The forecast therefore missed the onset of both episodes by construction, and the district’s advisories, which are based on the fire report and the calendar, gave the earlier warning. The next step is to use the advisories, together with the NOAA HMS smoke polygons and a transport forecast (HRRR-Smoke), as predictors and as the signal for reconciliation. The escalation rule, which lets a wide interval raise the alert, is a rule on the width of the interval and not on risk. Under it every episode was followed by a week of standing alerts. It should be replaced by a rule on the probability of exceedance at the owner’s cost–loss ratio (Section A4). The daily mean understates the exposure of an evening event. On 4 July the advisory expected hazardous hours after dark, while the daily means at the venues were Moderate to Unhealthy for Sensitive Groups. The product for venues should therefore be built on the hourly grids of the archive over the hours of the event. A plume from fireworks or a fire is short and intense. AirNow’s hourly NowCast is designed for current conditions, and where corrected low-cost sensors are dense they can follow a plume through a community (119); both are closer to the exposure of an evening event than a 24-h mean is. The AQI is also a measure of particle mass and gives no information about composition. Fires that burn structures emit metals, volatile organic compounds, and polycyclic aromatic hydrocarbons that fires in biomass largely do not (119), and during the Los Angeles fires of January 2025 the lead in PM_2.5_ rose about 110-fold over the level of the days before (163). A value below the sensitive-groups level after a structure fire, as after the Boyle Heights fire in this record, therefore does not show that the air was safe. AirNow values are preliminary. The event list is partial (the full Dodgers home schedule and the summer’s concerts should replace the documented dates), and the venue settings are assigned by hand from the venue plan. The bands are the AQI categories, which are set for the general population and sensitive groups and not for athletes exerting themselves outdoors, for whom some federations use lower thresholds. A person exercising can take in 10 to 20 times the air of a person at rest. Children are more active outdoors and inhale more air for their body weight, and all children are to be counted as a sensitive group when the AQI is interpreted (119). The IOC’s consensus group has reviewed air quality and athletes’ respiratory health with the Los Angeles Games of 2028 in view (172). An owner of athlete or youth events may therefore set VERIFY below 101, and the record shows what that would cost: 69% of the Los Angeles location-days of the windows were Moderate, so a VERIFY at that category would have been in effect on most days. The organizer and the county set the thresholds. Nine LA28 venues outside the region are forecast with the others and not otherwise reported. The heat pipeline uses stations and not a grid, so a venue’s heat is that of its nearest airport, which is up to 17.9 km away and, for the downtown venues, on the other side of the coastal gradient. The gridded hourly temperature and dew point of the Real-Time Mesoscale Analysis at 2.5 km, requested from the pipeline’s data partner, would place every venue in its own cell. The Weather Service’s gridded forecast and its HeatRisk product are the model family that the pipeline should use in place of the extrapolations, which serve here as a baseline. The heat index is a value for shade. The sensitivity analysis above puts bounds on what the sun adds and does not measure it: wind and sky cover from the same stations would narrow the bounds, and WBGT measured at the venues would replace them. The daily maximum is not the exposure of an evening event, and the categories are set for the general public and not for athletes or for spectators standing in the sun. The organizer, the venue medical lead, and the county set the thresholds. The two forecast offices define the zones that the products name, and a station is matched to its zone by name, with the coastal stations matched to both the beach and the inland-coast zones.

**Table A27.** Estimated daily maximum WBGT (°C) over the analysis windows: station-days, and Olympic and Paralympic venue-days evaluated at the venue’s station, with a daily maximum at or above each reference level, and the median and the maximum, in full shade and in the sun under a cloudless sky at the wind speed shown (at 2 m). The estimate gives bounds on the WBGT under the stated assumptions and is not a measurement.

|  | daily maximum at or above |  |  |  |  |
|  | 25°C | 28°C | 30°C | median | maximum |
|---|---|---|---|---|---|
| All station-days (882) |  |  |  |  |  |
| full shade | 177 | 5 | 0 | 22.7 | 28.4 |
| sun, wind 4 m/s | 575 | 215 | 45 | 26.2 | 31.7 |
| sun, wind 2 m/s | 681 | 376 | 143 | 27.4 | 32.9 |
| sun, wind 1 m/s | 831 | 565 | 327 | 29.0 | 34.5 |
| Heat index below 90°F (630) |  |  |  |  |  |
| full shade | 0 | 0 | 0 | 21.6 | 24.9 |
| sun, wind 2 m/s | 429 | 124 | 0 | 26.3 | 29.6 |
| Heat index 90°F or more (252) |  |  |  |  |  |
| full shade | 177 | 5 | 0 | 25.5 | 28.4 |
| sun, wind 2 m/s | 252 | 252 | 143 | 30.1 | 32.9 |
| Olympic dates, venue-days (527) |  |  |  |  |  |
| full shade | 122 | 0 | 0 | 23.6 | 27.1 |
| sun, wind 2 m/s | 527 | 305 | 95 | 28.4 | 31.7 |
| Paralympic dates, venue-days (156) |  |  |  |  |  |
| full shade | 53 | 0 | 0 | 24.2 | 27.9 |
| sun, wind 2 m/s | 156 | 110 | 40 | 28.8 | 32.0 |

**Fig. A7.**
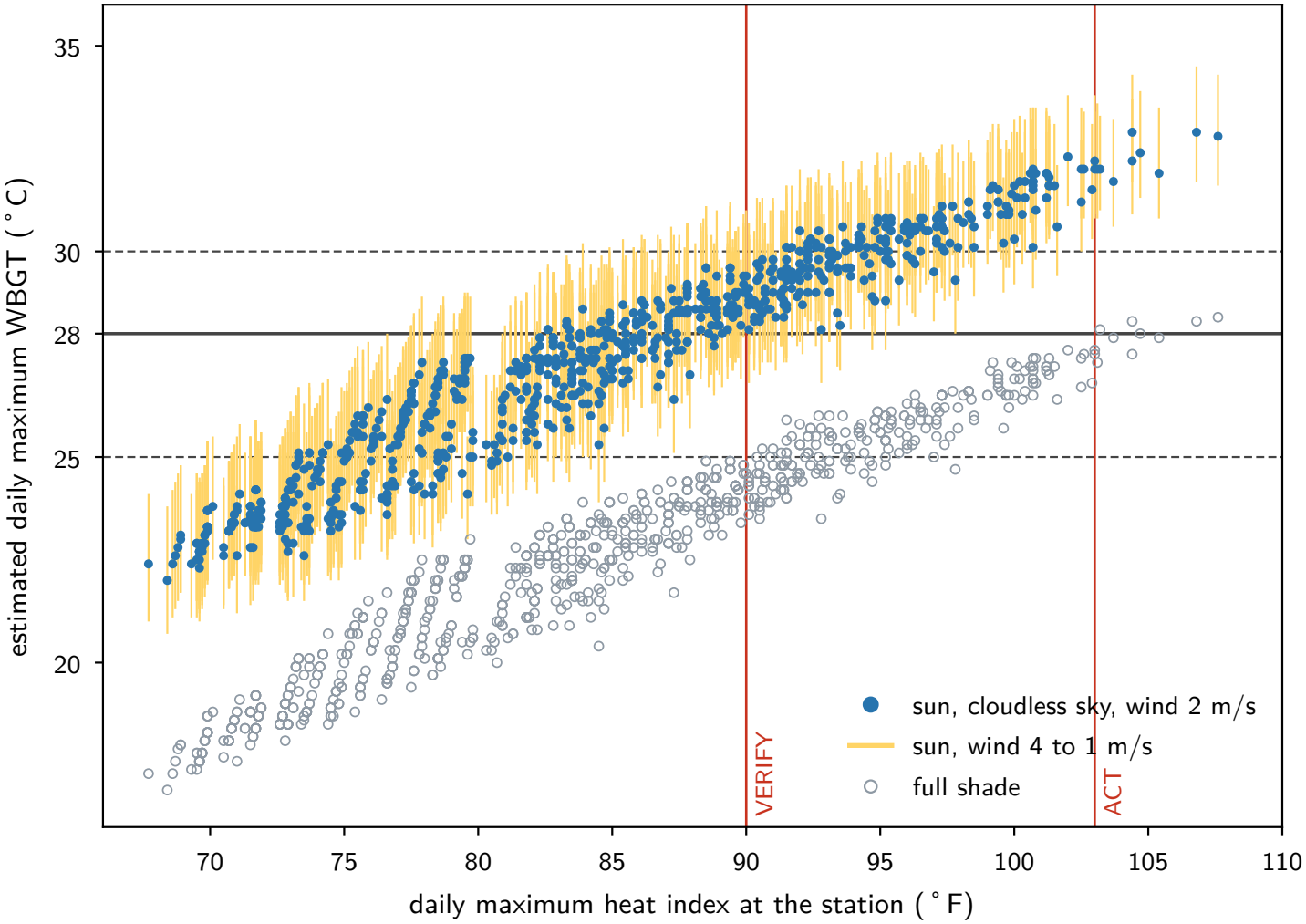
Estimated daily maximum WBGT against the daily maximum heat index for the 882 station-days of the analysis windows: in the sun under a cloudless sky with a wind of 2 m/s (filled circles; the bar spans winds of 4 to 1 m/s) and in full shade (open circles). Horizontal lines mark the reference levels of 25, 28, and 30°C, and vertical lines the heat-index bands.

### A8. Norovirus case study: data, methods, and results

This section documents the pipeline that produces Fig. 5 of the main text. The code writes the numbers of the norovirus section of the main text and of this section into tex/numbers.tex and tex/tab_*.tex. The exceptions, typed by hand and checked against the pipeline’s outputs, are the thresholds, concentrations, and episode dates at Hyperion that are quoted below. The pipeline NORO26_Retrospective has the layout of WC26_Retrospective and HEAT26_Retrospective and is rebuilt from the raw input by the same command in under an hour on two cores, most of it for the runs of the engine. Every adjustable assumption is in code/config.yaml with a comment that gives its source. The analysis uses the same calendar as the other two case studies. The record is kept for the weeks of 2025 and 2026 and is reported for the weeks that contain the World Cup matches (8 June–13 July), the LA28 Olympic dates (13–27 July), and the Paralympic dates (10–24 August), with each week labeled by its Monday.

**Table A28.** Inputs to the norovirus pipeline. data/PROVENANCE.md lists every derived file with the script that wrote it and its hash.

| File (data/) | Content and use | Access |
|---|---|---|
| raw/cdph_nov_gii_socal.csv (54) | Every norovirus GII sample of the six plants in the state’s wastewater surveillance dataset (the Cal-SuWers network in the NWSS format): site, facility, county, population served, collection date, the norovirus GII concentration and the PMMoV concentration in gene copies per gram of dry solids, the limit of detection, and the quality flags; 3,525 rows from 12 December 2022 to 21 October 2026, pulled on 27 October 2026 by code/00_fetch_data.py. | California Open Data Por-tal, CC BY, no account |
| external/counties.json | County boundaries for the pipeline’s map of the plants, copied from the smoke pipeline. | with the repository |
| code/config.yaml | The plants with their site identifiers, the common calendar, the engine’s parameters, the band rule and its sensitivities, and the windows. | in repository |

#### Data

##### The source and the plants

The California Department of Public Health publishes the state’s wastewater surveillance data as an open dataset in the format of the national system (54), with one row per sample and target, in a datastore that answers SQL queries. The fetch script requests the rows with pcr_target = ‘nov gii’ at each plant’s site identifier. The norovirus GII rows of Southern California are measurements by the WastewaterSCAN laboratory (Verily) on the solids of the plants’ influent (173). They are the same data that the WastewaterSCAN dashboard shows, in copies per gram of dry solids, with the PMMoV concentration in the field hum_frac_mic_conc. Six plants of the region reported norovirus GII through October 2026 and are included in the analysis (Table A29): in Los Angeles County, the Hyperion Water Reclamation Plant and the A. K. Warren Water Resource Facility in Carson, which together treat the wastewater of most of the county’s population; Point Loma in San Diego; the Inland Empire Utilities Agency’s Regional Plant 1 in Ontario; the Riverside plant; and the Valley Sanitary District’s plant in Indio, which has the smallest sewershed. The region’s other series ended in 2023 or 2024 and are not used: the three Laguna Niguel sites (the only ones in Orange County), Lancaster, Redlands, Oxnard, Camarillo, South San Diego, and a sub-sewershed series at Los Angeles International Airport of 23 samples in the spring of 2023, which is the one precedent in the dataset for sampling below the level of a plant. No sample in the data is flagged by the program or is at or below the limit of detection. An extraction of the rows of the two Los Angeles County plants, made independently from the same portal (C. Sinai, 27 October 2026; 525 samples, 1 January 2025 to 16 September 2026), matches our data row for row, and the PMMoV ratio and the dashboard’s five-sample trimmed average are reproduced from it (code/06_crosscheck_extraction.py).

##### From samples to weekly series

The common calendar runs from the week of 23 January 2023, the first Monday on which every plant has a sample (Riverside begins on 25 January 2023), to the week of 12 October 2026, the last complete week in the data: 195 weeks and 3,429 samples, three a week at a typical plant. The weekly value is the median of the week’s samples on the log scale, back-transformed, and the forecast treats it as the plant’s level for the week. A value at or below the limit of detection would be replaced by half the plant’s smallest positive value, but no such value occurs in the data. A week without a sample is filled by log-linear interpolation between its neighbors and flagged, and filled weeks are never scored as outcomes. 5 weeks are filled, all of them at Ontario. The PMMoV-normalized series is the norovirus concentration divided by the PMMoV concentration and scaled by 10^6^. It is the measure that the dashboard plots and that the county’s analysts use, and it is built in the same way and kept as a variant. The dashboard’s centered trimmed average over five samples is not used, because the weekly median serves the same purpose at weekly resolution. The analysis period is the target weeks from 6 January 2025 to 12 October 2026, 93 per plant. The year before it is the selection period, on which the decision forecast is chosen.

**Table A29.** The six plants: county, population served (millions), samples and weeks in the common calendar, and over the analysis period the weeks at or above VERIFY and ACT by the thresholds of the issue week, the weeks the two-week-ahead forecast flagged, and its hits, false alarms, and misses.

| Plant | County | served | samples | weeks | ≥VERIFY | ACT | flags | hits | false | misses |
|---|---|---|---|---|---|---|---|---|---|---|
| Hyperion Water Reclamation Plant | Los Angeles | 4.00 M | 575 | 93 | 15 | 7 | 17 | 10 | 7 | 5 |
| A. K. Warren Water Resource Facility (JWPCP), Carson | Los Angeles | 3.50 M | 582 | 93 | 22 | 11 | 21 | 18 | 3 | 4 |
| Point Loma Wastewater Treatment Plant, San Diego | San Diego | 2.20 M | 548 | 93 | 17 | 7 | 17 | 12 | 5 | 5 |
| IEUA Regional Plant 1, Ontario | San Bernardino | 0.89 M | 556 | 93 | 24 | 15 | 25 | 22 | 3 | 2 |
| Riverside Water Quality Control Plant | Riverside | 0.35 M | 582 | 93 | 18 | 11 | 22 | 15 | 7 | 3 |
| Valley Sanitary District, Indio | Riverside | 0.09 M | 586 | 93 | 21 | 13 | 22 | 18 | 4 | 3 |

##### Forecasting scheme and skill

The engine of the smoke and heat pipelines runs unchanged on each plant’s weekly series as a level series (code/level_engine.py, copied), with the week as its step and the year as its seasonal period. It runs the twenty-four models of Section A6 on *z* = log(1 + *y*), where *y* is the weekly median concentration, at horizons of one to three weeks and at every issue week from the tenth week of each series, and the errors are absolute log errors. The baselines are M1 persistence, M15 seasonal naive (the same week a year earlier), M16 seasonal mean, and M17 the historical mean. The extrapolators M2–M10 use the short (3) and long (8) week windows, with the slopes clipped to *±*0.6 per week on the log scale. The classical models M18–M22 are fitted on *z*_0_, …, *z*_*t*_ once twelve weeks exist; the order of the ARIMA model is re-selected every four weeks, and Theta is deseasonalized at the annual period once two years exist and the seasonality test passes. The learners M11–M14, M23, and M24 are trained on the pooled resolved forecasts of all plants and refitted every week. Their features are the level, the last change, the deviations from the window means, the slopes, the distance to the window maximum, the horizon, and the week of the year, which takes the place of the day of the week in the daily pipelines and allows the learners to learn the season. No forecast exceeds five times the largest value seen so far at the plant. At every (plant, horizon, issue) the champion is the model with the lowest mean absolute log error over its last 20 resolved forecasts. The three mixtures, the median and the mean of the twenty-four, Comb, and the hindsight oracle are formed from the same scores. Intervals are 50% and 80% conformal intervals, with the adaptive variant at 80% (148); they are audited against the realized value (37), and the weighted interval score is computed on *z*. Nothing at issue week *t* uses a sample after week *t*. The two-week horizon is the lead time of outbreak readiness: inspections, hygiene messaging, and staffing.

The decision layer uses one issued forecast, selected out of sample as in the other pipelines. Among the six combinations and persistence, it is the one with the lowest mean absolute log error at two weeks over the targets of 2024, before any target of the analysis period is seen. The forecast selected was the softmax-weighted mixture of the twenty-four models (0.397, ahead of the error-weighted mixture of the twenty-four models (0.398), the mean of the twenty-four models (0.399), the median of the twenty-four models (0.400), persistence (0.418), the mean of the three best models (0.421) and the champion of the twenty-four models (0.427); 318 forecasts). Over the analysis period, with 558 forecasts per model, its mean absolute log error at two weeks was 0.41 against 0.46 for persistence, 0.42 for the champion, and 0.39 for the oracle. It was 0.38 against 0.43 at one week and 0.43 against 0.49 at three weeks. It was more accurate than persistence on 60% of forecasts, its WIS was 0.88 of that of persistence, and its intervals covered 78% of outcomes at 80% (78% with the adaptive intervals) and 48% at 50% (Table A30). The best single model at two weeks is M13 (gradient boosting) at 0.39, the best classical model is M18 (ETS simple) at 0.42, and Comb, the mean of the three exponential smoothing models, reaches 0.42. The champion was a learner in 68% of the plant-weeks, a classical model in 10%, an extrapolator in 18%, and a baseline in 4%, and the most frequent champion was M13 (gradient boosting) (19%). The seasonal naive forecast, the same week a year earlier, scores 0.81, far worse than persistence. The sewershed varies more from year to year than from week to week, which is why the thresholds of the next subsection are set from the plant’s recent record and not from the calendar. On the PMMoV-normalized variant the same selection gives 0.36 against 0.40 for persistence.

##### Activity bands and scoring

Norovirus concentrations differ between plants because of the assay, the solids, and the sewershed, so the bands are defined relative to each plant’s own record. At issue week *t* the VERIFY threshold is the 75th percentile and the ACT threshold the 90th percentile of the plant’s weekly medians over the preceding 52 weeks. The issue week is excluded, and at least 20 weeks of history are required. The rule is similar in intent to the dashboard’s low, medium, and high categories. The forecast’s band is the band of the point forecast two weeks ahead under the thresholds of the issue week. The outcome is the band of the realized weekly median under the same thresholds. The pair gives a hit (both at VERIFY or above), a false alarm, a miss, or a quiet week, and a filled week is not scored. According to the HSOC’s notes, the owners are the county’s environmental health and acute communicable disease programs and the venue operators; the Games organizer receives the brief, and public health advises on messaging.

A rule based on the preceding year compares the summer with the winter. Norovirus in the region’s sewersheds peaks between December and March, and the 75th percentile of a year that contains that peak is far above the levels of summer.

**Table A30.** Skill by model and horizon over the resolved forecasts for target weeks of the analysis period at the six plants, the models grouped by family: mean absolute log error, the weighted interval score relative to persistence’s (rel. WIS), and 80% coverage (static / adaptive).

|  | 1 week |  |  | 2 weeks |  |  | 3 weeks |  |  |
| Model | MALE | rel. WIS | cov. | MALE | rel. WIS | cov. | MALE | rel. WIS | cov. |
|---|---|---|---|---|---|---|---|---|---|
| M1 persistence | 0.43 | – | 75 | 0.46 | – | 77 | 0.49 | – | 78 |
| M15 seasonal naive | 0.81 | 1.86 | 72 | 0.81 | 1.76 | 73 | 0.81 | 1.65 | 73 |
| M16 seasonal mean | 0.63 | 1.44 | 81 | 0.63 | 1.36 | 81 | 0.63 | 1.28 | 82 |
| M17 historical mean | 0.79 | 1.78 | 72 | 0.80 | 1.69 | 73 | 0.80 | 1.60 | 73 |
| M2 last change | 0.64 | 1.47 | 77 | 0.93 | 1.99 | 75 | 1.24 | 2.47 | 76 |
| M3 linear short | 0.54 | 1.28 | 73 | 0.73 | 1.59 | 74 | 0.92 | 1.87 | 76 |
| M4 linear long | 0.44 | 1.04 | 76 | 0.49 | 1.08 | 77 | 0.56 | 1.14 | 79 |
| M5 moving mean short | 0.38 | 0.89 | 75 | 0.42 | 0.92 | 78 | 0.47 | 0.96 | 78 |
| M6 moving mean long | 0.46 | 1.06 | 78 | 0.51 | 1.11 | 80 | 0.57 | 1.14 | 80 |
| M7 damped trend long | 0.44 | 1.03 | 75 | 0.48 | 1.05 | 77 | 0.53 | 1.08 | 79 |
| M8 quadratic long | 0.49 | 1.16 | 77 | 0.70 | 1.51 | 78 | 0.94 | 1.91 | 80 |
| M9 theta blend | 0.40 | 0.91 | 75 | 0.43 | 0.93 | 76 | 0.46 | 0.95 | 80 |
| M10 ensemble median | 0.43 | 1.01 | 76 | 0.47 | 1.03 | 77 | 0.51 | 1.03 | 78 |
| M18 ETS simple | 0.38 | 0.89 | 75 | 0.42 | 0.92 | 76 | 0.46 | 0.95 | 79 |
| M19 ETS Holt | 0.38 | 0.89 | 78 | 0.42 | 0.93 | 79 | 0.47 | 0.96 | 83 |
| M20 ETS damped Holt | 0.38 | 0.89 | 78 | 0.42 | 0.93 | 78 | 0.47 | 0.96 | 80 |
| M21 ARIMA (AICc) | 0.38 | 0.89 | 81 | 0.43 | 0.92 | 79 | 0.46 | 0.95 | 82 |
| M22 Theta method | 0.38 | 0.89 | 75 | 0.42 | 0.92 | 76 | 0.47 | 0.95 | 79 |
| M11 ridge | 0.39 | 0.89 | 76 | 0.41 | 0.88 | 80 | 0.43 | 0.88 | 83 |
| M12 random forest | 0.37 | 0.85 | 79 | 0.40 | 0.87 | 80 | 0.42 | 0.86 | 84 |
| M13 gradient boosting | 0.37 | 0.86 | 77 | 0.39 | 0.85 | 79 | 0.42 | 0.85 | 82 |
| M14 k-NN | 0.37 | 0.86 | 76 | 0.40 | 0.86 | 80 | 0.42 | 0.86 | 85 |
| M23 LightGBM | 0.37 | 0.86 | 78 | 0.40 | 0.87 | 80 | 0.43 | 0.87 | 81 |
| M24 extra-trees | 0.36 | 0.84 | 77 | 0.39 | 0.85 | 79 | 0.42 | 0.85 | 84 |
| Champion (winner-take-all) | 0.39 | 0.91 | 75 / 79 | 0.42 | 0.91 | 78 / 80 | 0.46 | 0.94 | 80 / 80 |
| mixture: inverse-squared-error weights | 0.37 | 0.87 | 77 / 79 | 0.41 | 0.88 | 78 / 78 | 0.43 | 0.88 | 82 / 79 |
| mixture: softmax weights | 0.38 | 0.87 | 77 / 79 | 0.41 | 0.88 | 78 / 78 | 0.43 | 0.88 | 80 / 79 |
| mixture: mean of top 3 | 0.38 | 0.89 | 75 / 79 | 0.41 | 0.90 | 78 / 79 | 0.44 | 0.90 | 83 / 79 |
| Median of all 24 | 0.37 | 0.87 | 76 / 78 | 0.41 | 0.89 | 77 / 79 | 0.44 | 0.90 | 80 / 79 |
| Mean of all 24 | 0.38 | 0.87 | 77 / 79 | 0.41 | 0.88 | 78 / 79 | 0.43 | 0.89 | 81 / 79 |
| Comb (mean of ETS simple, Holt, damped) | 0.38 | 0.89 | 77 / 79 | 0.42 | 0.92 | 78 / 78 | 0.47 | 0.96 | 80 / 78 |
| Oracle (best single, hindsight) | 0.36 | 0.84 | 76 / 79 | 0.39 | 0.85 | 79 / 79 | 0.40 | 0.84 | 83 / 80 |

At Hyperion the VERIFY threshold was 11.3–11.4 million copies per gram through June, July, and August 2026, and the ACT threshold was 15.3 million, while the weekly medians ranged from 1.4 to 6.9 million. The thresholds are therefore nearly constant through the summer and do not fall with the concentrations, and a flag in July requires a rise to winter levels. This rule answers one question, that of an owner who wants to know whether the sewershed has reached the levels at which the winter’s outbreaks occur. A second question is whether the sewershed is departing from its own summer baseline. The same percentiles over the preceding 13 weeks answer it; at Hyperion the VERIFY threshold under this rule falls from 15.8 million in early June 2026 to 5.1 million at the end of August. Both rules are reported, with two further sensitivity analyses: the plant’s percentiles over 2023–2024 held fixed, and the escalation rule of the other pipelines, under which the upper 80% bound raises the band (Table A31). The choice among them is a cost–loss choice for the owners to make. With the exceedance as the event, the flag has positive relative value for cost–loss ratios between 0.05 and 0.77 under the preceding year, 0.11 and 0.69 under the preceding quarter, 0.05 and 0.73 under the fixed percentiles, and 0.006 and 0.54 under the escalation rule (Section A5).

##### The record over 2025–2026 and the weeks of the Games

Over the 558 plant-weeks of the analysis period, 117 were at or above VERIFY and 64 at or above ACT, by the thresholds of the issue week. The forecast flagged 124 weeks, 57 of them at ACT, which gave 95 hits, 29 false alarms, 22 misses, and 412 quiet weeks. At the two Los Angeles County plants the record is 28 hits, 10 false alarms, and 9 misses over 37 such weeks, and at Hyperion 10, 7, and 5 over 15. Hyperion’s record over the period has six episodes at or above VERIFY. The first lasted six weeks, from 6 January 2025 to 10 February 2025, and had the period’s highest weekly median at the plant, 65 million copies per gram, in its first week; the forecast flagged that first week. Single weeks on 29 December 2025, 19 January 2026, and 4 May 2026 were all missed. Two weeks from 9 February 2026 were missed. Four weeks from 2 March 2026 were flagged from the first week. The forecast therefore gives two weeks of lead on the sewershed’s own level when a rise is sustained and none when a single week exceeds the threshold, which at weekly resolution is as likely to be sampling variation as an event. This is a lead over the wastewater series and not over outbreaks, because no clinical or outbreak data have yet been linked to it. The escalation rule, which uses the upper bound, flags 15 of the 15 weeks at Hyperion and 115 of the 117 overall, but with three to four times as many false alarms. An owner would weigh that against the cost of a standing alert (Table A31).

**Table A31.** Sensitivity of the two-week-ahead record to the band rule, over the analysis period: for all plants, the two Los Angeles County plants, and Hyperion, the plant-weeks at or above VERIFY under the rule, and the forecast’s hits, false alarms, and misses.

| Plants | Rule | weeks ≥VERIFY | hits | false alarms | misses |
|---|---|---|---|---|---|
| All plants | percentiles of the preceding 52 weeks (the paper) | 117 | 95 | 29 | 22 |
| All plants | percentiles of the preceding 13 weeks | 150 | 103 | 46 | 47 |
| All plants | percentiles of 2023–2024, held fixed | 86 | 62 | 23 | 24 |
| All plants | preceding year, escalation rule (upper 80% bound raises the band) | 117 | 115 | 97 | 2 |
| Los Angeles County plants | percentiles of the preceding 52 weeks (the paper) | 37 | 28 | 10 | 9 |
| Los Angeles County plants | percentiles of the preceding 13 weeks | 52 | 34 | 13 | 18 |
| Los Angeles County plants | percentiles of 2023–2024, held fixed | 24 | 15 | 8 | 9 |
| Los Angeles County plants | preceding year, escalation rule (upper 80% bound raises the band) | 37 | 36 | 30 | 1 |
| Hyperion Water Reclamation Plant | percentiles of the preceding 52 weeks (the paper) | 15 | 10 | 7 | 5 |
| Hyperion Water Reclamation Plant | percentiles of the preceding 13 weeks | 24 | 13 | 10 | 11 |
| Hyperion Water Reclamation Plant | percentiles of 2023–2024, held fixed | 12 | 6 | 4 | 6 |
| Hyperion Water Reclamation Plant | preceding year, escalation rule (upper 80% bound raises the band) | 15 | 15 | 20 | 0 |

The weeks of the Games fall in the lowest part of the norovirus year. Of the 66 plant-weeks of the World Cup, Olympic, and Paralympic weeks of 2026 at the six plants, none was at or above VERIFY by the thresholds of the issue week and none was flagged. The highest weekly median was 13.0 million copies per gram in the World Cup weeks, 11.2 million in the Olympic weeks, and 8.7 million in the Paralympic weeks, each below its plant’s threshold. Table A32 gives the two Los Angeles County plants week by week from two weeks before the World Cup to a week after the Paralympic weeks. Under the rule based on the preceding quarter, which compares the summer with its own baseline, one plant-week of the Games weeks rose above VERIFY (at Point Loma in the week of 20 July 2026, 9.7 million against a threshold of 9.0 million, which the forecast, at 3.6 million, missed), and the forecast raised no flag under that rule in those weeks. The summer of 2026 therefore tests only how many standing alerts the forecast produces over a season in which there was nothing to flag. The Super Bowl of February 2027 falls in the winter, the season of the six episodes described above, and there the forecasts would first be compared in shadow mode with the county’s syndromic feed.

##### Limitations and next steps

Norovirus in the wastewater of a treatment plant is a signal for the community. It cannot locate a cluster at a venue or in a team hotel, which requires sampling at the building itself, and the lead it gives over clinical reports is days, not weeks. The two-week horizon of the forecast is a horizon for the sewershed’s concentration and should not be taken as two weeks of warning of an outbreak. Whether a flagged rise precedes outbreak reports in the catchment, and by how long, cannot be known until the two are linked, and the relative value of Section A5 is the value of forecasting the sewershed, not of averting outbreaks. For a venue, a sewershed can supply only the background: that transmission is rising in the community from which its staff, food handlers, and spectators come. That information can be used to time an inspection round or a hygiene message. Detecting and locating a cluster require the syndromic feed, the venue’s medical encounters, and the outbreak reports. The sewersheds are large (Hyperion and the Carson plant together serve most of the county’s population), and a venue outbreak of a few hundred cases may not change their concentrations; the county’s other plants do not report the target. The series cover four winters, two of them in the analysis period, and one summer with the tournament. The thresholds are illustrative, and the county would set its own. The two baselines, the preceding year and the preceding quarter, give different records (Table A31), and only a cost–loss ratio can decide between them. The next steps are those that LAC DPH has made possible. The first is the syndromic feed (patient-level, resolution to be confirmed) and the outbreak-level patient data, with which the reconciliation rule could be tested (wastewater, syndromic data, and outbreak reports compared) and the bands set from outcomes. The second is sub-sewershed sampling at the venue clusters before the Games; the airport series of 2023 is the precedent in this dataset, and the wastewater surveillance of the Tokyo 2020 Olympic and Paralympic Village is the precedent at a Games (107). The third is the genotype data, which show whether a rise is due to one strain. The Olympic and Paralympic Villages at UCLA (130) are the setting of 2028 in which athletes are housed and fed together, and therefore the one in which a single introduction of norovirus, or of measles, would most easily become a cluster. The sewer line of the Villages is the first sub-sewershed site to consider.

**Table A32.** The Los Angeles County plants week by week from two weeks before the World Cup to a week after the Paralympic weeks of 2026: the window (WC, Oly, Para), the two-week-ahead forecast with its 80% interval, the realized weekly median, the VERIFY and ACT thresholds of the issue week, the forecast’s and the observed band, and the outcome (millions of gene copies per gram of dry solids).

| Plant | Week of | window | forecast | 80% lo | 80% hi | observed | VERIFY thr. | ACT thr. | band fc | band obs | outcome |
|---|---|---|---|---|---|---|---|---|---|---|---|
| Hyperion | 25 May | – | 8.9 | 4.6 | 17.0 | 7.8 | 11.4 | 15.3 | ROUTINE | ROUTINE | quiet |
| Hyperion | 1 Jun | – | 5.8 | 3.0 | 11.1 | 6.9 | 11.4 | 15.3 | ROUTINE | ROUTINE | quiet |
| Hyperion | 8 Jun | WC | 7.2 | 3.8 | 13.9 | 4.5 | 11.4 | 15.3 | ROUTINE | ROUTINE | quiet |
| Hyperion | 15 Jun | WC | 6.3 | 3.3 | 12.1 | 5.9 | 11.4 | 15.3 | ROUTINE | ROUTINE | quiet |
| Hyperion | 22 Jun | WC | 5.0 | 2.6 | 9.7 | 3.1 | 11.4 | 15.3 | ROUTINE | ROUTINE | quiet |
| Hyperion | 29 Jun | WC | 5.3 | 2.8 | 10.2 | 2.8 | 11.3 | 15.3 | ROUTINE | ROUTINE | quiet |
| Hyperion | 6 Jul | WC | 4.2 | 2.2 | 8.0 | 5.1 | 11.3 | 15.3 | ROUTINE | ROUTINE | quiet |
| Hyperion | 13 Jul | WC, Oly | 3.1 | 1.6 | 6.0 | 1.7 | 11.3 | 15.3 | ROUTINE | ROUTINE | quiet |
| Hyperion | 20 Jul | Oly | 4.4 | 2.3 | 8.3 | 3.1 | 11.3 | 15.3 | ROUTINE | ROUTINE | quiet |
| Hyperion | 27 Jul | Oly | 2.8 | 1.5 | 5.3 | 2.8 | 11.3 | 15.3 | ROUTINE | ROUTINE | quiet |
| Hyperion | 3 Aug | – | 3.0 | 1.6 | 5.6 | 2.9 | 11.3 | 15.3 | ROUTINE | ROUTINE | quiet |
| Hyperion | 10 Aug | Para | 3.0 | 1.6 | 5.7 | 1.4 | 11.3 | 15.3 | ROUTINE | ROUTINE | quiet |
| Hyperion | 17 Aug | Para | 3.1 | 1.7 | 5.9 | 1.9 | 11.3 | 15.3 | ROUTINE | ROUTINE | quiet |
| Hyperion | 24 Aug | Para | 2.1 | 1.1 | 4.0 | 1.9 | 11.3 | 15.3 | ROUTINE | ROUTINE | quiet |
| Hyperion | 31 Aug | – | 2.2 | 1.1 | 4.1 | 3.1 | 11.3 | 15.3 | ROUTINE | ROUTINE | quiet |
| A. K. Warren | 25 May | – | 10.7 | 6.6 | 17.3 | 15.9 | 15.7 | 19.2 | ROUTINE | VERIFY | miss |
| A. K. Warren | 1 Jun | – | 7.2 | 4.5 | 11.7 | 12.5 | 15.7 | 19.2 | ROUTINE | ROUTINE | quiet |
| A. K. Warren | 8 Jun | WC | 11.4 | 7.0 | 18.3 | 7.1 | 15.7 | 19.2 | ROUTINE | ROUTINE | quiet |
| A. K. Warren | 15 Jun | WC | 10.3 | 6.3 | 16.8 | 3.9 | 15.9 | 19.2 | ROUTINE | ROUTINE | quiet |
| A. K. Warren | 22 Jun | WC | 7.4 | 4.6 | 12.0 | 10.3 | 15.9 | 19.2 | ROUTINE | ROUTINE | quiet |
| A. K. Warren | 29 Jun | WC | 4.8 | 2.9 | 7.7 | 5.1 | 15.9 | 19.2 | ROUTINE | ROUTINE | quiet |
| A. K. Warren | 6 Jul | WC | 7.3 | 4.5 | 11.8 | 4.7 | 15.9 | 19.2 | ROUTINE | ROUTINE | quiet |
| A. K. Warren | 13 Jul | WC, Oly | 5.4 | 3.3 | 8.7 | 3.1 | 15.9 | 19.2 | ROUTINE | ROUTINE | quiet |
| A. K. Warren | 20 Jul | Oly | 4.8 | 2.9 | 7.8 | 4.5 | 15.9 | 19.2 | ROUTINE | ROUTINE | quiet |
| A. K. Warren | 27 Jul | Oly | 3.9 | 2.4 | 6.4 | 4.9 | 15.9 | 19.2 | ROUTINE | ROUTINE | quiet |
| A. K. Warren | 3 Aug | – | 4.2 | 2.6 | 6.8 | 6.5 | 15.9 | 19.2 | ROUTINE | ROUTINE | quiet |
| A. K. Warren | 10 Aug | Para | 4.6 | 2.8 | 7.5 | 5.2 | 15.9 | 19.2 | ROUTINE | ROUTINE | quiet |
| A. K. Warren | 17 Aug | Para | 5.4 | 3.3 | 8.8 | 8.7 | 15.9 | 19.2 | ROUTINE | ROUTINE | quiet |
| A. K. Warren | 24 Aug | Para | 5.4 | 3.3 | 8.7 | 2.5 | 15.9 | 19.2 | ROUTINE | ROUTINE | quiet |
| A. K. Warren | 31 Aug | – | 7.3 | 4.5 | 11.9 | 1.4 | 15.9 | 19.2 | ROUTINE | ROUTINE | quiet |

### A9. Severe scenarios: a stress test of the four pipelines

The summer of 2026 was quiet for three of the four threats. The air stayed below the sensitive-groups level on 99.5% of cell-days, no site-day had heat and smoke together, and norovirus was at the low point of its year. The retrospective analysis therefore shows little about how the forecasts behave when conditions are unusual, and this section addresses that question by simulation. A severe episode of each threat, with the shape and size of a documented precedent, is added to the real series. The forecasting scheme is then rerun with the pipeline’s own configuration and the decision forecast it already uses, without retuning, and each forecast uses only the scenario data up to its issue date. The bands of the decision forecast are compared with the bands of the scenario series. The exercise can show how the lead arises: whether a scheme that extrapolates a series flags the onset of an episode before, on, or after the day it begins; how much of the episode it flags once the episode has begun; and how long it continues to flag after the episode has ended. It cannot show any lead that comes from information outside the series, such as a fire report, a Weather Service outlook, or an epidemic reported at an origin before it appears in the case counts. That lead comes from the data layer, and it is the reason why the architecture includes those feeds. The scenarios are not predictions, and their magnitudes are illustrative. Each is defined in the code of its pipeline (06_stress_test.py in HEAT26 and AQI26, 07_stress_test.py in NORO26, 14_stress_test.py in WC26), which writes the tables and every number below. A lead is counted in the time step of the series, from the issue of the first flag to the onset: it is positive when the flag was issued before the onset, zero when it was issued on the day (week, month) of onset, and negative when it was issued after. Hits and misses are the steps of the episode at or above VERIFY that the forecast flagged or did not flag. Standing alerts are the flags issued for steps after the episode, when the series had returned below VERIFY.

#### Heat

Two heat waves are added over the Olympic dates from 20 July at all 14 stations. S1 is a two-day rise to each station’s own 2026 maximum plus 5 °F, held for 7 days (97–115 °F across the stations), with the shape of the September 2022 heat wave. S2 is the maximum plus 10 °F, held for 10 days (102–120 °F), a record heat dome. Table A33 gives the record of the mean of the twenty-four models, two days ahead. July was already at or above VERIFY at the inland stations, so the summer itself confounds the VERIFY lead (the flag was already raised at 7 of the 14 stations), and the test of the scenario is ACT. In S1, at every station that reached ACT and was flagged at all, the first ACT flag was issued on the day on which the heat index first reached 103 °F (a lead of 0). At 1 of the 9 stations with ACT days, a coastal station whose plateau was just above the threshold, the mean forecast never reached ACT. In S2 the median lead to ACT was again 0, with 4 stations flagged late (by up to 5 days) and 2 never flagged. Once an episode had begun, the forecast flagged 123 of 142 station-days at or above VERIFY in S1 and 169 of 189 in S2 (46 of 74 and 89 of 142 ACT station-days). It kept 50 and 53 station-days flagged after the heat wave had ended. The conclusion is that of Section A7. A scheme that extrapolates a station’s own series confirms a heat wave on its first day and does not anticipate it. The decisions that need a week (a schedule change, cooling and hydration stations, workforce rotation) therefore depend on the Weather Service’s gridded forecast and its seven-day HeatRisk outlook, which the data layer would ingest and the venue product would apply at the venue and the hour. The two-day horizon remains that of staffing and messaging, and the forecast serves it by flagging the days after the onset, not the onset.

**Table A33.** Severe heat scenarios: the mean of the twenty-four models two days ahead at the 14 stations, VERIFY at 90 °F and ACT at 103 °F. Lead: from the issue of the first flag to the onset, in days (median and range over stations; a station never flagged is excluded from the lead); flagged: the episode’s station-days at or above the band that the forecast placed at or above it; standing after: flags for days after the episode when the index was back below VERIFY.

| Scenario | Peak | Stations | Station-days ≥VERIFY (flagged) | ≥ACT (flagged at ACT) | Lead to VERIFY, median [range] | Lead to ACT, median [range] | Standing after |
|---|---|---|---|---|---|---|---|
| S1, heat wave | 2026 max. +5 °F, 7 days | 14 | 142 (123) | 74 (46) | +0.5 [-1, +2] | 0 [0, 0] | 50 |
| S2, record heat dome | 2026 max. +10 °F, 10 days | 14 | 189 (169) | 142 (89) | +0.5 [-1, +2] | 0 [-5, 0] | 53 |

#### Smoke

Two smoke episodes are added over the Paralympic dates from 17 August at all 44 LA site cells. S1 is a two-day rise to a daily AQI of 175 (Unhealthy), held for 6 days, with a three-day fall, like the week of the September 2020 fires across the air basin. S2 is an AQI of 250 (Very Unhealthy), held for 8 days. Table A34 gives the record of the mean of the twenty-four models, two days ahead. The first VERIFY flag came a day after the first exceedance at 43 of the 44 cells in S1 and on the day of the first exceedance at 42 in S2, and never before it, because a forecast that extrapolates the grid can anticipate neither a fire that begins within its lead time nor its size. The two scenarios differ at ACT. In S1 the mean forecast never placed a day of the plateau at AQI 175 in ACT (0 of 308 cell-days). It reached that band at 15 cells only as the episode ended, for days on which the air had already cleared, and at the other 29 it never reached it. In S2 the first ACT flag was issued on the day on which ACT was first reached at all but 4 cells, and 347 of 444 ACT cell-days were flagged at ACT. At or above VERIFY, the forecast flagged 266 of 397 cell-days in S1 and 437 of 527 in S2, with 86 and 49 standing cell-days after the air had cleared. For smoke, the lead comes from the fire report, the air district’s advisory, and the satellite smoke product, and it was three days in June 2026 (Section A7). Once an episode has begun, the two-day forecast adds the flags for the days that follow, which support masks, indoor refuge, and the message to sensitive groups. The schedule decision at an outdoor venue must rest on the advisory and not on the series.

**Table A34.** Severe smoke scenarios: the mean of the twenty-four models two days ahead at the 44 LA site cells, VERIFY at AQI 101 and ACT at 151. Columns as in Table A33, in cell-days.

| Scenario | Peak | Cells | Cell-days ≥VERIFY (flagged) | ≥ACT (flagged at ACT) | Lead to VERIFY, median [range] | Lead to ACT, median [range] | Standing after |
|---|---|---|---|---|---|---|---|
| S1, regional wildfire smoke | AQI 175, 6 days | 44 | 397 (266) | 308 (0) | -1 [-1, 0] | -6 [-6, -5] | 86 |
| S2, extreme smoke episode | AQI 250, 8 days | 44 | 527 (437) | 444 (347) | 0 [-1, 0] | 0 [-1, 0] | 49 |

#### Norovirus

From the week of 13 July 2026, the first Olympic week, a surge is added to every plant’s series. S1 is a 6-week geometric rise from the plant’s own level to its record weekly median, held for 3 weeks, followed by a 6-week fall; it is the winter peak arriving in July. S2 has the same shape and reaches twice the record. The bands follow the pipeline’s own rule, applied to the scenario series at each issue: the 75th and 90th percentiles of the plant’s preceding 52 weeks. The thresholds therefore rise as the surge enters the baseline. Table A35 gives the record of the softmax mixture two weeks ahead. In S1 the first VERIFY flag was issued in the week of the crossing at 2 plants and a week after it at 4 (4 and 2 in S2), and never before it. The forecast two weeks ahead reached the threshold only once the observed series had done so, because the mixture that the pipeline uses, which was selected for its error over a year of ordinary weeks, extrapolates a rise with damped trends and gives weight to persistence. The forecast then flagged 38 of 54 plant-weeks at or above VERIFY in S1 and 44 of 58 in S2 (28 of 44 and 35 of 50 ACT plant-weeks), with 8 and 10 standing plant-weeks after the fall. The two-week horizon is the lead time of inspections, hygiene messaging, and staffing, and in a surge the forecast serves it through the flagged weeks after the first. The lead over the first clinical reports is that of the wastewater itself, days and not weeks (Section A8). The earlier warning of a venue outbreak comes from the venue’s own syndromic and outbreak reporting, with which the reconciliation rule compares the rise.

#### Measles

The monthly case series of the three origins that account for most of the 2026 index, Guatemala, Mexico, and the United States, are replaced. S1 is twice the 2026 epidemics from January 2026. S2 applies the same enlarged epidemics 3 months later, so that the Guatemalan and Mexican peaks fall in the Olympic month, with January to March held at the level of December 2025. The scheme is rerun on every country series, and the forecast and realized indices of 2026, for all origins and for US origins (“domestic” in the table), are rebuilt with the index code of Section A6 (the median of the twenty-four models, one month ahead, with the 2026 flows and the subnational allocation of the actual record). Table A36 gives the months in which the thresholds were crossed, with the actual record of 2026 as the reference row. In every case the first ACT flag was issued at the end of the month in which the realized index first reached ACT, so the brief at the start of that month still had the previous band. In S1 the realized all-origins index was 11.5 in January, while the forecast issued for that month, on December’s data, was 1.7. In S2 the index rose to 14.3 in April when the enlarged epidemics arrived, while the forecast issued for that month was 3.6, in VERIFY. Once in ACT, the forecast remained there for the realized ACT months (5 forecast months against 5 realized in S1, 4 against 4 in S2), and it was too high as the epidemics declined (forecast peaks of 14.0 and 14.1 against realized peaks of 13.1 and 14.3), as it was in 2026. This is the lag at turning points described in the main text, in a severe case. A surge that begins within the horizon is confirmed by the next issue and not anticipated. The months of lead that the 2026 index had over the June notices came from the counts reported at the origins, not from forecasting them. A lead over a surge has to come from the sources that the first quantity of the index can use: the origin’s own reporting and event-based surveillance, wastewater at the origin where it exists, and the subnational allocation. The decisions that it serves at one to three days, namely readiness for exposure notices, prophylaxis, and outreach (Fig. 2 of the main text), are the ones that an ACT brief at the start of the month can prepare.

**Table A35.** Severe norovirus scenarios: the softmax mixture two weeks ahead at the six plants, with the VERIFY and ACT thresholds of each issue week (the 75th and 90th percentiles of the preceding 52 weeks of the scenario series). Columns as in Table A33, in plant-weeks and weeks of lead.

| Scenario | Peak | Plants | Plant-weeks ≥VERIFY (flagged) | ≥ACT (flagged at ACT) | Lead to VERIFY, median [range] | Lead to ACT, median [range] | Standing after |
|---|---|---|---|---|---|---|---|
| S1, the winter peak in July | 1× the plant's record, 6-week rise | 6 | 54 (38) | 44 (28) | -1 [-1, 0] | -1 [-1, 0] | 8 |
| S2, twice the record | 2× the plant's record, 6-week rise | 6 | 58 (44) | 50 (35) | 0 [-1, 0] | -0.5 [-1, 0] | 10 |

**Table A36.**
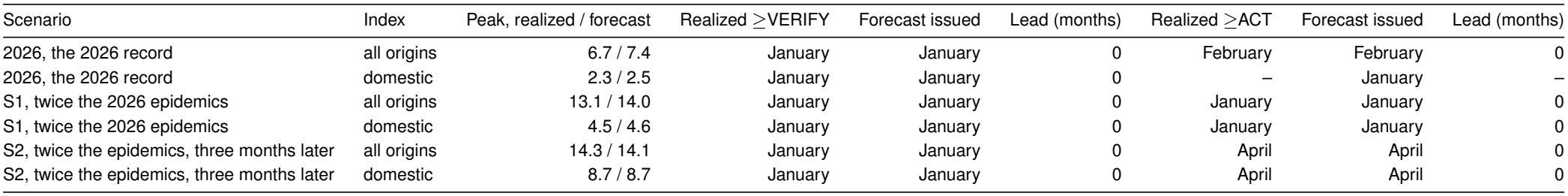
Severe importation scenarios: the all-origins and domestic indices of 2026 (expected infectious arrivals in the next 30 days), the median of the twenty-four models one month ahead, with VERIFY at 2 and ACT at 6 for all origins and 1.0 and 2.5 for the domestic index. Realized: the first month in which the realized scenario index reached the band; forecast issued: the month at whose end the first forecast at or above the band was issued (for the following month); lead: realized month minus issue month.

#### What the scenarios show about decisions

The pattern is the same in the four pipelines. A scheme that extrapolates a series does not anticipate the onset of a severe episode. It confirms the episode at the first step in which it appears (a day, a week, a month) and then flags it until it ends, and for some time afterwards. That serves the sustained decisions: staffing, cooling and hydration, hygiene messaging and inspections, the advisory for sensitive groups, and the prophylaxis and outreach of a month in ACT. In a severe episode these are most of the work. The decisions that depend on the onset itself (a schedule change for an outdoor event, a venue closure, preparation for an exposure response) need a lead that only the data layer can provide: the Weather Service’s seven-day outlook for heat, the fire report and the satellite smoke product for smoke, the origin’s own reporting for measles, and the venue’s syndromic and outbreak reporting for norovirus. The architecture divides the work in this way between its model families and its data inputs, and the shadow run of Section A5 would measure the result once the feeds are in place.

### A10. Use of generative AI

This section describes how generative AI was used in the research and expands the statement in *Materials and Methods*.

#### Tool

Claude (Anthropic), in the versions Claude Fable 5.1 and Claude Fable 5.2, from 13 August 2026 to 6 December 2026.

#### How the work proceeded

The work was a long exchange in which each round began and ended with the authors. The authors provided the PHIA framework and the paper that set it out, in-depth notes, the outline of this article, and the data that are not public downloads, among them the HSOC wastewater compilation and the AirNow grids and venue extraction prepared by C. Sinai. In each round the model was given the current state of the work and an instruction, and it returned code, results, or draft text; the authors read what it returned, corrected it or sent it back, and decided what stood. The comments of the HSOC’s practitioners and of the coauthors entered the work in the same way.

#### What the model did

It wrote the code of the four pipelines (the assembly of the data, the forecasting scheme, the bands and their scoring, the stress tests, the figures, and the tables) and ran it. It wrote the scripts that download the public inputs, and it assembled the small curated tables (event days, venue settings, advisories, and state case counts) from the sources cited in each row. It drafted the text of the article and of this appendix from the authors’ framework paper, notes, outline, and instructions, and revised it on their comments. It drew the two diagrams of the main text at the authors’ direction, edited the diagram of Section A1, and wrote the plotting code of the figures that show data. It searched for sources, checked each reference against its registry record or source page, and checked the cited statements of the main text against the text of their sources.

#### What it did not do

No generative model is part of the forecasting scheme or of any analysis reported here: the twenty-four models are the statistical and machine-learning models of Section A6. No measurement was generated by a model: the observations are those of the sources named in Sections A6 to A8, and the curated tables were transcribed from the sources cited in each row. The figures that show data are drawn by code from the data files, and the repository’s command regenerates them; no image-generating model was used.

#### Checks

Code and text produced in this way can be wrong and still read well, so the work was organized to expose errors. Every number that the analyses produce reaches the article as a macro written by the code, with the exceptions noted in Sections A6 and A8. The pipelines rebuild from the code and the raw inputs alone, and a rebuild in a clean copy reproduced every generated file. Each forecast uses only observations up to its issue date and is scored against what was later observed. The authors reviewed the output of each round and are accountable for the content of the article; the model is not an author.

